# Integrating functional annotations with cross-ancestry effect sharing for polygenic prediction

**DOI:** 10.64898/2026.12.02.26369398

**Authors:** Greycen Ren, Christina Ren, Irura Nyiha, John Yang

## Abstract

Multi-ancestry polygenic prediction methods can share information during effect estimation or by combining ancestry-specific scores. We asked whether annotation-informed joint estimation improves prediction beyond combining independently fitted scores. We developed mv-SBayesRC, a multivariate extension of SBayesRC that combines functional annotation-informed mixture membership with correlated ancestry-specific effects and separate linkage-disequilibrium likelihoods. We evaluated 21 traits among participants of inferred European (EUR), African (AFR), and Admixed American (AMR) ancestry in the All of Us Research Program using data partitions that kept relatives together. Controlled comparisons for height and type 2 diabetes showed gains from joint estimation in ancestry-matched prediction. After combining ancestry-specific scores, joint height ensembles retained improvements in incremental explained variance of 0.0050 in EUR, 0.0159 in AFR, and 0.0123 in AMR. The type 2 diabetes ensemble difference had a paired interval above zero only in EUR. Functional annotations improved height prediction under both independent and joint estimation. Across an additional 19 endpoints, including ten quantitative and nine disease traits, joint ensembles exceeded SBayesRC-multi, the ensemble of independently fitted scores, in 25 of 30 quantitative and six of 27 disease comparisons with nominal 95% paired intervals above zero; none lay below zero. Joint ensemble point estimates also exceeded the available regression combinations from PRS-CSx, JointPRS, the MUSSEL pipeline, and SDPRX in all 30 quantitative comparisons. In within-family analyses, quantitative-trait scores retained predictive information, while cross-method comparisons for height and type 2 diabetes showed mixed rankings. Annotation-informed joint estimation can improve prediction beyond score combination, most clearly in quantitative traits.

## 1 Introduction

Polygenic scores (PGSs) aggregate genetic effects across the genome to predict complex traits and disease susceptibility, supporting applications in risk stratification, preventive medicine, and genetic architecture research [Visscher et al., 2017, Abul-Husn and Kenny, 2019, Uffelmann et al., 2021, Wand et al., 2021]. Their accuracy varies across populations and is generally lower among individuals of non-European ancestry, who are underrepresented in score development [Martin et al., 2019, Duncan et al., 2019, Wang et al., 2020, Kachuri et al., 2024]. Even when underlying genetic effects are substantially shared, differences in linkage disequilibrium (LD), allele frequencies, and discovery sample size can produce disparities in prediction [Wang et al., 2020, Hou et al., 2023]. Accuracy also varies within broad ancestry groups and along the ancestry continuum [Mostafavi et al., 2020, Ding et al., 2023].

These performance differences make multi-ancestry benchmarking critical for evaluating predictive methods. Comparisons should specify the represented populations, discovery power, LD references, variant coverage, and access to target-population data for tuning or score combination [Gunn et al., 2025, Chen et al., 2026]. Comparisons under matched inputs can identify the contribution of a modeling choice, while benchmarks of available predictor configurations show how methods perform with their respective resources. Both are needed to interpret gains across traits and ancestries.

Multi-ancestry discovery information can improve prediction at two stages. Joint estimation shares information while estimating variant effects; downstream score combination integrates ancestry-specific predictors using a calibration sample. PRS-CSx couples effect estimates through shared continuous-shrinkage parameters while retaining separate ancestry-specific LD likelihoods [Ge et al., 2019, Ruan et al., 2022]. SDPRX, MUSSEL, and JointPRS make different assumptions about effect sharing and cross-population covariance [Zhou et al., 2023, Jin et al., 2024, Xu et al., 2025]. MIXPRS uses GWAS fission to estimate combination weights from summary statistics [Xu et al., 2026]. Because the gains from joint estimation and score combination may overlap, a joint model must be compared with independently fitted predictors that can also be combined.

Functional annotations provide an additional source of information about variant effects. SBayesRC uses annotations to inform a mixture prior, while the SBayesRC-multi strategy fits ancestry-specific models independently and combines their scores through calibration [Zheng et al., 2024]. LDpred-funct and PolyPred also incorporate functional information [Márquez-Luna et al., 2021, Weissbrod et al., 2022], X-Wing uses annotations of local cross-population genetic correlation [Miao et al., 2023], and MIXPRS+ includes annotation-informed SBayesRC scores among its components [Xu et al., 2026]. These approaches motivate a specific question: does sharing information during annotation-informed effect estimation improve prediction beyond combining independently fitted scores?Annotation-informed multivariate

Here, we introduce mv-SBayesRC, which combines shared annotation-dependent mixture membership with correlated ancestry-specific effects and separate LD likelihoods. We evaluated the method in the All of Us (AoU) Research Program [All of Us Research Program Investigators, 2019, The All of Us Research Program Genomics Investigators, 2024] among participants assigned to broad European (EUR), African (AFR), and Admixed American (AMR) ancestry groups. We used the partitioning method of Ren et al. [2026] to keep relatives together within the fitting, calibration, and evaluation partitions. Controlled analyses of height and type 2 diabetes (T2D) examined joint estimation, effect covariance, and score combination. Height analyses additionally examined functional annotations, mixture membership, and discovery-ancestry composition. We further compared mv-SBayesRC with other predictor configurations across an extended benchmark of 19 additional endpoints, including ten quantitative traits and nine disease endpoints. Exploratory analyses related prediction differences to discovery sample size, LD-clumped lead-variant counts, and EUR estimates of SNP heritability (*h*^2^_SNP_). Within-family analyses tested prediction of phenotypic differences among siblings.

## 2 Results

### 2.1 Model and analysis overview

mv-SBayesRC extends the SBayesRC mixture prior to a vector of ancestry-specific SNP effects. An annotation-dependent mixture indicator is shared across ancestries, while a covariance matrix allows effect magnitudes and directions to differ. Separate ancestry-specific LD likelihoods link these effects to the association statistics. Independent SBayesRC controls fit each ancestry separately using the same implementation. A diagonal-covariance joint model retains shared mixture membership while removing cross-ancestry effect covariance.

We evaluated the model’s design features in controlled comparisons for height and T2D, followed by a benchmark against other predictors across 19 additional endpoints. Population prediction was measured within ancestry by incremental explained variance, Δ*R*^2^, over a covariate-only model. An ancestry-matched score uses the estimated effects for the target ancestry; in the joint model, these effects are informed by all three discovery ancestries. An ensemble combines the three ancestry-specific scores using weights estimated in the target-ancestry calibration sample. Following Zheng et al. [2024], we refer to the ensemble of independent fits as SBayesRC-multi. The ensemble comparison tests whether gains from joint estimation persist after independent predictors are combined.

Original-sample estimates are calculated on the held-out evaluation sample before bootstrap resampling. We distinguish these estimates from mean paired bootstrap differences. Paired population-prediction intervals are nominal 95% evaluation-family bootstrap intervals conditional on the fitted SNP effects and calibration weights (Methods).

### 2.2 Joint estimation and score combination provide overlapping gains

Joint estimation increased original-sample Δ*R*^2^ for ancestry-matched height prediction by 0.0148 (95% paired interval, 0.0133 to 0.0163) in EUR, 0.0547 (0.0499 to 0.0598) in AFR, and 0.0859 (0.0801 to 0.0913) in AMR. Corresponding gains for T2D were 0.0025, 0.0027, and 0.0095, respectively. All six paired intervals excluded zero (Figure 1; Supplementary Table S14).

**Figure 1:**
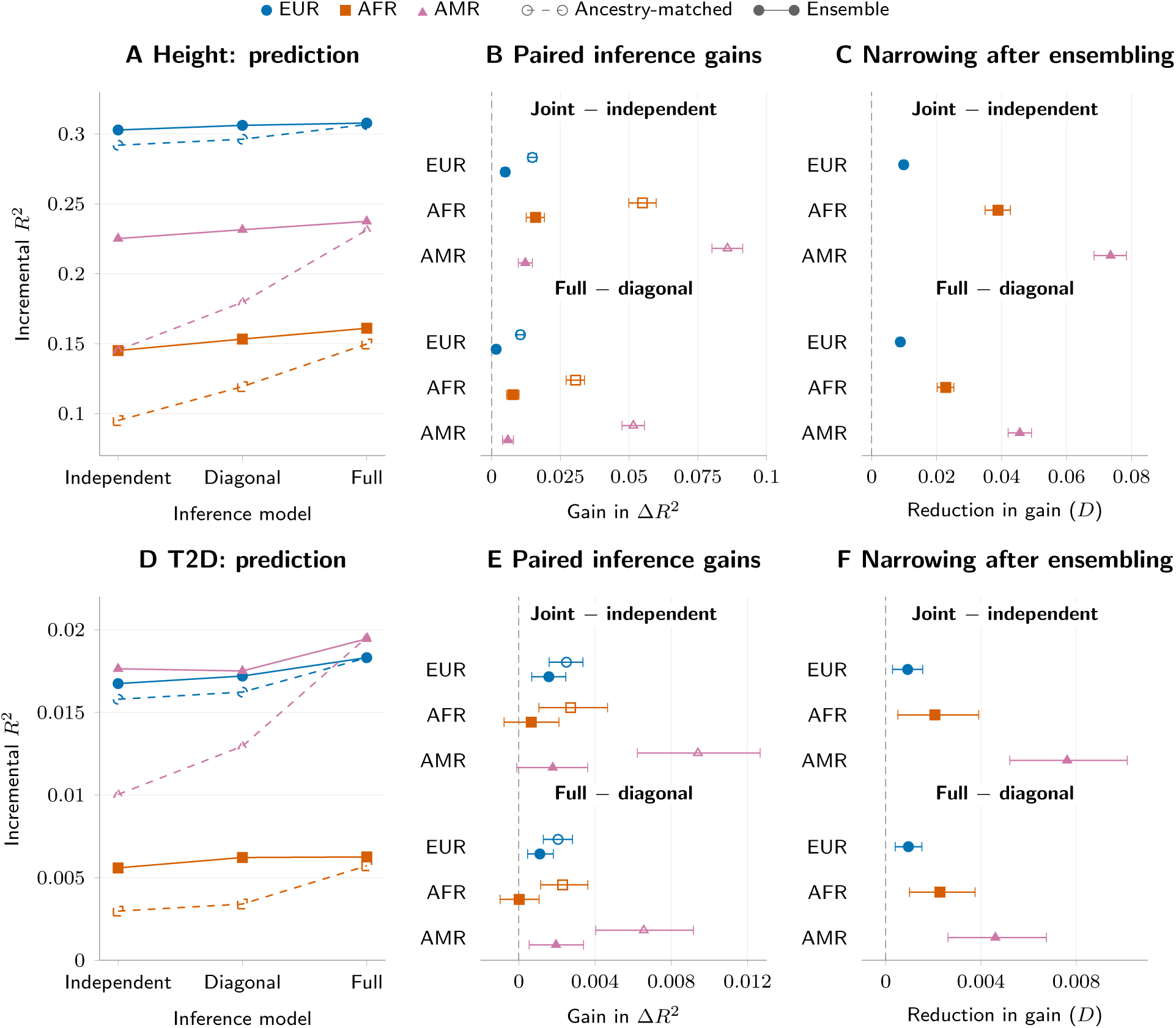
Joint estimation and score combination in height and T2D prediction. Height (A–C) and T2D (D–F) use separate scales. **A,D.** Original-sample incremental explained variance, Δ*R*^2^, for independent fits and joint fits with diagonal or full effect covariance; all models use functional annotations. Colors and marker shapes identify ancestry; open/dashed and filled/solid markers identify ancestry-matched scores and calibration-trained ensembles, respectively. **B,E.** Paired joint-minus-independent and full-minus-diagonal differences for each ancestry and scoring mode. **C,F.** Narrowing, *D*, is the ancestry-matched method difference minus the ensemble method difference, calculated within each bootstrap replicate. A positive value indicates a smaller advantage of the full joint model after score combination. Paired-contrast points are bootstrap means; bars are nominal 95% percentile intervals from 2,000 common evaluation-family resamples, conditional on fitted SNP effects and score-combination weights.

Score combination reduced the joint-versus-independent differences. Original-sample height ensemble differences were 0.0050 (0.0036 to 0.0062) in EUR, 0.0159 (0.0126 to 0.0192) in AFR, and 0.0123 (0.0097 to 0.0148) in AMR. T2D ensemble differences were 0.0016 (0.0007 to 0.0025), 0.0007 (−0.0008 to 0.0021), and 0.0018 (−0.0001 to 0.0036), respectively; only the EUR interval excluded zero.

Paired analyses showed that the joint-versus-independent difference narrowed from ancestry-matched scores to ensembles for both traits in all three ancestries. For AMR height, the difference decreased from 0.0859 to 0.0123, with mean paired narrowing of 0.0736 (0.0684 to 0.0784).

Full covariance also improved ancestry-matched prediction over the diagonal-covariance joint model for both traits in every ancestry, with all six intervals above zero. Because both models retained shared mixture membership, this comparison isolates the additional contribution of effect covariance. After score combination, covariance-associated gains remained supported for height in all three groups and for T2D in EUR and AMR. In AFR T2D, the original-sample ancestry-matched gain of 0.00232 narrowed to an ensemble difference of 0.00003 (−0.0010 to 0.0011); mean paired narrowing was 0.0023 (0.0010 to 0.0038). Absolute estimates and paired contrasts are provided in Supplementary Tables S12, S13, and S14.

### 2.3 Functional annotations improve height prediction under both inference strategies

Functional annotations improved height prediction under both independent and joint estimation (Figure 2). Among joint ensembles, original-sample Δ*R*^2^ gains from annotation use were 0.0077 (0.0067 to 0.0087) in EUR, 0.0074 (0.0056 to 0.0093) in AFR, and 0.0055 (0.0038 to 0.0070) in AMR. The corresponding gains from independent fits were 0.0086, 0.0089, and 0.0065, respectively. All twelve annotation contrasts had intervals above zero across inference procedures, scoring modes, and ancestries (Supplementary Table S14). Additional height analyses of mixture membership and discovery-ancestry composition are reported in Supplementary Results, Section B.1.

**Figure 2:**
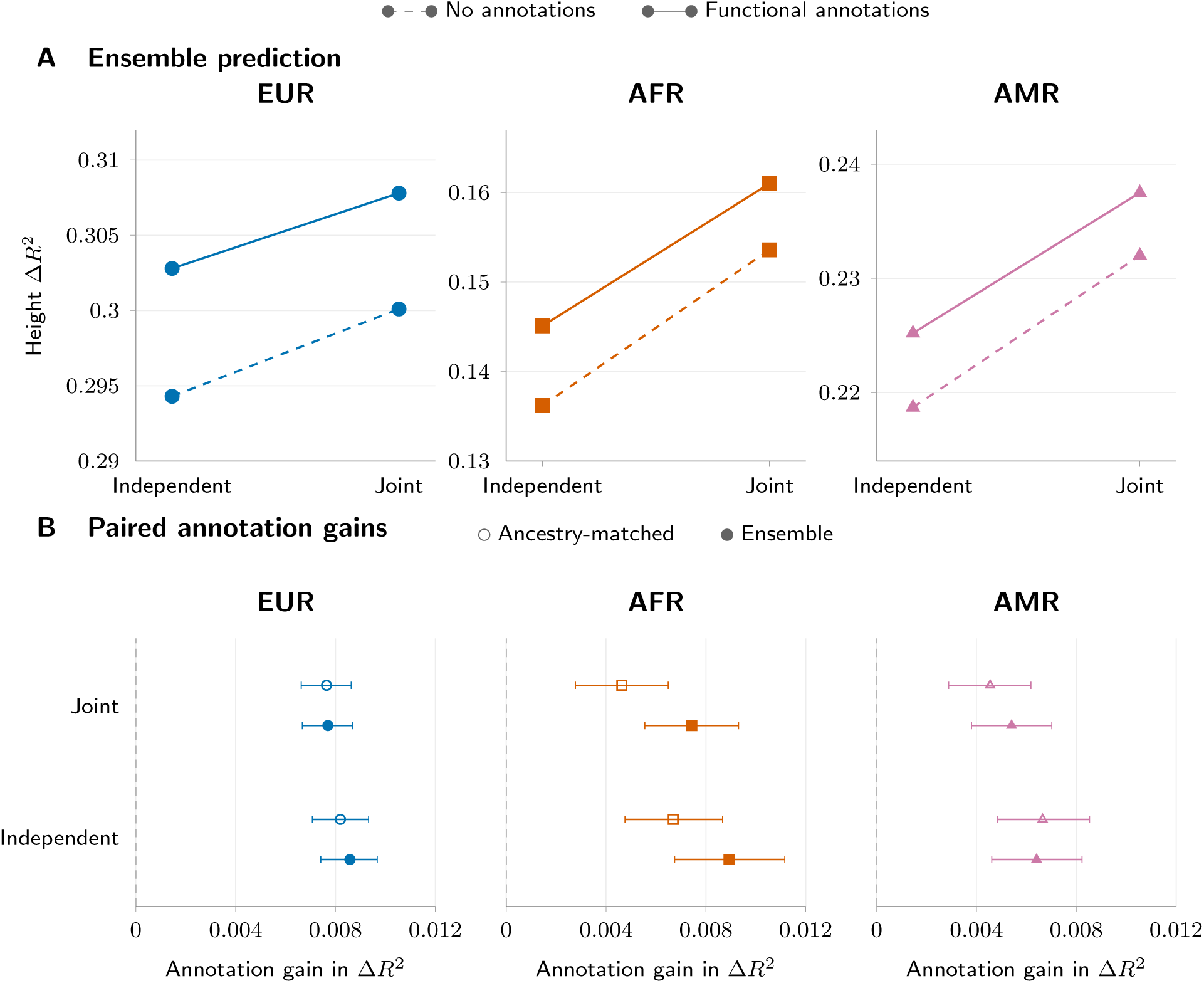
Functional annotations improve height prediction under independent and joint inference. **A.** Original-sample incremental explained variance, Δ*R*^2^, for calibration-trained ensembles, under independent or joint SNP-effect estimation with annotations disabled (dashed lines) or enabled (solid lines). Filled markers denote ensembles. Panel A uses magnified, ancestry-specific vertical scales; lines connect independent and joint fits at the same annotation setting. **B.** Paired annotation-on-minus-off contrasts for both inference procedures, using ancestry-matched scores (open markers) and ensembles (filled markers). Points are bootstrap means, and bars are nominal 95% percentile intervals from 2,000 common evaluation-family resamples, conditional on fitted SNP effects and score-combination weights. All twelve intervals lie above zero. Joint-versus-independent comparisons appear in Figure 1, and component estimates and paired intervals are reported in Supplementary Table S14.

### 2.4 Joint estimation improves quantitative prediction across the benchmark

We retained the same variant panel, annotation source, and calibration procedure for joint and independent fits across the 19 benchmark endpoints. Ancestry-matched point estimates favored joint estimation for all 57 trait–ancestry pairs. For the ten quantitative traits, nominal paired Δ*R*^2^ intervals were above zero in 29 of 30 comparisons (nine in EUR, ten in AFR, and ten in AMR). The interval for EUR white blood cell count included zero (−0.0004 to 0.0070). Ancestry-matched disease contrasts had observed-scale Δ*R*^2^ intervals above zero in 15 of 27 comparisons (Supplementary Table S23); the other twelve included zero. Ensemble comparisons are reported in Figure 3.

**Figure 3:**
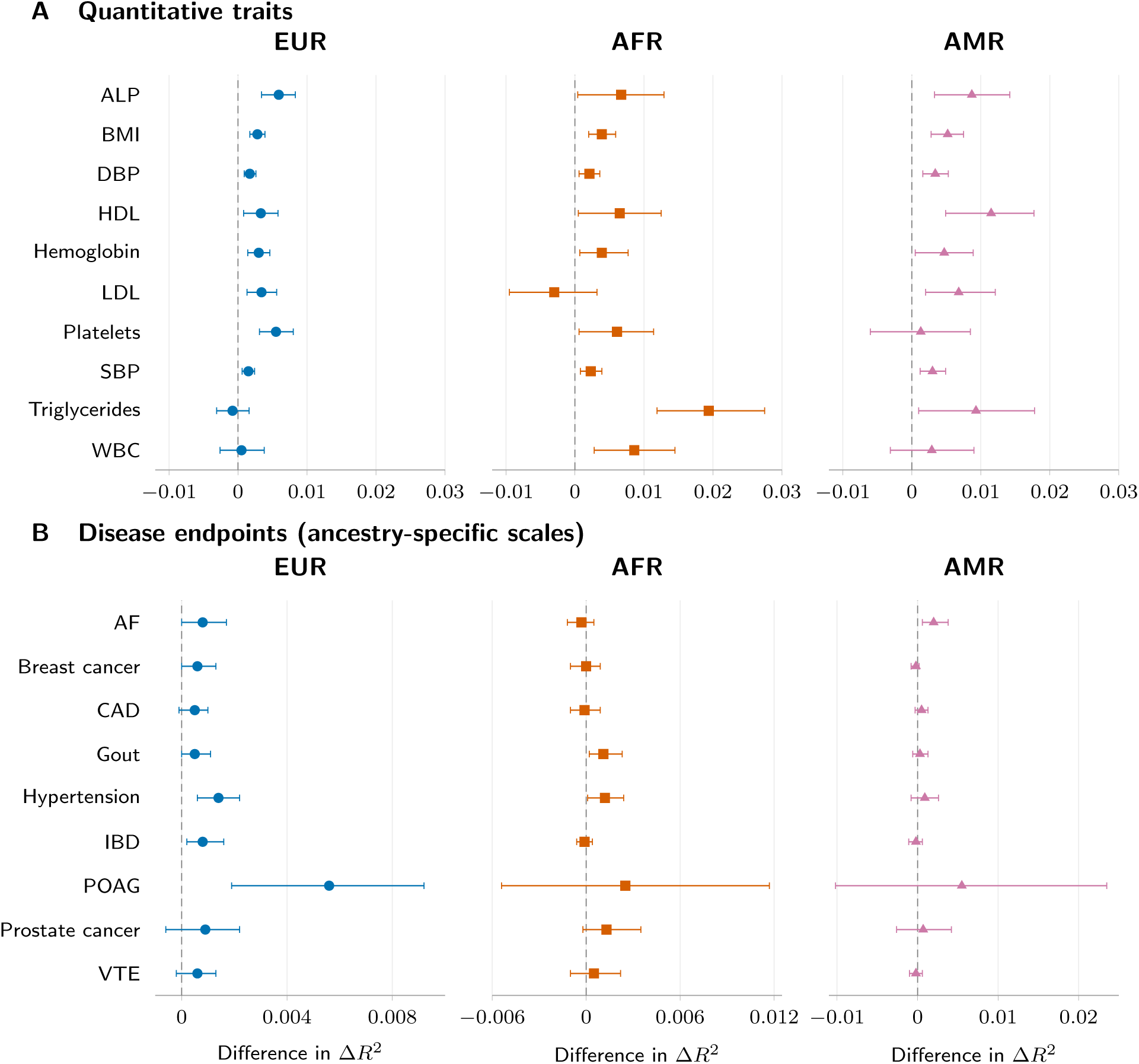
Joint and independent ensembles across the 19-endpoint benchmark. **A,** Ten quantitative traits. **B,** Nine disease endpoints. Points show bootstrap-mean differences in incremental explained variance, Δ*R*^2^, between the mv-SBayesRC ensemble and SBayesRC-multi. SBayesRC-multi combines three independently fitted ancestry-specific SBayesRC scores using the same calibration procedure as the joint ensemble. Positive differences favor mv-SBayesRC. Bars are nominal 95% percentile intervals from 2,000 common evaluation-family resamples, conditional on fitted SNP effects and score-combination weights. Quantitative panels share a horizontal scale; disease-panel scales differ by ancestry. Numerical results appear in Supplementary Table S11. AF, atrial fibrillation; ALP, alkaline phosphatase; BMI, body mass index; CAD, coronary artery disease; DBP/SBP, diastolic/systolic blood pressure; IBD, inflammatory bowel disease; HDL/LDL, high-/low-density lipoprotein cholesterol; POAG, primary open-angle glaucoma; VTE, venous thromboembolism; WBC, white blood cell count.

Joint ensembles had paired intervals above zero in 25 of 30 quantitative comparisons (eight in EUR, nine in AFR, and eight in AMR). The largest mean paired gains were for AFR triglycerides, at 0.0194 (0.0119 to 0.0275), and AMR HDL cholesterol, at 0.0115 (0.0049 to 0.0177). Original-sample point estimates favored the joint ensemble in 28 of 30 comparisons. The exceptions were EUR triglycerides and AFR LDL cholesterol, whose mean paired differences were −0.0008 (−0.0031 to 0.0016) and −0.0030 (−0.0095 to 0.0032), respectively, with both intervals including zero.

Disease ensemble comparisons provided less consistent evidence of gains. Six of 27 intervals lay above zero (hypertension, inflammatory bowel disease, and primary open-angle glaucoma in EUR; gout and hypertension in AFR; and atrial fibrillation in AMR). The other 21 included zero. Across both endpoint classes, 31 of 57 ensemble comparisons had intervals above zero, and none lay below zero (Supplementary Table S11).

Within mv-SBayesRC, ensemble point estimates were lower than those of the ancestry-matched score in 23 of 27 disease comparisons and 11 of 30 quantitative comparisons (Supplementary Figure S2). These comparisons distinguish the contribution of score combination from that of joint effect estimation.

### 2.5 Benchmark rankings depend on the predictor configuration

We then compared mv-SBayesRC with external predictors across the same 19 endpoints. We distinguish each method’s native target predictor, including any combination performed within that method, from additional regression combinations fitted in our calibration sample and predictors with fixed combination weights. These configurations are identified in Supplementary Table S1, with LD resources and settings in Supplementary Table S22. Figure 4 presents paired comparisons for selected configurations.

**Figure 4:**
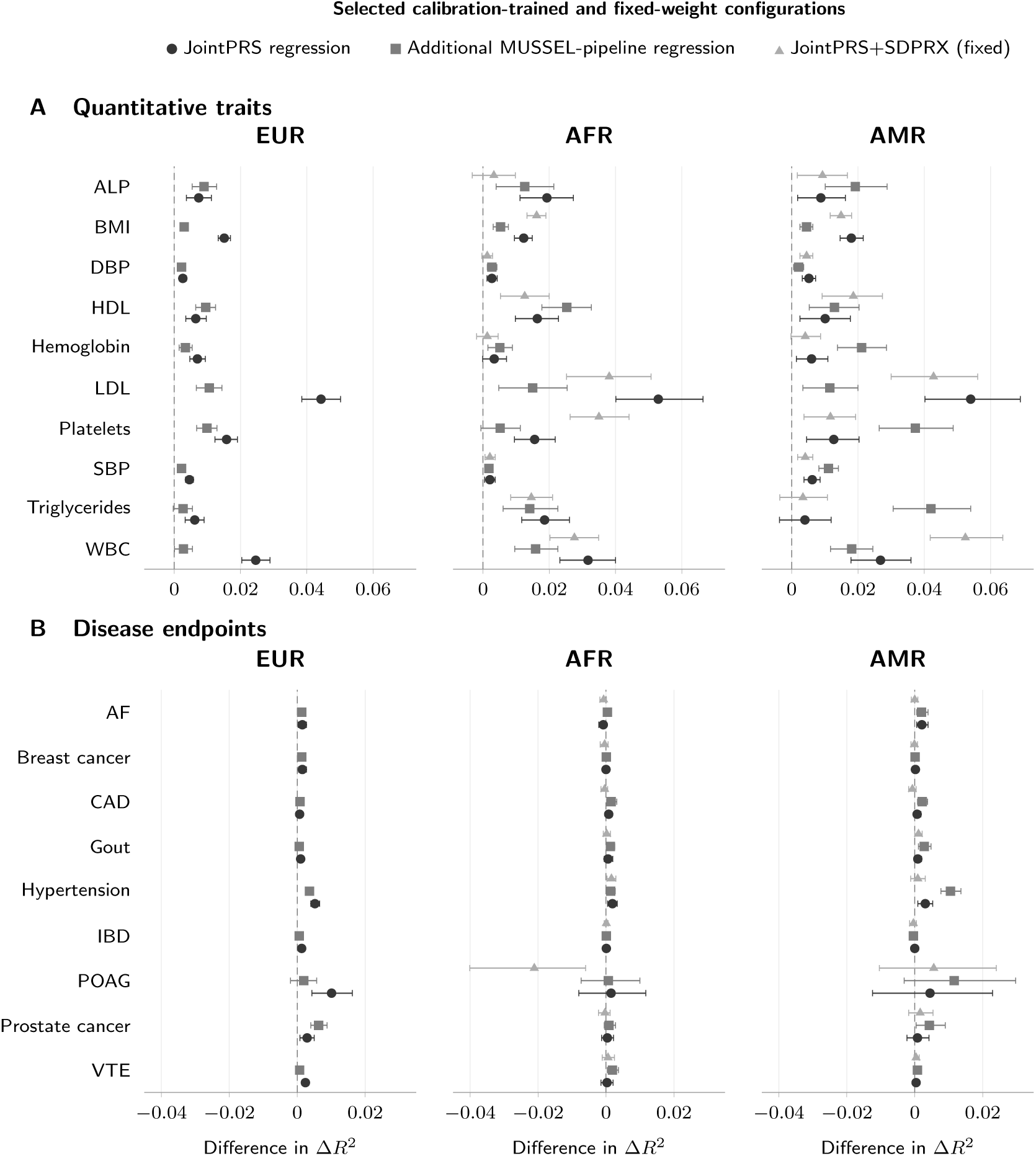
Selected calibration-trained and fixed-weight configurations across the 19-endpoint benchmark. **A.** Ten quantitative traits. **B.** Nine disease endpoints. Points show bootstrap-mean differences in incremental explained variance, Δ*R*^2^, between the mv-SBayesRC ensemble and each comparator; positive differences favor mv-SBayesRC. Bars are nominal 95% percentile intervals from 2,000 common evaluation-family resamples, conditional on fitted predictors and calibration weights. Circles, squares, and triangles denote the JointPRS regression combination, an additional regression of available MUSSEL and LDpred2 scores, and the fixed-weight JointPRS+SDPRX predictor, respectively. The additional MUSSEL-pipeline regression uses ordinary least squares for quantitative traits and logistic regression for disease endpoints. Native MUSSEL target outputs appear with the other configurations in the supplementary galleries. Fixed-weight JointPRS+SDPRX was available in AFR and AMR. Horizontal scales differ between A and B. AF: atrial fibrillation; ALP: alkaline phosphatase; BMI: body mass index; CAD: coronary artery disease; DBP/SBP: diastolic/systolic blood pressure; IBD: inflammatory bowel disease; POAG: primary open-angle glaucoma; VTE: venous thromboembolism; WBC: white blood cell count.

Across the ten quantitative traits, mv-SBayesRC joint ensembles had the highest original-sample point estimate in all 30 trait–ancestry cells among the available regression combinations of PRS-CSx, JointPRS, MUSSEL-pipeline, and SDPRX scores. For LDL cholesterol, ensemble Δ*R*^2^ was 0.0661 in EUR, 0.0731 in AFR, and 0.0689 in AMR, compared with 0.0555, 0.0579, and 0.0574 for the additional MUSSEL-pipeline regression. Mean paired differences were 0.0106 (95% interval, 0.0067 to 0.0144), 0.0150 (0.0048 to 0.0254), and 0.0115 (0.0034 to 0.0200), respectively. The native AFR MUSSEL predictor achieved 0.0801, exceeding both the ancestry-matched mv-SBayesRC score (0.0780) and its ensemble (0.0731).

Disease rankings were more variable (Figure 4). Relative to the JointPRS regression combination, mean paired hypertension gains were positive in EUR (0.0052; 0.0040 to 0.0066), AFR (0.0019; 0.0005 to 0.0033), and AMR (0.0031; 0.0009 to 0.0053), whereas coronary artery disease intervals included zero in all three groups. For AFR primary open-angle glaucoma, the fixed-weight JointPRS+SDPRX predictor achieved Δ*R*^2^ = 0.0290, compared with 0.0075 for the mv-SBayesRC ensemble, with a mean paired difference of −0.0211 (−0.0401 to −0.0060). Complete marginal and paired results are provided in the supplementary tables.

### 2.6 Discovery characteristics and prediction gains

To explore variation across traits, we related absolute prediction differences between mv-SBayesRC and its comparators to discovery sample size, LD-clumped lead-variant counts, and EUR observed-scale SNP heritability. For quantitative ancestry-matched gains over independent fitting, sample-size correlations differed by ancestry: Spearman *ρ* = 0.42 in EUR, −0.30 in AFR, and −0.54 in AMR. Pooling all 30 trait–ancestry cells gave a negative correlation (*ρ* = −0.68; nominal 95% trait-bootstrap interval, −0.88 to −0.49). The clump-count association also depended on this grouping: the pooled correlation was −0.41, whereas correlations within EUR, AFR, and AMR were 0.64, 0.11, and 0.61, respectively. For quantitative ensemble gains, sample-size correlations were negative across all seven comparator configurations, with five nominal intervals below zero.

For ancestry-matched disease prediction, the pooled correlation with effective sample size was near zero (*ρ* = −0.02); ensemble patterns varied across predictor configurations. Heritability associations were limited to ten quantitative and nine disease endpoints in EUR; quantitative intervals included zero, and the binary association depended on the prediction scale. Supplementary Figure S3, Tables S24 and S25, and Supplementary Results, Section B.3, report the full associations and sensitivities.

### 2.7 Within-family prediction and method comparisons

Within-family evaluation reduces confounding from shared ancestry and family-level factors [Selzam et al., 2019, Howe et al., 2022, Young et al., 2022]. We examined whether the quantitative-trait predictors captured phenotypic differences within sibships. This analysis covered height and the ten quantitative benchmark traits, comparing ancestry-matched scores and ensembles on common families within each analysis. Both scoring modes had positive within-family association coefficients with nominal 95% intervals above zero for all eleven traits in each ancestry. All 66 sibling-ordering concordance estimates exceeded 0.5; the interval included 0.5 only for the AFR hemoglobin ensemble (Supplementary Figure S4; Supplementary Table S16).

Within-family-to-population coefficient ratios had intervals below one for height in all three ancestries, BMI in EUR and AMR, systolic blood pressure in EUR, and diastolic blood pressure in EUR and AMR under both scoring modes. The AMR triglyceride ensemble also showed attenuation. Ratios for EUR alkaline phosphatase were above one with intervals excluding one under both scoring modes. The other 47 of 66 ratio intervals included one (Supplementary Figure S5; Supplementary Table S17).

Across 33 paired analyses, score combination within mv-SBayesRC increased sibling-ordering concordance with paired intervals above zero for AFR height, AMR height, and AFR white blood cell count. The remaining 30 intervals included or touched zero (Supplementary Figure S6; Supplementary Table S18).

Cross-method comparisons were restricted to height and T2D. We evaluated ancestry-matched mv-SBayesRC, independently fitted SBayesRC, and JointPRS scores, together with the joint and independent ensembles, on common families within each trait–ancestry cell (Supplementary Table S19). Across 18 paired contrasts, one nominal 95% interval favored mv-SBayesRC, two favored a comparator, and 15 included zero. For AMR height, the ancestry-matched mv-SBayesRC score exceeded independent SBayesRC in sibling-ordering concordance (original-sample difference, 0.0076; 95% interval, 0.0019 to 0.0136) but was lower than JointPRS (−0.0160; −0.0239 to −0.0076). For AFR T2D, the joint ensemble was lower than SBayesRC-multi in concordance among case–control sibling pairs (−0.0426; −0.0723 to −0.0138). None of the six joint-versus-independent ensemble intervals lay entirely above zero.

## 3 Discussion

Annotation-informed joint estimation improved prediction beyond combining independently fitted ancestry-specific scores, with the most consistent gains across quantitative traits. The independent control used the same inputs and implementation, and its ensemble followed the SBayesRC-multi strategy of Zheng et al. [2024]. Score combination narrowed the joint-versus-independent differences for height and T2D, indicating overlap in the predictive gains available through these two stages. Joint estimation shares evidence while estimating variant effects, whereas combination acts on the resulting scores. The covariance ablations identified an additional contribution beyond shared mixture membership, and annotations improved height prediction under both fitting strategies.

The choice of score configuration also matters in practice. An ancestry-matched joint score incorporates discovery information from all three ancestries without requiring target-ancestry data to estimate combination weights. Adding a calibration-trained ensemble improved the point estimate in 19 of 30 quantitative comparisons, but the ancestry-matched score was higher in 23 of 27 disease comparisons. These results separate the benefit of joint effect estimation from the benefit of subsequently combining its outputs. External benchmarks place these matched comparisons alongside methods with different approaches to sharing effects and combining scores [Ruan et al., 2022, Jin et al., 2024, Xu et al., 2025]. The evaluated predictors also differed in LD resources and tuning settings. Native MUSSEL and the additional MUSSEL-pipeline regression illustrate the importance of identifying the output: native MUSSEL exceeded the mv-SBayesRC ensemble for AFR LDL, whereas its additional regression combination was below it. Reporting such configurations alongside performance estimates makes multi-ancestry benchmarks interpretable [Wand et al., 2021, Gunn et al., 2025, Chen et al., 2026].

Ancestry-stratified analyses further contextualized discovery-information correlations. Sample-size associations varied in direction, while clump-count correlations changed from negative when pooled to positive within each ancestry. Pooling therefore entangles variation among traits with variation among ancestry groups. Sample size, case-control balance, detectable associations, and SNP heritability capture different aspects of discovery information. Detailed ablations including controlled changes in discovery size and composition would help distinguish their contributions.

Quantitative-trait prediction evidence was extended to within-family analyses to explore separation of phenotypic differences between siblings. Comparative performance was mixed. For AMR height, the ancestry-matched joint score exceeded independent SBayesRC in sibling-ordering concordance but was below JointPRS. Population explained variance and sibling-ordering concordance assess different outcomes in distinct samples, so the population rankings and within-family rankings address complementary questions.

Several limits define the scope of these findings. Evaluation was only within AoU, and a shared HapMap3 panel was used for all controlled SBayesRC comparisons. Covariance analyses covered height and T2D; annotation, mixture-membership, and discovery-composition sensitivities covered height alone. EUR-only heritability analyses involved few traits, and the disease association depended on prediction scale. Clinical ascertainment differed between discovery and evaluation for breast cancer and glaucoma, and quantitative benchmark measurements were unadjusted for medication use. Binary MUSSEL fits used total rather than documented effective sample sizes (Supplementary Methods, Section A.10). The model assigns each variant to the same null or non-null component across ancestries, and estimation uses an approximate covariance update and one chain without formal convergence diagnostics. Paired intervals are conditional on fitted effects and calibration weights; they exclude variation across inference runs and are unadjusted for multiple comparisons. Independent-cohort replication would help establish the robustness of the observed gains.

## 4 Methods

### 4.1 Study population and sample partitioning

We analyzed whole-genome sequence data and longitudinal electronic health record (EHR) phenotypes from All of Us Research Program Controlled Tier dataset version 9 (C2025Q4R6), accessed through the Researcher Workbench [All of Us Research Program Investigators, 2019, The All of Us Research Program Genomics Investigators, 2024]. We used ancestry assignments from the AoU Echo v4 r2 ancestry-prediction table and followed the sample-partitioning protocol of Ren et al. [2026]. Genome-wide relatedness graphs were constructed across ancestries using KING robust kinship estimates and a pairwise threshold of 0.0884 [Manichaikul et al., 2010]. Relatedness components selected for within-family analysis were reserved before remaining components were allocated across discovery, calibration, and evaluation partitions in a 70/5/25 ratio. Table 1 reports the allocation by ancestry.

**Table 1:** Participant allocation by ancestry and analysis partition. Relatedness components reserved for within-family analysis were held out before allocating the discovery, calibration, and evaluation partitions. Prediction was evaluated in AFR, AMR, and EUR. AFR, African; AMR, Admixed American; EAS, East Asian; EUR, European; MID, Middle Eastern; SAS, South Asian.

| Ancestry | Discovery | Calibration | Evaluation | Within-family holdout | Total |
|---|---|---|---|---|---|
| AFR | 60,717 | 4,292 | 21,516 | 14,275 | 100,800 |
| AMR | 62,436 | 4,484 | 22,416 | 18,592 | 107,928 |
| EAS | 10,259 | 742 | 3,755 | 1,137 | 15,893 |
| EUR | 195,034 | 13,931 | 69,655 | 24,094 | 302,714 |
| MID | 1,370 | 102 | 484 | 195 | 2,151 |
| SAS | 4,039 | 296 | 1,408 | 433 | 6,176 |
| **Total** | **333,855** | **23,847** | **119,234** | **58,726** | **535,662** |

We estimated principal components jointly in the discovery partition across all six ancestry groups (EUR, AFR, AMR, EAS, SAS, and MID), sampling up to 10,000 individuals per group, and projected the remaining participants onto this shared basis. Prediction analyses focused on EUR, AFR, and AMR.

### 4.2 Phenotype definitions

The analyses covered 21 traits: height and type 2 diabetes (T2D) for controlled comparisons, and ten additional quantitative traits and nine disease endpoints for benchmarking. The ten quantitative benchmark phenotypes used participant-level medians of eligible measurements; height used the mean of cleaned standing-height measurements. Quantitative outcomes were age-residualized and rank-based inverse-normal transformed within ancestry-by-partition-by-sex strata. Binary outcomes used trait-specific condition-concept or condition-name rules, repeat-evidence requirements, and control eligibility criteria. Breast cancer and glaucoma used distinct discovery and evaluation definitions, as detailed in Supplementary Methods, Section A.8.

Supplementary Table S21 lists the OMOP concepts defining each measurement or disease case. The accompanying phenotype records provide complete definitions, including control exclusions and processing rules; Supplementary Table S15 gives sample sizes. Ancestry-stratified SAIGE analyses [Zhou et al., 2018] are described in Supplementary Methods.

### 4.3 Variant, annotation, and LD inputs

The primary joint and independent mv-SBayesRC analyses used 1,143,680 variants shared across ancestry-specific HapMap3-based panels after quality control [The International HapMap 3 Consortium, 2010], with 96 BaselineLD version 2.2 annotations and an intercept [Gazal et al., 2017, Márquez-Luna et al., 2021]. LD was estimated separately in unrelated discovery participants from each ancestry, using 591 common block boundaries. The three ancestry-specific matrices were eigendecomposed independently; stored representations retained 99.5% of cumulative within-block LD variance, and inference used a 99% threshold. LD was modeled within blocks. These inputs were shared by the controlled comparisons in Figures 1 and 2 and the joint-versus-independent benchmark in Figure 3. Annotation ablations changed the annotation input while retaining the variant and LD resources. Supplementary Methods, Section A.7, describes reference samples, variant filtering, and summary-statistic completion. External predictors used method-specific LD resources and fitting settings, summarized in Supplementary Table S22 and Section A.10.

### 4.4 Annotation-informed multivariate model

For variant *j*, let ***β****_j_* = (*β_j_*_1_*,…, β_jK_*)^⊤^ denote the effects in *K* ancestry groups. Following the low-rank representation used by SBayesRC [Zheng et al., 2024], ancestry *a* and genomic block *b* contribute

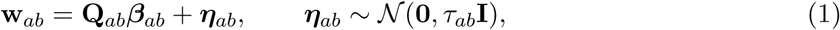

where **Q***_ab_* is the retained LD basis and *τ_ab_* is an ancestry- and block-specific residual variance. Variants are aligned across ancestries, but each likelihood uses the LD structure of its own ancestry.

The effect vector follows a multivariate mixture prior,

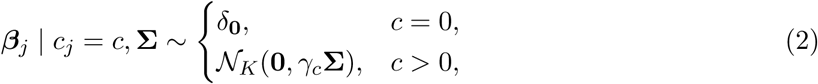

where *c_j_* is a shared mixture indicator, *γ_c_* is a component-specific variance multiplier, and **Σ** describes cross-ancestry effect covariance. Shared membership couples evidence across ancestries while allowing effect magnitudes and directions to differ. Mixture probabilities depend on each variant’s annotations through the continuation-ratio probit specification of SBayesRC. Annotation coefficients are estimated jointly with variant effects.

### 4.5 Effect estimation and score construction

Inference alternates between collapsed mixture-assignment updates, multivariate Gaussian effect updates, annotation updates, and covariance estimation. Integrating the effect vector out of the mixture-assignment update reduces the ancestry-coupling calculations to *K* ×*K* matrices. Covariance estimation uses an approximate update that combines scales calculated from the fitted genetic signal with a correlation matrix obtained by normalizing an auxiliary inverse-Wishart draw. Supplementary Methods specify this approximation, the residual-variance safeguard, and the fixed single-chain sampling schedule.

Mean sampled effect estimates define ancestry-specific scores,

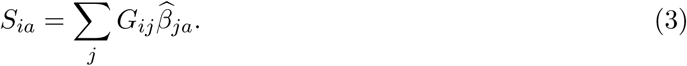

For target ancestry *t*, the ancestry-matched output is *S_it_*. In the joint model, its effects have been estimated using multiple discovery ancestries. The ensemble is a weighted combination 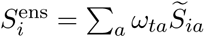. We standardized the component scores and estimated their weights jointly with covariates in the target-ancestry calibration sample, using ordinary least squares for quantitative outcomes and logistic regression for binary outcomes. The score standardizations and weights remained fixed during held-out point-estimate evaluation. Joint and independent mv-SBayesRC used the same combination procedure. The regression link used for combination is distinct from the explained-variance metric defined below.

### 4.6 Joint and independent inference and component analyses

We implemented independent SBayesRC as the single-ancestry configuration (*K* = 1) of our inference code and fitted it separately in each ancestry. Joint and independent fits used the same variant panel and annotation inputs for the matched comparisons. Combining the independent ancestry-specific scores in the target-ancestry calibration sample implements the SBayesRC-multi strategy [Zheng et al., 2024]. Both ancestry-matched scores and ensembles were evaluated for all 19 benchmark endpoints, with paired intervals for both score configurations.

For height and T2D, we compared independent fits, diagonal-covariance joint fits, and full-covariance joint fits using both ancestry-matched scores and ensembles. The diagonal-covariance model retained shared mixture membership and therefore remained distinct from independent fitting. Height alone was used for the annotation-by-inference factorial, with annotations enabled or disabled under joint and independent inference. Further height-only sensitivity analyses examined ancestry-specific mixture membership and each two-ancestry discovery subset, comparing ensemble point estimates.

### 4.7 External comparator configurations

We evaluated ancestry-matched or native target outputs, calibration-trained score combinations, and fixed-weight predictors as distinct configurations (Supplementary Table S1). PRS-CSx, JointPRS, and the MUSSEL pipeline had outputs in EUR, AFR, and AMR; SDPRX, MIXPRS-fission, and the fixed-weight JointPRS+SDPRX reference had outputs in AFR and AMR only. The fixed-weight JointPRS+SDPRX reference assessed a MIXPRS-like combination using fission-derived weights. A target-specific predictor can use several discovery ancestries and may contain an internal score-combination step. Native MUSSEL uses SuperLearner, whereas the additional MUSSEL-pipeline regression combines the available native and LDpred2 scores in our calibration sample. LDpred2 replaced missing native MUSSEL outputs. Supplementary Methods, Section A.10, gives the component-score rules, input conventions, and seven LDpred2 replacements.

### 4.8 Incremental and partial explained variance

Performance was assessed separately within each ancestry, with age, sex, and ten genetic principal components as covariates. After constructing each genetic score with its fixed SNP effects and calibration-derived combination weights, we fit evaluation-sample linear regressions of the phenotype on covariates alone and on covariates plus that score. The nuisance coefficients and scalar score coefficient in these evaluation regressions were estimated within the target ancestry. Let 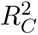 and 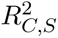 denote the resulting ordinary least-squares explained variances. The primary metric is incremental explained variance,

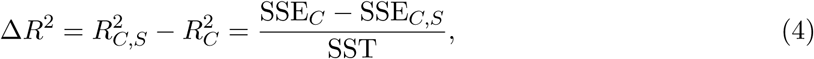

where SSE and SST denote residual and total sums of squares. Equivalently, Δ*R*^2^ = Cor(*Y, S*_⊥_*_C_*)^2^, where *S*_⊥_*_C_* is the score residual after regression on the covariates and an intercept, and *Y* is the phenotype before evaluation-sample covariate adjustment. For binary outcomes, Δ*R*^2^ measures the observed-scale linear-projection increment. The liability-scale sensitivity is described in Section A.11. Partial explained variance is 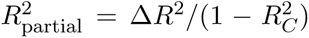. For a common evaluation sample and covariate model, changing between incremental and partial *R*^2^ multiplies all methods by the same positive factor. Method rankings and relative improvements are therefore unchanged, while absolute differences and intervals depend on the chosen scale.

### 4.9 Marginal and conditional paired uncertainty

We used two bootstrap procedures for the population benchmark. Marginal performance intervals resampled calibration and evaluation cohorts separately by family component, using 2,000 replicates. Calibration-trained combinations were refit in each replicate, while fixed-weight predictors retained their weights. These intervals include calibration- and evaluation-sampling variation conditional on the fitted SNP effects.

Paired method contrasts used 2,000 common evaluation-family resamples with score-combination coefficients fixed. We calculated method differences within each resample and used their 2.5th and 97.5th percentiles to form 95% intervals. These intervals condition on the fitted SNP effects and calibration weights. Reported confidence intervals are nominal and unadjusted for multiple comparisons.

Marginal performance tables use original-sample point estimates. The separately identified LDpred2 series uses mean performance across the 2,000 evaluation-family resamples, with combination coefficients fixed, and its intervals are conditional on that calibration fit. Ensemble and ancestry-matched paired tables use the mean bootstrap difference, which can differ from the subtraction of original-sample estimates. Supplementary Table S23 reports ancestry-matched differences, intervals, and positive-difference fractions. Height and T2D component contrasts used the same conditional paired procedure, with every score in a contrast evaluated on a common held-out sample.

### 4.10 Exploratory analyses of discovery information

We related absolute prediction advantages to discovery sample size, LD-clumped lead-variant counts, and EUR SNP-heritability estimates, analyzing quantitative and binary traits separately. The primary contrast compared joint and independent ancestry-matched scores. Additional analyses used the ensemble and external-comparator contrasts. Spearman correlations, trait-cluster bootstrap intervals, and ancestry-stratified sensitivities are described in Supplementary Methods, Section A.11.

### 4.11 Paired component contrasts

We estimated paired contrasts for joint-versus-independent fitting and full-versus-diagonal covariance in height and T2D, and for annotations enabled versus disabled in height. Ancestry-matched and ensemble predictions were evaluated on the same family-component resamples, with each model’s calibration weights fixed. For the joint-versus-independent and covariance comparisons, let *Q_F,m_* and *Q_C,m_* be incremental *R*^2^ for the full joint model and the comparison model using ancestry-matched scores, and let *Q_F,e_* and *Q_C,e_* denote their ensemble counterparts. We defined the narrowing contrast as

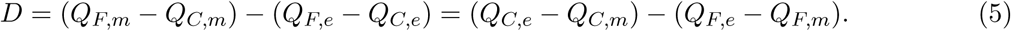

A positive value indicates that score combination increases performance more for the comparison model than for the full joint model. We calculated *D* within each bootstrap replicate and preserved dependence among the four estimates to compute nominal 95% intervals. For annotation comparisons, *F* and *C* instead denote annotation-enabled and annotation-disabled fits within the same inference procedure.

Supplementary Table S14 reports original-sample contrasts and bootstrap means separately. Component-contrast figures show bootstrap means, while absolute-performance panels show original-sample estimates. Directional support, reported as *p*_win_ or *f*_+_, is the fraction of resampled differences above zero, not a hypothesis-test *p*-value or a posterior probability.

### 4.12 Within-family association and prediction

We evaluated mv-SBayesRC within families for height and the ten quantitative benchmark traits. Outcomes were analyzed on age-adjusted, within-sex rank-normalized scales. We evaluated ancestry-matched scores and ensembles separately within EUR, AFR, and AMR modeled sibships, giving 33 paired score-mode comparisons. Each paired comparison used the intersection of modeled family sets for the two scores. A separate analysis compared methods for height and T2D.

We estimated within-sibship associations from participant genotypes using a within/between decomposition and compared them with population associations in common score units. For participant *i* in family *f* (*i*), we decomposed the score into a between-family component 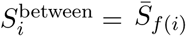 and a within-sibship component 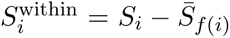. We fitted *Y* ∼ *S*^within^ + *S*^between^ + *C*, with age and sex as covariates *C*. The within-sibship coefficient measures association with deviations from the family-mean score, and the between-family coefficient measures association with that mean. This decomposition does not separately identify shared environmental or parental genetic effects. We estimated the population coefficient *β*_pop_ from *Y* ∼ *S* + *C* on the same participants. Both regressions used scores standardized once within each trait, ancestry, and scoring-mode cohort, with the transformation held fixed during family resampling. We calculated the within-family-to-population coefficient ratio as

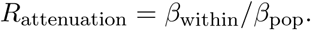

The ratio summarizes the change in association magnitude. We also measured sibling-ordering concordance as agreement between score ordering and transformed-phenotype ordering across unordered sibling pairs, with half-credit for ties and chance concordance of 0.5. Families were weighted by their number of contributing pairs. We bootstrapped whole families to compute nominal 95% intervals for coefficient ratios and concordance. Supplementary Table S16 reports family and pair counts for the absolute summaries. Supplementary Table S18 reports analysis-specific family counts and original-sample differences for the paired comparisons. The supplementary forest plot displays bootstrap means in the reverse direction, ensemble minus ancestry-matched, with interval limits transformed as [−*U,* −*L*].

For cross-method comparisons, we evaluated five predictors for height and T2D in EUR, AFR, and AMR: ancestry-matched scores from mv-SBayesRC, independent SBayesRC, and JointPRS, plus the mv-SBayesRC and SBayesRC-multi ensembles. Each trait–ancestry cell used the intersection of modeled discordant families across all five predictors. Height concordance measured transformed-phenotype ordering over unordered sibling pairs, while T2D concordance measured whether the case had the higher score within each case–control sibling pair. Ties received half-credit, and families were weighted by their number of contributing pairs. We compared mv-SBayesRC with independent SBayesRC for ancestry-matched scores, mv-SBayesRC with JointPRS for ancestry-matched scores, and the joint with the independent ensemble, giving 18 contrasts across six trait–ancestry cells. Supplementary Table S19 reports original-sample differences, nominal 95% percentile intervals, positive-difference fractions, and the common-family and pair counts for each cell. Intervals used 2,000 common family-level resamples and condition on the fitted predictors.

## Data availability

Individual-level AoU data are available to authorized researchers through the All of Us Researcher Workbench, subject to program access requirements.

## Acknowledgments

We thank the All of Us participants for their contributions and the National Institutes of Health’s All of Us Research Program for making the data available.

## Funding and competing interests

This work was funded by Reticular. All research was conducted during employment at Reticular. G.R., C.R., I.N., and J.Y. are employees of Reticular and hold equity in the company. Reticular has a commercial interest in the development and application of polygenic risk prediction methods. The authors declare no other competing interests.

## A Supplementary methods

### A.1 Summary-statistic likelihood and low-rank LD representation

For ancestry *a*, let ***X****_a_* be the standardized genotype matrix, ***y****_a_* the phenotype vector, and ***β****_a_* the SNP-effect vector. Under the additive model ***y****_a_* = ***X****_a_**β**_a_* + ***ɛ****_a_*, with residual variance 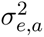, the summary-statistic approximation is

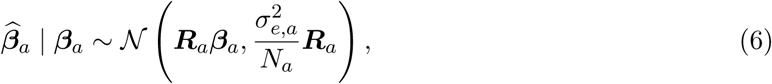

where ***R****_a_* is ancestry-specific LD and *N_a_* is the GWAS analysis sample size. Binary inputs use the total case-plus-control count, as detailed in Section A.7. Within block *b*, the retained eigendecomposition is 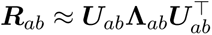. Projection onto this eigenspace yields

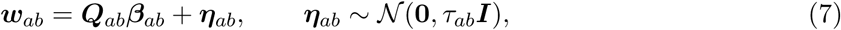

with 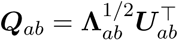 under the corresponding normalization of ***w****_ab_* and *τ_ab_*. Ancestries have separate LD bases and residual variances, and cross-block LD is assumed to be negligible. Residual variance is updated using a scaled-inverse-*χ*^2^ conditional distribution when the fitted-signal diagnostic exceeds 1.1. Otherwise, it remains at the ancestry-specific phenotype variance.

### A.2 Functional annotation-informed mixture prior

Mixture probabilities follow the continuation-ratio probit specification of SBayesRC. For annotation vector ***A****_j_*, including an intercept, define

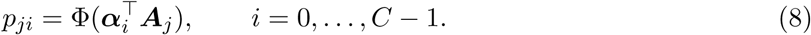

The probability of assignment to component *c* is

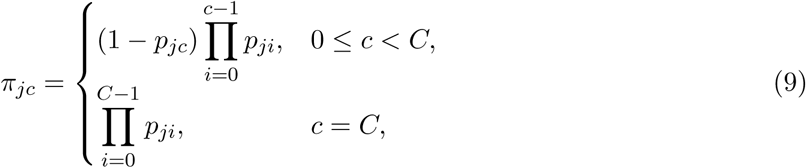

with an empty product equal to one. At each cut, the probability is conditional on proceeding beyond the preceding cuts. Component zero is a point mass at zero and non-null components have relative effect variances *γ_c_* and share the cross-ancestry covariance matrix in Equation 2.

Each cut has a flat intercept prior and a Gaussian ridge prior on the other coefficients,

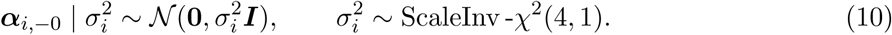

Annotation coefficients and ridge variances are updated on each MCMC iteration using Albert–Chib latent-normal augmentation [Albert and Chib, 1993]. The regression at cut *i* uses variants with *c_j_* ≥ *i*. The latent variable is truncated above zero when *c_j_ > i* and at or below zero when *c_j_* = *i*. Coefficients are updated by a coordinate sweep across cuts. A non-null component shares membership across ancestries and has a continuous effect distribution in each ancestry.

### A.3 Collapsed SNP-wise effect updates

Let ***q****_ja_* denote the column of ***Q****_ab_* associated with variant *j*. Conditional on other effects, define

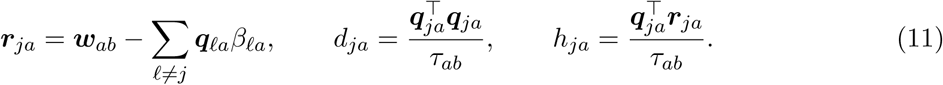

With ***D****_j_* = diag(*d_j_*_1_*,…, d_jK_*) and ***h****_j_* = (*h_j_*_1_*,…, h_jK_*)^⊤^, the conditional posterior for a non-null component is Gaussian with

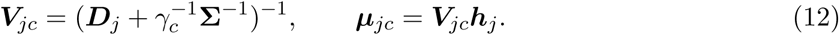

Integrating the effect vector out gives the component Bayes factor relative to the null,

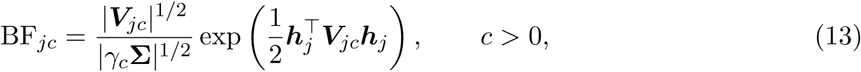

with BF*_j_*_0_ = 1. Mixture assignments are sampled with probabilities

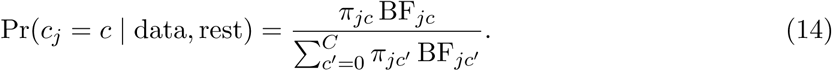

Effects are then sampled from N*_K_*(***µ****_jc_, **V**_jc_*) for non-null assignments, or set to zero. The multivariate part of this update requires only *K* × *K* systems.

### A.4 Cross-ancestry covariance parameterization

The covariance update combines deterministic effect scales with a sampled correlation structure. At iteration *t*,

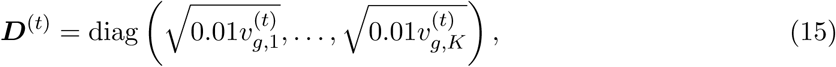

where 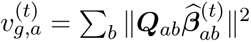 is the squared norm of ancestry *a*’s current fitted genetic signal, summed over the low-rank eigenbasis blocks (the same scale on which the likelihood is defined). The non-null effect scatter is

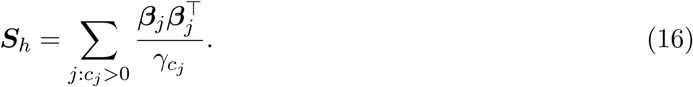

An auxiliary standardized covariance is drawn as

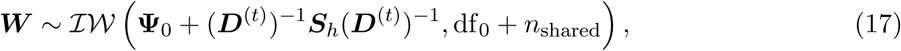

where df_0_ = *K* + 3, **Ψ**_0_ = 0.005***I***, and *n*_shared_ counts non-null shared assignments. The draw is normalized and rescaled:

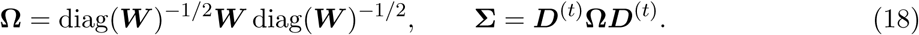

Normalization discards the diagonal scales of ***W***, and rescaling sets the diagonal of **Σ** to 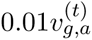. This normalization makes the covariance update approximate: it does not sample from the full conditional distribution of **Ω** given the fixed diagonal scales. At *K* = 1, normalization gives **Ω** = 1 and the component variance becomes Var(*β* | *c*) = *γ_c_* · 0.01 *v_g_*, the per-iteration anchor used by the shared *K* = 1 implementation.

### A.5 Sampling configuration

We used one MCMC chain per fit across all 21 endpoints, with 3,000 iterations, 1,000 burn-in iterations, and every tenth post-burn-in draw retained (200 draws). We summarized the retained draws by mean sampled effects, sample standard deviations, and empirical non-null inclusion frequencies. The mixture had five components with relative multipliers *γ* ∈ {0, 0.001, 0.01, 0.1, 1.0}, including the point-mass spike, and initial occupancy (0.990, 0.005, 0.003, 0.001, 0.001). Annotation coefficients started at zero, and ancestry-specific fitted genetic variances started at 0.5 *v_y,a_*. Variance-component priors were scaled inverse-*χ*^2^ with *ν_β_* = *ν_ε_* = 4. The auxiliary inverse-Wishart draw used df_0_ = *K* + 3 (6 for three-ancestry fits) and **Ψ**_0_ = 0.005 ***I***. Within-block eigenbases retained 99% of cumulative variance, and the fitted-signal resampling threshold was 1.1.

The primary joint model used shared mixture membership and full cross-ancestry covariance. Diagonal-covariance fits constrained **Σ** to its diagonal. Height sensitivity analyses additionally examined annotation-disabled models and ancestry-specific mixture membership. We used a fixed sampling schedule; convergence was not formally assessed.

### A.6 Missing ancestry–variant observations

Setting *d_ja_* = *h_ja_* = 0 removes the direct likelihood contribution of a missing ancestry–variant observation while retaining information transmitted through the prior. All primary comparisons used three GWAS inputs completed across the common 1,143,680-variant panel, so the reported benchmarks concern this shared-panel setting.

### A.7 Genomic resources and summary-statistic processing

Ancestry-specific variant panels were constructed on the GRCh38 reference. Variants required a genotype call rate of at least 98%, at least 20 minor-allele carriers, and positive genotype variance. The minor-allele count also had to meet the adaptive threshold max{20, min[100, ⌈*n*_called_*/*100⌉]}, where *n*_called_ is the number of participants with a nonmissing genotype at that variant. No Hardy–Weinberg-equilibrium filter was applied. After filtering, the panels contained 1,147,068 EUR, 1,145,448 AFR, and 1,146,881 AMR variants. The common panel was the intersection of these three, retaining 1,143,680 variants.

LD reference samples comprised 191,154 EUR, 57,162 AFR, and 60,392 AMR unrelated discovery participants, overlapping the discovery GWAS samples. The 591 blocks had common boundaries but separate ancestry-specific LD matrices and eigensystems. At construction, components accounting for at least 99.5% of cumulative LD variance were stored; only a 99% threshold was used for inference.

GWAS effects were standardized as

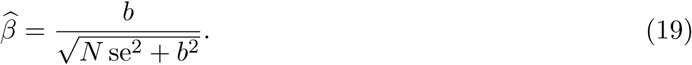

GWAS inputs were imputed to complete the shared panel. Within each LD block, GWAS *z* statistics of typed variants were propagated to missing panel variants through the conditional-normal mean of the reconstructed LD matrix ***R*** ≈ ***U* Λ*U*** ^⊤^ + 0.1***I***, truncated at 99.5% of cumulative variance. Imputed statistics were converted back to effect scale using the median per-SNP scale factor. Across the 19 benchmark traits and T2D, between 3 and 10,458 variants per ancestry-specific input were imputed, with typed variants available in every block.

For mv-SBayesRC and the matched independent fits, the per-variant sample size is the GWAS analysis size. For binary endpoints, this is the total case-plus-control count of the ancestry-stratified SAIGE analysis. Quantitative effects and standard errors refer to the age-residualized, inverse-normal scale defined in Section A.8. Score weights are mean sampled standardized effects multiplied back by the per-SNP denominator 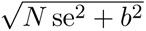, yielding per-allele dosage-scale weights on the GWAS-reported trait scale (inverse-normal units for quantitative traits, log-odds units for binary SAIGE inputs).

### A.8 Phenotype ascertainment and transformation

The ten quantitative benchmark endpoints accepted prespecified unit identifiers and applied trait-specific range filters to the recorded numeric values before aggregation. Eligible measurements within a 20-year lookback from the latest observation-period end were summarized by the participant-level median. Values were used without unit conversion or medication adjustment. Supplementary Table S21 lists the measurement concept IDs; the accompanying phenotype records give accepted units, ranges, and aggregation rules. Within each ancestry, data partition, and sex stratum, quantitative measurements were residualized on an intercept and age. Residuals *r_i_* were transformed using average ranks for ties,

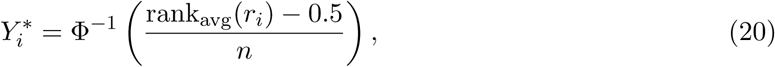

where *n* is the number of participants in that stratum.

Disease definitions varied in their concept sets, qualifying-event windows, and control exclusions. Atrial fibrillation, coronary artery disease, and venous thromboembolism used condition-name patterns with explicit exclusions, resolved against the analysis vocabulary to obtain case and control-exclusion concept sets. Other endpoints used OMOP roots with descendant expansion, enumerated concept sets, or reviewed concept classes. Supplementary Table S21 lists the case-defining OMOP concepts.

T2D required at least two qualifying diagnosis dates at least 30 days apart within a two-year lookback, indexed at the participant’s latest observation-period end date. Ascertainment used diagnoses from descendant-expanded concept sets. Controls required at least two years of observation history and no qualifying evidence through the index date. Medication and laboratory evidence were not used.

Prostate cancer was restricted to males. Cases required dated direct, advanced, history, or self-report evidence on or before the index date. Controls required at least 1,825 days of observation and no evidence in any category, including indeterminate or undated events. Participants who met neither the case nor the control criteria were classified as indeterminate and excluded.

Breast cancer was restricted to females and included primary invasive cancers, in situ lesions, and cancers with unspecified invasiveness. Both definitions used a five-year lookback and required evidence during observation. Discovery cases required at least one qualifying date, whereas evaluation cases required at least two dates separated by at least 30 days. The phenotype index was the first qualifying diagnosis for cases and the latest observation-period end for controls. Controls required at least five years of observation and no qualifying primary, in situ, unspecified-invasiveness, secondary, or metastatic breast-cancer evidence on or before their index date. Discovery controls were at least 65 years old; evaluation had no minimum control age.

Glaucoma discovery used a self-report endpoint requiring at least one qualifying survey response. Evaluation used the primary open-angle glaucoma definition, based on diagnoses from the descendant-expanded concept sets in Supplementary Table S21. Controls were at least 40 years old, had a qualifying eye-examination procedure, and had no evidence in the specified glaucoma exclusion sets. Inflammatory bowel disease used a fixed, enumerated concept union; the primary endpoint required at least two diagnosis dates separated by at least 30 days. For these disease definitions, the case index was the first qualifying event and the control index was the latest observation-period end. The accompanying phenotype records distinguish the discovery labels, primary evaluation endpoints, and additional sensitivity definitions.

### A.9 Calibration implementation

Calibration-trained combinations fitted component scores jointly with age, sex, and ten principal components. SBayesRC ensembles used the three standardized ancestry-specific scores. External quantitative-trait combinations used ordinary least squares on the raw component scores. Binary combinations used logistic regression on standardized scores, fitted by iteratively reweighted least squares with an *L*_2_ penalty on score columns and an unpenalized intercept. We evaluated the resulting weighted genetic-score sum. Section A.10 identifies the components for each configuration. Fixed-weight predictors and native MUSSEL outputs retained their existing weights. The incremental explained-variance estimand, held-out projection, and bootstrap procedures are defined in Methods.

### A.10 External comparator configurations

Supplementary Table S22 summarizes fitting settings and LD resources for PRS-CSx, JointPRS, SDPRX, and MUSSEL. PRS-CSx and JointPRS used the same published UK Biobank HapMap3 LD resource. SDPRX used the published 1000 Genomes HapMap3 pairwise resources for EUR–AFR and EUR–AMR. MUSSEL and LDpred2 used ancestry-specific LD reconstructed from the All of Us discovery genotype panels described in Section A.7, in the formats required by those methods. External comparisons therefore used method-specific LD resources, whereas the controlled joint and independent SBayesRC comparisons shared the same inputs.

PRS-CSx [Ruan et al., 2022] used fixed global shrinkage, ϕ = 0.01, whereas JointPRS [Xu et al., 2025] used automatic global shrinkage. The SDPRX configuration in Supplementary Table S22 used cross-population correlation 0.8 and shared causal-variant membership, while permitting different effect magnitudes [Zhou et al., 2023]. Its 1,000 MCMC iterations included 200 burn-in iterations, leaving 800 post-burn-in effect draws. The table reports the sampling and thinning schedules.

MUSSEL [Jin et al., 2024] used an LDpred2 grid [Privé et al., 2020] of heritability multipliers {0.3, 0.7, 1.0, 1.4} and 21 causal-SNP-proportion settings, followed by chromosome-wise multivariate fitting. Native target-specific weights were produced by SuperLearner using `SL.glmnet, SL.ridge`, and `SL.lm` on the pipeline’s tuning cohort. We also evaluated an additional OLS or logistic regression of the available scores: three native MUSSEL scores and three LDpred2 scores when all outputs were present, with fewer native scores when some were unavailable. Missing native weights led to LDpred2 replacements for seven target outputs (inflammatory bowel disease and primary open-angle glaucoma in all three ancestries and breast cancer in AFR). These replacements were determined by output availability, independently of evaluation outcomes, and are labeled LDpred2 in Supplementary Table S1 and the benchmark results.

PRS-CSx, JointPRS, SDPRX, and MUSSEL used ancestry-specific discovery sample sizes. For binary traits, these were the SAIGE case-plus-control counts. MUSSEL’s documentation specifies the effective-sample-size convention *N*_eff_ = 4*/*(1*/N*_case_ + 1*/N*_control_) [MUSSEL developers]; its binary results here reflect total *N*. The effect of the alternative effective-size convention remains untested. Fission-specific refits used reduced training sample sizes.

The configuration labeled MIXPRS-fission [Xu et al., 2026] used four GWAS fissions at a training-to-tuning ratio of 3.0, followed by JointPRS and SDPRX refitting and the upstream non-negative score-combination procedure. We evaluated the resulting native score for each target ancestry.

The separate fixed-weight JointPRS+SDPRX reference applied the mean of the four fission-derived non-negative weight vectors directly to unstandardized component scores, without an additional individual-level calibration fit. It combined three JointPRS ancestry scores with the EUR and target-ancestry SDPRX scores. This diagnostic combination is distinct from MIXPRS-fission, whose upstream combination includes component normalization.

### A.11 Discovery-information analyses

Discovery information was summarized for each of the 57 benchmark trait–ancestry cells. For quantitative traits, the sample-size measure was the discovery GWAS sample count. For binary traits, we calculated *N*_eff_ = 4*N*_case_*N*_control_*/*(*N*_case_ + *N*_control_) from the discovery counts and rounded it to the nearest integer.

We counted genome-wide significant lead variants after clumping the discovery GWAS with PLINK 2 [Chang et al., 2015, Purcell et al., 2025], using an index-variant threshold of *P <* 5 × 10^−8^, secondary-variant threshold of *P <* 0.01, *r*^2^ = 0.1, and a 250-kb radius. Clumping used the full ancestry-specific AoU discovery genotype panels, each containing approximately 7.7 million variants. Counts covered all 22 autosomes and included index variants available in these panels.

EUR SNP heritability was estimated with LD Score regression [Bulik-Sullivan et al., 2015], using LD scores calculated over 1,000-kb windows after restricting the AoU EUR reference to the 1,143,680-variant HapMap3 intersection. Heritability normalization used the 1,046,645 reference variants with minor-allele frequency above 5%. The same LD-score files supplied the reference and regression weights. Each trait used its constant nominal GWAS sample size, including total case-plus-control *N* for binary traits, without mixed-model effective-sample-size calibration. Supplementary Table S26 reports the observed-scale estimates, standard errors, intercepts, and regression-SNP counts for ten quantitative and nine binary traits. Heritability analyses were restricted to EUR.

The primary outcome was the bootstrap-mean difference in incremental *R*^2^ between joint and independent ancestry-matched scores. Binary outcomes used the observed-scale increment defined in Equation 4. A separate sensitivity applied the ascertainment correction of Lee et al. [2012] to each score’s increment *r* within each resample, before taking the paired difference:

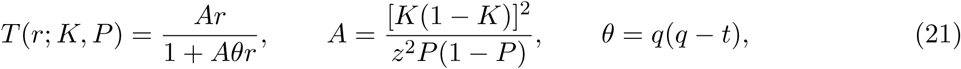

where *t* = Φ^−1^(1 − *K*), *z* = *ϕ*(*t*), *q* = *z*(*P* − *K*)*/*[*K*(1 − *K*)], *K* is the assumed population prevalence, and *P* is the case fraction in that resample. We assumed prevalences of 0.03 for atrial fibrillation, 0.065 for coronary artery disease, 0.081 for venous thromboembolism, 0.02 for primary open-angle glaucoma, 0.01 for inflammatory bowel disease, 0.45 for hypertension, 0.04 for gout, and 0.10 each for breast and prostate cancer, using the same value across ancestries. Additional contrasts compared the joint ensemble with the calibration-trained, native, or fixed-weight configurations in the external-comparator tables, including SBayesRC-multi.

We calculated Spearman correlations separately for quantitative and binary traits. Nominal 95% intervals used 2,000 bootstrap resamples, retaining all available ancestry cells from each selected trait. This resampling accounts for repeated ancestry observations within a trait but does not adjust for differences between ancestries. We therefore also examined correlations within each ancestry and after subtracting ancestry-specific mean ranks from the ranked predictor and outcome. Focused omission sensitivities examined AFR white blood cell count, which had an unusually large clump count; EUR body mass index; and body mass index in all three ancestries. All cells remained in the primary analysis. The trait bootstrap conditioned on the cell estimates and did not propagate their estimation error or the uncertainty of the heritability estimates.

### A.12 Within-family analysis configuration

Family identifiers were obtained from SNIPAR imputations [Young et al., 2022] for the relatedness components reserved for family analysis. The relatedness graph used a KING pairwise-kinship threshold of 0.0884. A modeled family required at least two members complete on phenotype, the participant’s score, age, and sex. Binary analyses additionally required phenotype-discordant families. Scores were standardized once within each modeled cohort using its mean and standard deviation, with this transformation held fixed during resampling. Within- and between-family score components were computed from the standardized score.

Methods specify the within/between coefficient model, sibling-ordering concordance, and family bootstrap. Paired score comparisons used intersections of modeled family sets. Supplementary Tables S16 and S18 report the analysis-specific denominators. Supplementary Table S19 uses original-sample differences.

### A.13 Association analysis and software

We used SAIGE 1.5.2 [Zhou et al., 2018] to fit GWAS marginal estimates. Binary association analyses fitted logistic mixed models with leave-one-chromosome-out fitting and sex, age, age^2^, and PC1–PC10 as covariates. Supplementary Table S15 reports the analysis sample sizes and binary case and control counts. Joint and independent fitting used a shared Python implementation following the SBayesRC v0.2.6 conventions described above.

### A.14 Compute accounting

For joint and independent SBayesRC, compute estimates were calculated as successful fitting-process duration multiplied by the configured vCPUs: 64 for one joint three-ancestry fit and 32 for each independent fit. External-method estimates used machine vCPUs multiplied by summed cloud-task running durations. Supplementary Table S20 lists the included training stages and mean estimates. MUSSEL includes multivariate fitting and ensemble training, with LDpred2 counted separately. SDPRX sums EUR–AFR and EUR–AMR fits. MIXPRS includes 16 fission-specific refits per endpoint, with four replicates of each of JointPRS and SDPRX for AFR and AMR.

## B Supplementary results

### B.1 Sensitivity of height prediction to mixture membership and discovery ancestry

Additional height analyses compared ensemble point estimates under ancestry-specific mixture membership and different discovery-ancestry compositions. With functional annotations enabled, the model with ancestry-specific mixture membership achieved ensemble Δ*R*^2^ of 0.3039 in EUR, 0.1446 in AFR, and 0.2258 in AMR, compared with 0.3078, 0.1610, and 0.2375 for the full model with shared membership.

We also compared the full three-ancestry height model with each two-ancestry model (Supplementary Figure S1). Adding target-ancestry discovery data increased ensemble Δ*R*^2^ by 0.1326 in EUR, 0.0379 in AFR, and 0.0314 in AMR. Adding EUR to the AFR+AMR model increased AMR prediction by 0.0717.

**Figure S1:**
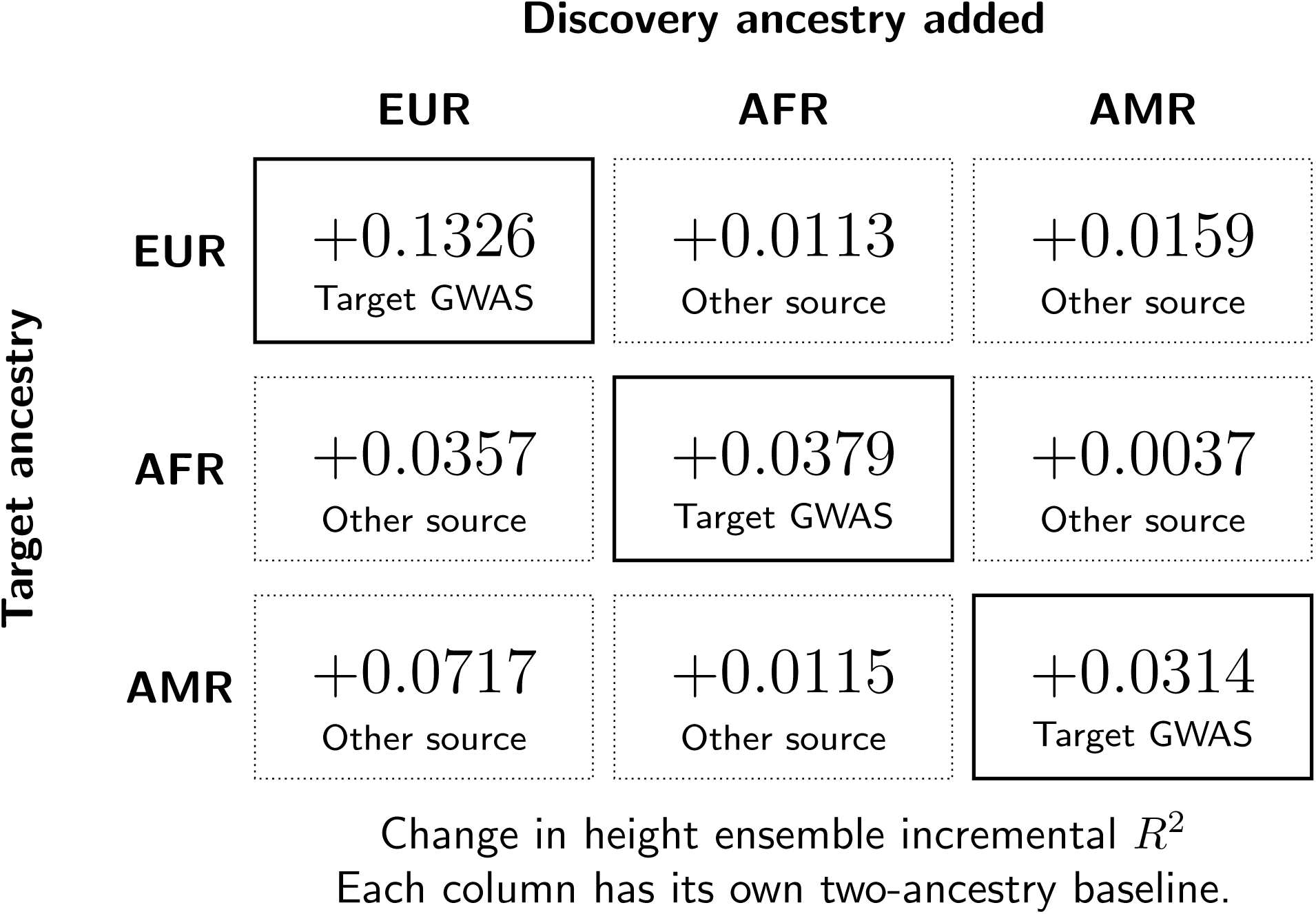
Height prediction after adding a discovery ancestry. Each entry is the change in ensemble Δ*R*^2^ between the full three-ancestry model and a model trained on the other two ancestries. Columns identify the discovery ancestry added and rows identify the evaluation ancestry. Diagonal entries add the target ancestry’s own GWAS; off-diagonal entries add another ancestry while retaining the target GWAS. Each column has its own two-ancestry baseline. Differences reflect the combined changes in discovery information, estimated effects, and available ensemble scores, and are reported as descriptive point estimates.

### B.2 Changes in prediction after score combination

Supplementary Figure S2 compares ensemble and ancestry-matched prediction for mv-SBayesRC and JointPRS across the 19-endpoint benchmark. For mv-SBayesRC, the ensemble had the higher point estimate in 19 of 30 quantitative-trait comparisons and four of 27 disease comparisons. The ancestry-matched score was higher in the remaining 11 quantitative and 23 disease comparisons.

**Figure S2:**
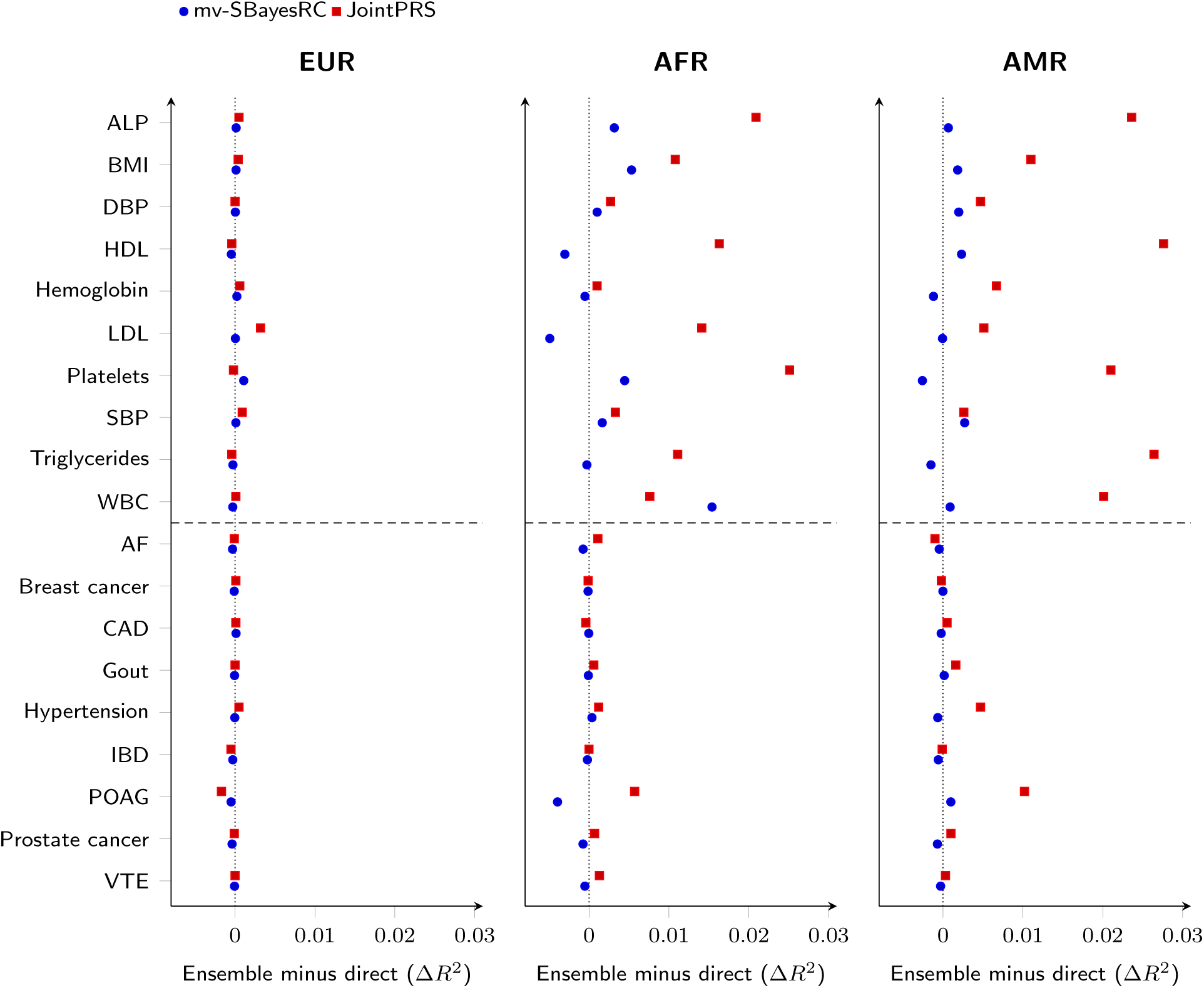
Changes in prediction after score combination vary across endpoints. Points show ensemble-minus-ancestry-matched differences in incremental explained variance, Δ*R*^2^, for mv-SBayesRC (circles) and JointPRS (squares) across the 19-endpoint benchmark. Positive values favor the ensemble. The horizontal divider separates ten quantitative traits (above) from nine disease endpoints (below). The mv-SBayesRC differences use the same evaluation participants for both scoring modes; JointPRS differences are calculated from the marginal original-sample estimates. These are descriptive point differences.

### B.3 Exploratory associations with discovery characteristics

We examined how absolute prediction differences varied with discovery information across the ten quantitative traits and nine disease endpoints. Supplementary Methods, Section A.11, defines the sample-size measures, LD-clumped lead-variant counts, EUR SNP heritability estimates, and correlation procedures for these analyses.

For quantitative ancestry-matched prediction, within-ancestry sample-size correlations were 0.418 in EUR, −0.297 in AFR, and −0.539 in AMR. Clump-count correlations were positive in all three groups (0.636, 0.109, and 0.608, respectively). In contrast, the pooled correlation with discovery *N* was *ρ* = −0.681 (nominal 95% trait-bootstrap interval, −0.877 to −0.491), and the pooled correlation with clump count was −0.405 (−0.596 to −0.267). The EUR heritability correlation was 0.406 (−0.325 to 0.875).

For AFR white blood cell count, 1,774 of the 1,778 LD-clumped lead variants were on chromosome 1. Omitting this cell left the pooled quantitative clump-count correlation negative (Supplementary Table S24).

Omitting the three BMI ancestry cells yielded correlations of −0.740 with discovery *N* and −0.417 with clump count across the remaining 27 quantitative trait–ancestry cells (Supplementary Table S24).

For ancestry-matched disease prediction, the observed-scale Δ*R*^2^ difference showed little pooled association with *N*_eff_ (*ρ* = −0.022; −0.604 to 0.486) or clump count (−0.200; −0.562 to 0.216). Across the nine EUR disease endpoints, the correlation with observed-scale heritability was 0.767 (0.189 to 1.000). The corresponding correlation for liability-scale prediction differences was 0.017 (−0.798 to 0.815). The liability-scale correlation with *N*_eff_ was −0.473 (−0.872 to 0.032). Supplementary Figure S3 shows the ancestry-matched sample-size and heritability comparisons; Supplementary Table S24 gives the pooled, ancestry-stratified, and cell-omission sensitivities.

For the mv-SBayesRC ensemble, sample-size correlations were negative against all seven comparator configurations in the quantitative analysis, with five nominal intervals below zero. These included the comparison with SBayesRC-multi (*ρ* = −0.495; −0.790 to −0.193) and the additional MUSSEL-pipeline regression (−0.745; −0.815 to −0.554). All seven disease sample-size correlation intervals included zero. Quantitative heritability intervals also included zero for every configuration with EUR outputs. The disease heritability correlation was positive for the additional MUSSEL-pipeline regression (0.756; 0.200 to 0.982), but the other available intervals included zero. These analyses used the calibration-trained, native, or fixed-weight predictors listed in Supplementary Table S25, with AFR and AMR coverage only for SDPRX, MIXPRS-fission, and fixed-weight JointPRS+SDPRX.

**Figure S3:**
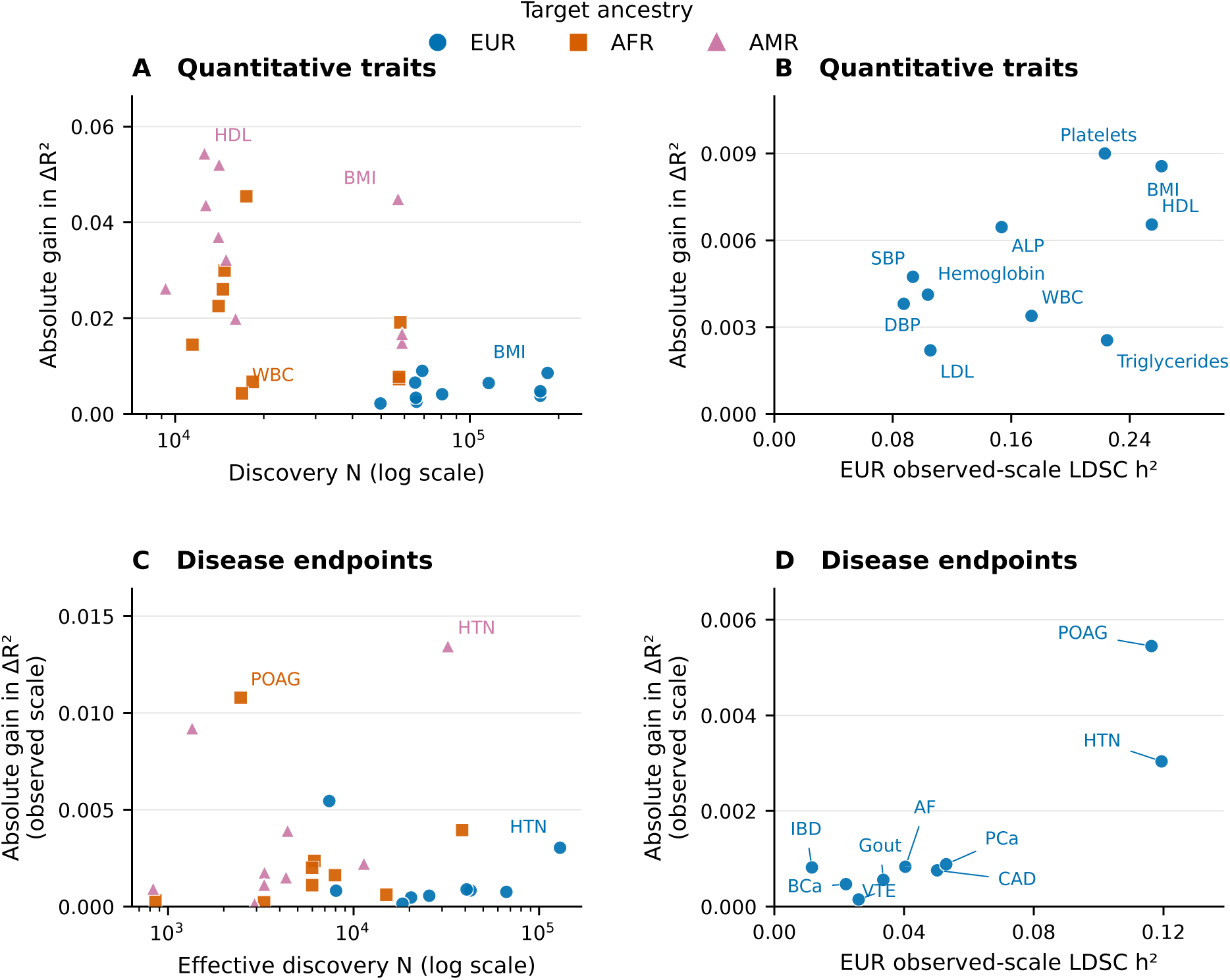
Discovery sample size and EUR LDSC estimates in relation to absolute gains from joint estimation. Points are trait–ancestry cells, with colors and symbols identifying ancestry. The outcome is the bootstrap-mean difference in ancestry-matched prediction between mv-SBayesRC and independent SBayesRC. **A, B,** Ten quantitative traits: incremental *R*^2^ gains versus target-ancestry discovery *N* (30 cells) and EUR observed-scale LDSC *h*^2^ (ten cells). **C, D,** Nine disease endpoints: observed-scale incremental *R*^2^ gains versus effective discovery *N* (27 cells) and EUR observed-scale *h*^2^ (nine cells). Sample-size axes are logarithmic; panel scales differ. Labels identify selected sample-size points and all EUR heritability points; BCa, breast cancer; PCa, prostate cancer; HTN, hypertension. These associations are descriptive. Nominal correlation intervals, ancestry-stratified results, clump-count sensitivities, and the separate liability-scale analysis appear in Supplementary Table S24. Supplementary Table S26 reports the LDSC standard errors and nominal sample sizes. Correlation intervals condition on the estimated gains and heritabilities.

### B.4 Computational resource estimates

Across the 19-endpoint benchmark, mean compute estimates were approximately 47 vCPU-hours for one joint three-ancestry fit and 64 vCPU-hours for three independent SBayesRC fits. Supplementary Table S20 groups these estimates and the comparator training stages by accounting convention. Cross-method efficiency comparisons are limited by differences in stage coverage and accounting conventions (Supplementary Methods, Section A.14).

### B.5 Within-family association and prediction

Supplementary Figure S4 shows sibling-ordering concordance for ancestry-matched scores and ensembles across the eleven quantitative traits. Supplementary Figure S5 reports within-family-to-population coefficient ratios, and Supplementary Figure S6 shows paired changes in concordance after score combination. Family and pair counts accompany the estimates in Supplementary Tables S16–S19.

**Figure S4:**
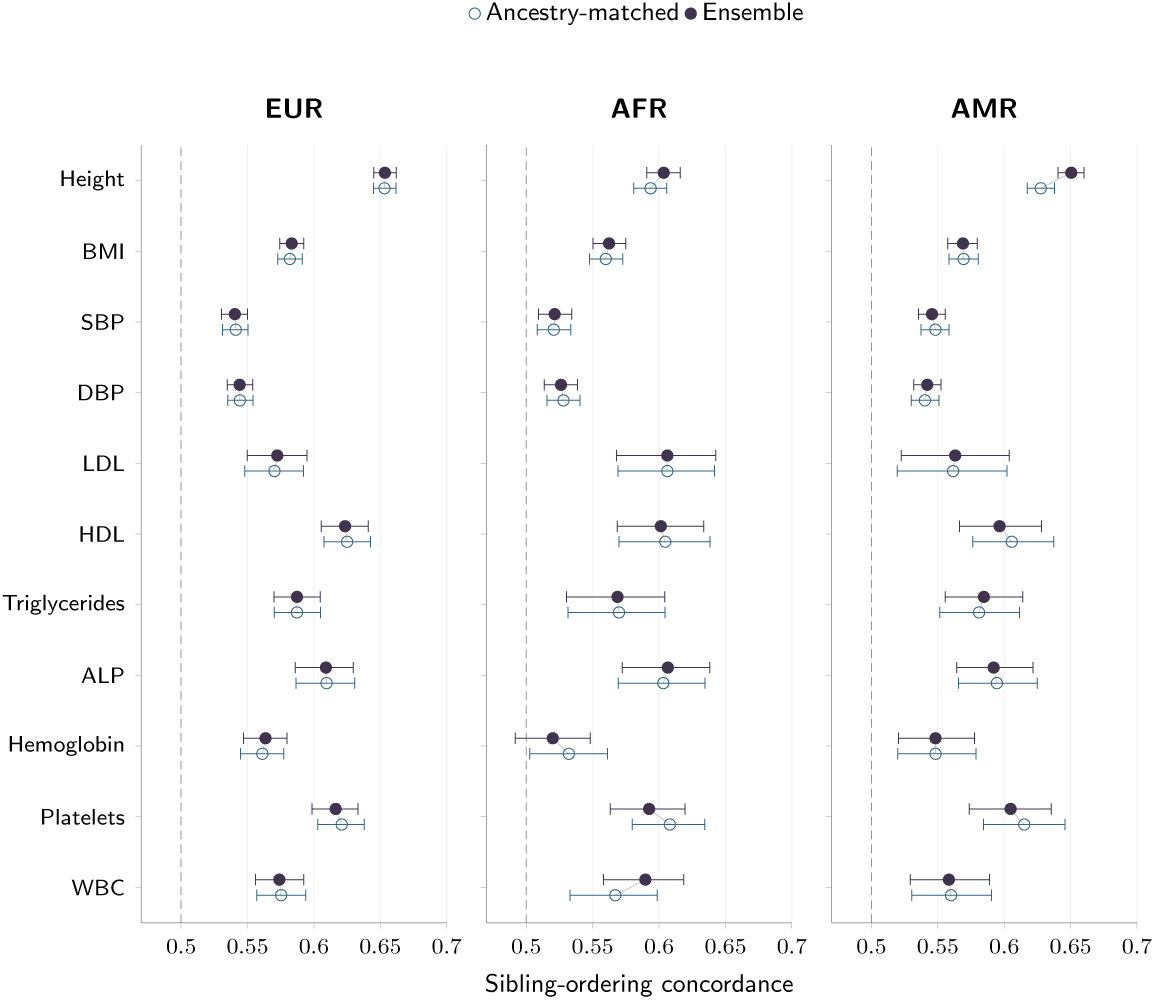
Within-family prediction across eleven quantitative traits. Open circles show ancestry-matched mv-SBayesRC scores and filled circles show mv-SBayesRC ensembles for height and the ten quantitative benchmark traits. Points indicate sibling-ordering concordance and bars are nominal 95% percentile intervals from whole-family resampling, conditional on the fitted scores. Concordance compares score ordering with the age-adjusted, within-sex rank-normalized phenotype, weighting families by their contributing sibling pairs and assigning half credit to ties. The dashed line marks chance ordering (0.5). Both scoring modes use the same eligible families within each trait–ancestry cell; counts are reported in Supplementary Table S16. Paired ensemble-minus-ancestry-matched differences appear in Supplementary Figure S6. Cross-method comparisons for height and T2D appear in Supplementary Table S19.

**Figure S5:**
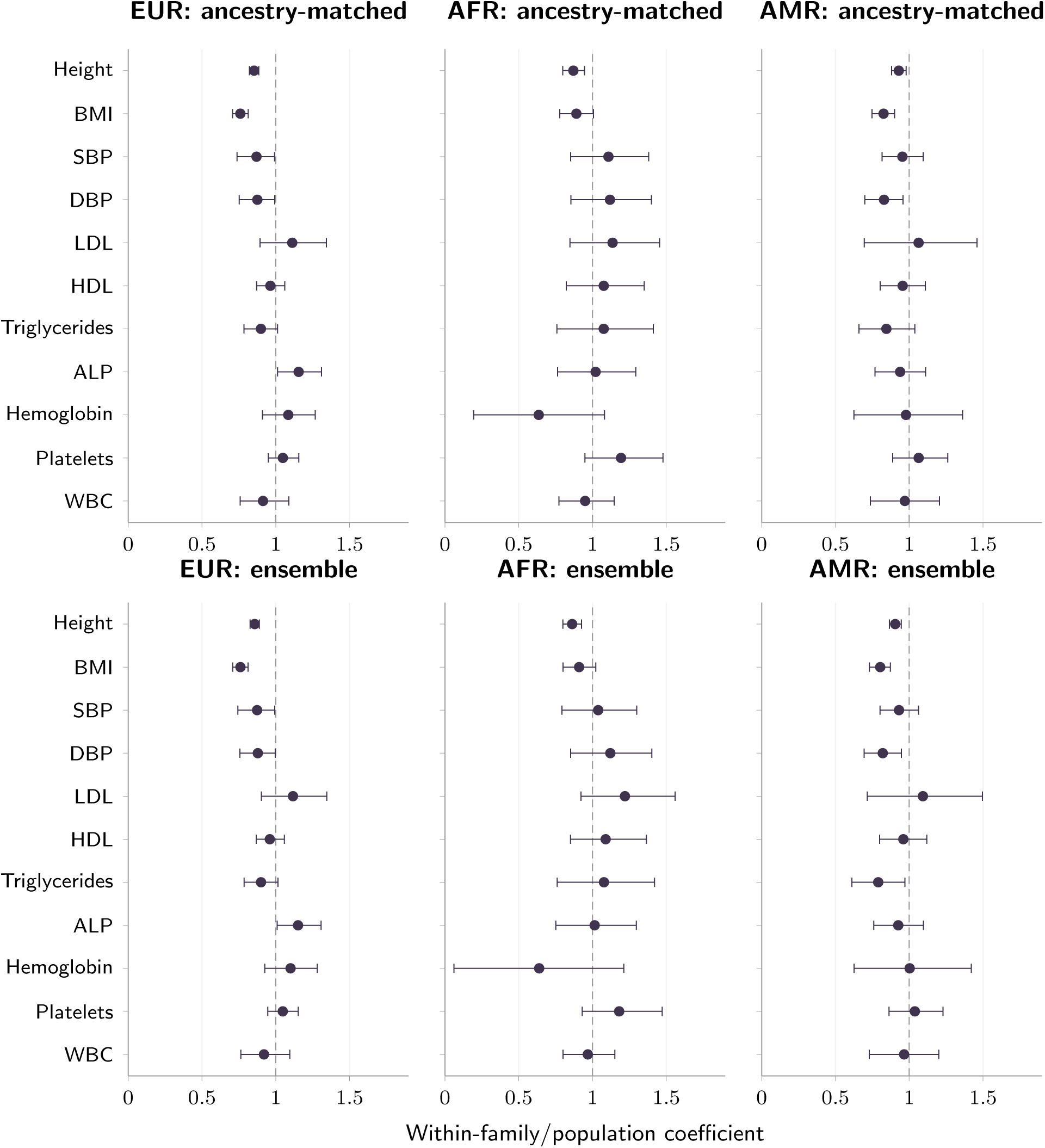
Within-family associations relative to population associations. Points show the ratio *β*_within_*/β*_pop_ for height and the ten quantitative benchmark traits. Bars are nominal 95% percentile intervals from whole-family resampling, conditional on the fitted scores. The top row uses ancestry-matched mv-SBayesRC scores and the bottom row uses mv-SBayesRC ensembles, with the same family cohorts between scoring modes. Coefficients are estimated in common score units within each analysis. The ratio quantifies the change in association magnitude: values below one indicate a smaller within-family coefficient, and the reference line marks equal coefficients. Numerical estimates are reported in Supplementary Table S17.

**Figure S6:**
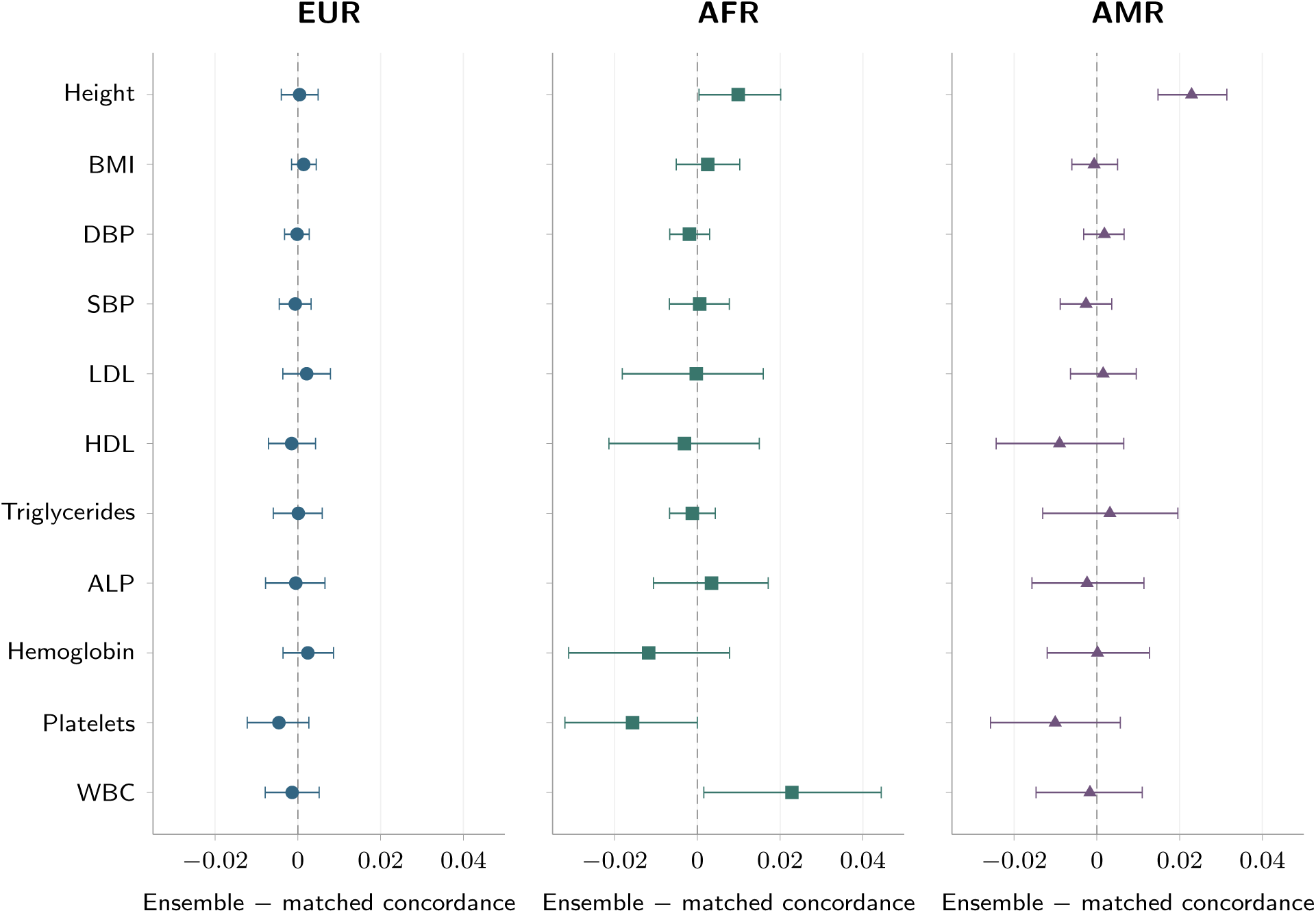
Within-family ordering gains from score combination. Points show bootstrap-mean ensemble-minus-ancestry-matched differences in mv-SBayesRC sibling-ordering concordance for height and the ten quantitative benchmark traits in EUR, AFR, and AMR. Positive values favor the ensemble. Bars are nominal 95% percentile intervals from 2,000 common family-level resamples, conditional on the fitted scores. Intervals lie above zero for height in AFR and AMR and white blood cell count in AFR; the other 30 intervals include or touch zero. Supplementary Table S18 reports family counts and original-sample differences using the reverse sign convention (ancestry-matched minus ensemble). BMI, body mass index; DBP/SBP, diastolic/systolic blood pressure; LDL/HDL, low-/high-density lipoprotein cholesterol; ALP, alkaline phosphatase; WBC, white blood cell count.

### B.6 Prediction across the 19-endpoint benchmark

Figures S7–S12 compare all available predictor configurations across the 19 benchmark endpoints. Supplementary Table S1 defines the outputs and replacement predictors.

**Figure S7:**
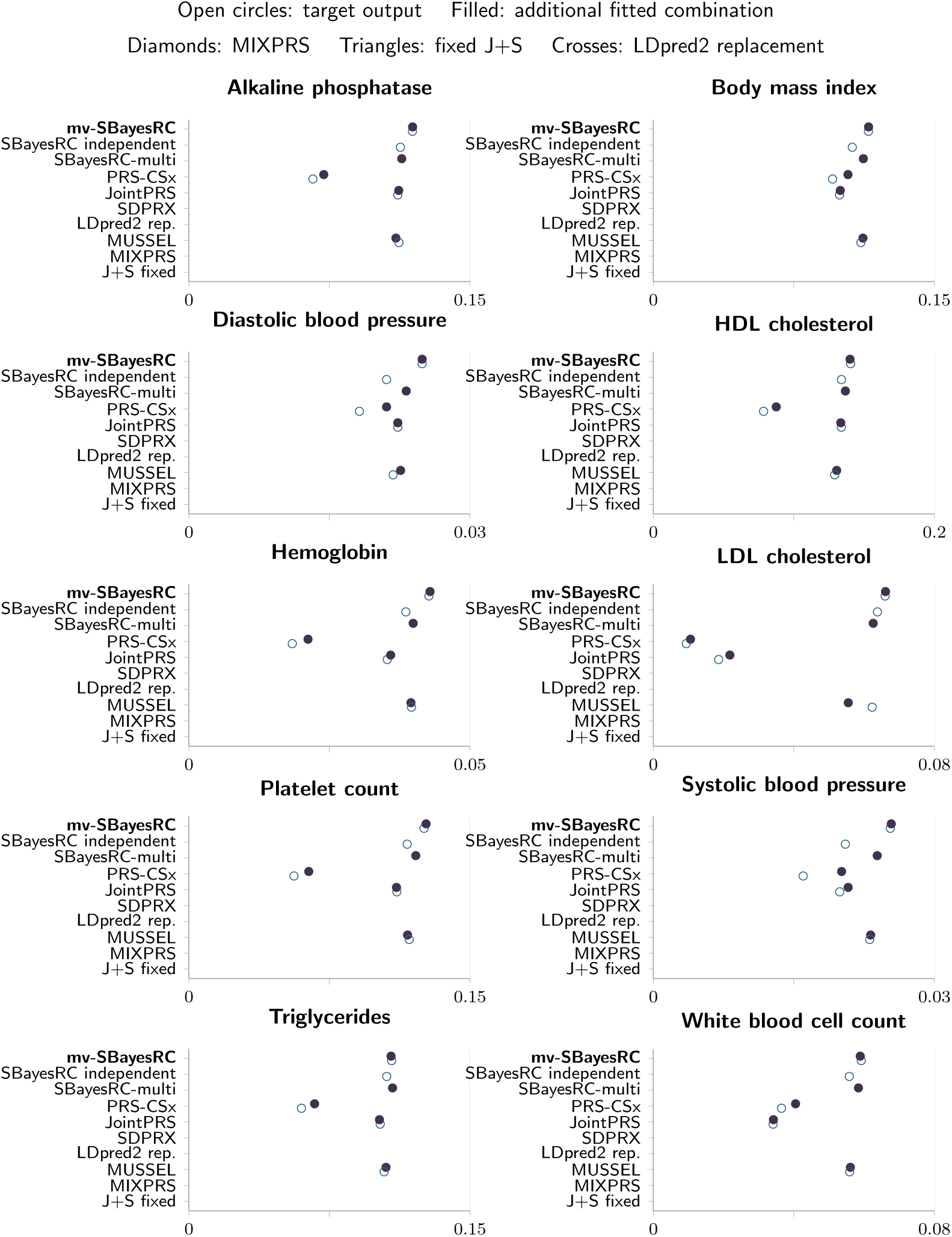
EUR prediction across ten quantitative traits. Points show original-sample incremental explained variance (Δ*R*^2^) on trait-specific scales; symbols distinguish predictor configurations as shown in the legend. SBayesRC independent denotes the ancestry-matched independent score; SBayesRC-multi denotes its calibration-trained ensemble. The MUSSEL combination uses available MUSSEL and LDpred2 scores with ordinary least squares. Blank entries indicate unavailable outputs. Marginal 95% intervals are reported in Supplementary Tables S2 and S5.

**Figure S8:**
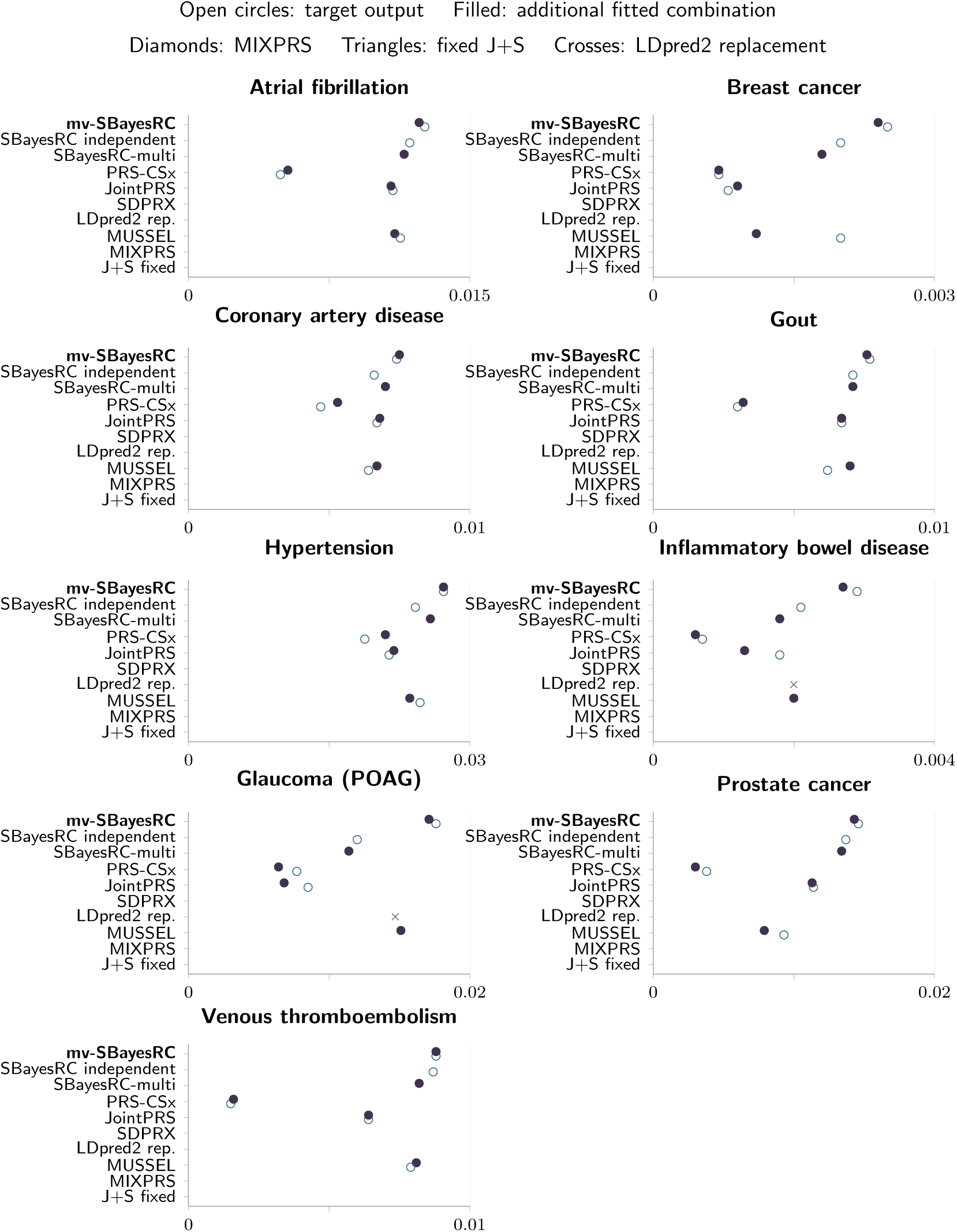
EUR prediction across nine disease endpoints. Points show original-sample observed-scale incremental explained variance, Δ*R*^2^, on trait-specific scales. Open circles indicate ancestry-matched or native target outputs; filled circles indicate calibration-trained regression combinations. SBayesRC independent and SBayesRC-multi denote the independently fitted ancestry-matched score and its ensemble, respectively. The MUSSEL combination uses available MUSSEL and LDpred2 scores with logistic regression; crosses identify LDpred2 replacements for unavailable native MUSSEL outputs. Blank entries indicate unavailable outputs. Marginal 95% intervals are reported in Supplementary Tables S2 and S5.

**Figure S9:**
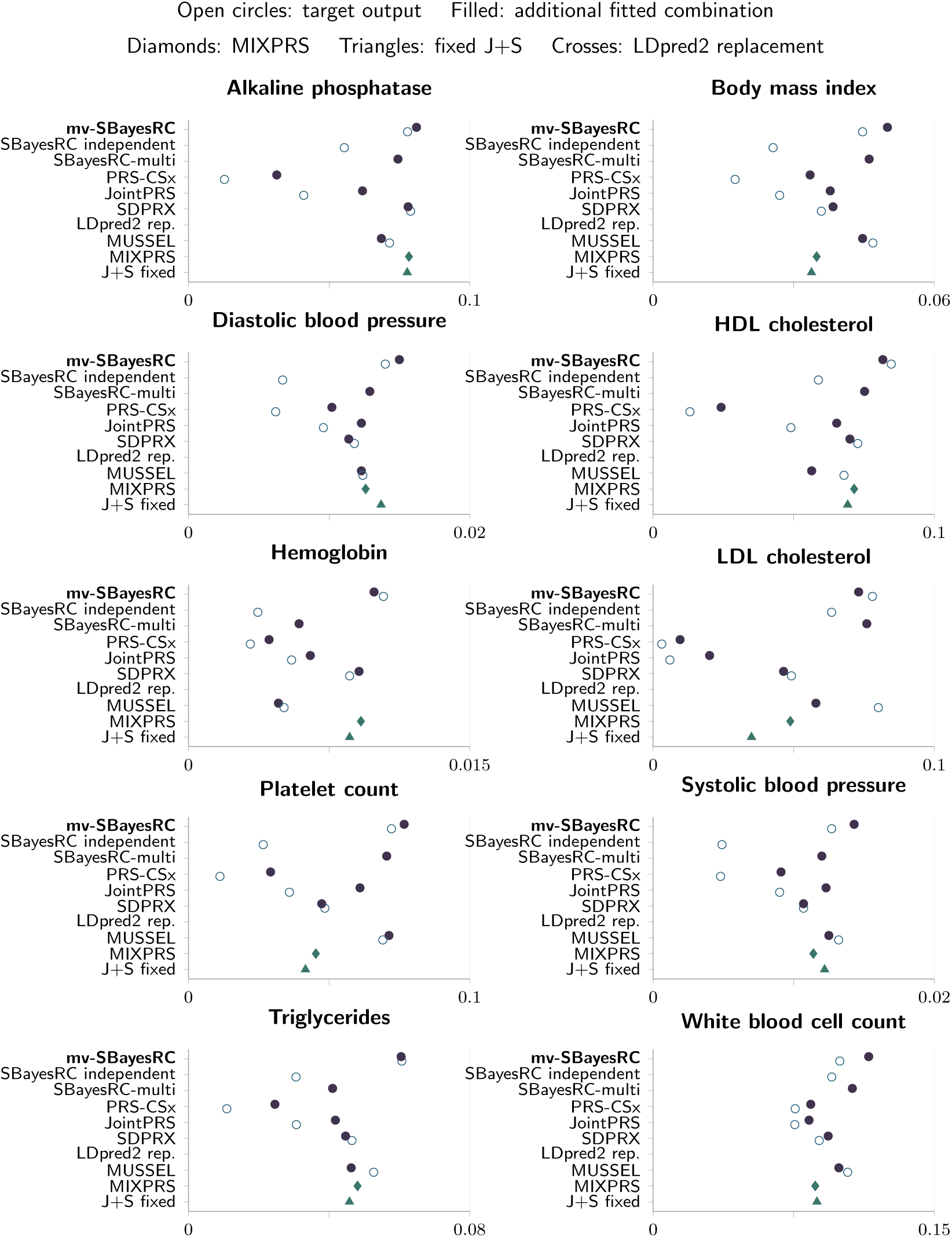
AFR prediction across ten quantitative traits. Points show original-sample incremental explained variance, Δ*R*^2^, on trait-specific scales. Open circles indicate ancestry-matched or native target outputs; filled circles indicate calibration-trained regression combinations. SBayesRC independent and SBayesRC-multi denote the independently fitted ancestry-matched score and its ensemble, respectively. The MUSSEL combination uses available MUSSEL and LDpred2 scores with ordinary least squares; crosses identify LDpred2 replacements for unavailable native MUSSEL outputs. Diamonds show MIXPRS fission; triangles show fixed-weight JointPRS+SDPRX. Blank entries indicate unavailable outputs. Marginal 95% intervals are reported in Supplementary Tables S3 and S6.

**Figure S10:**
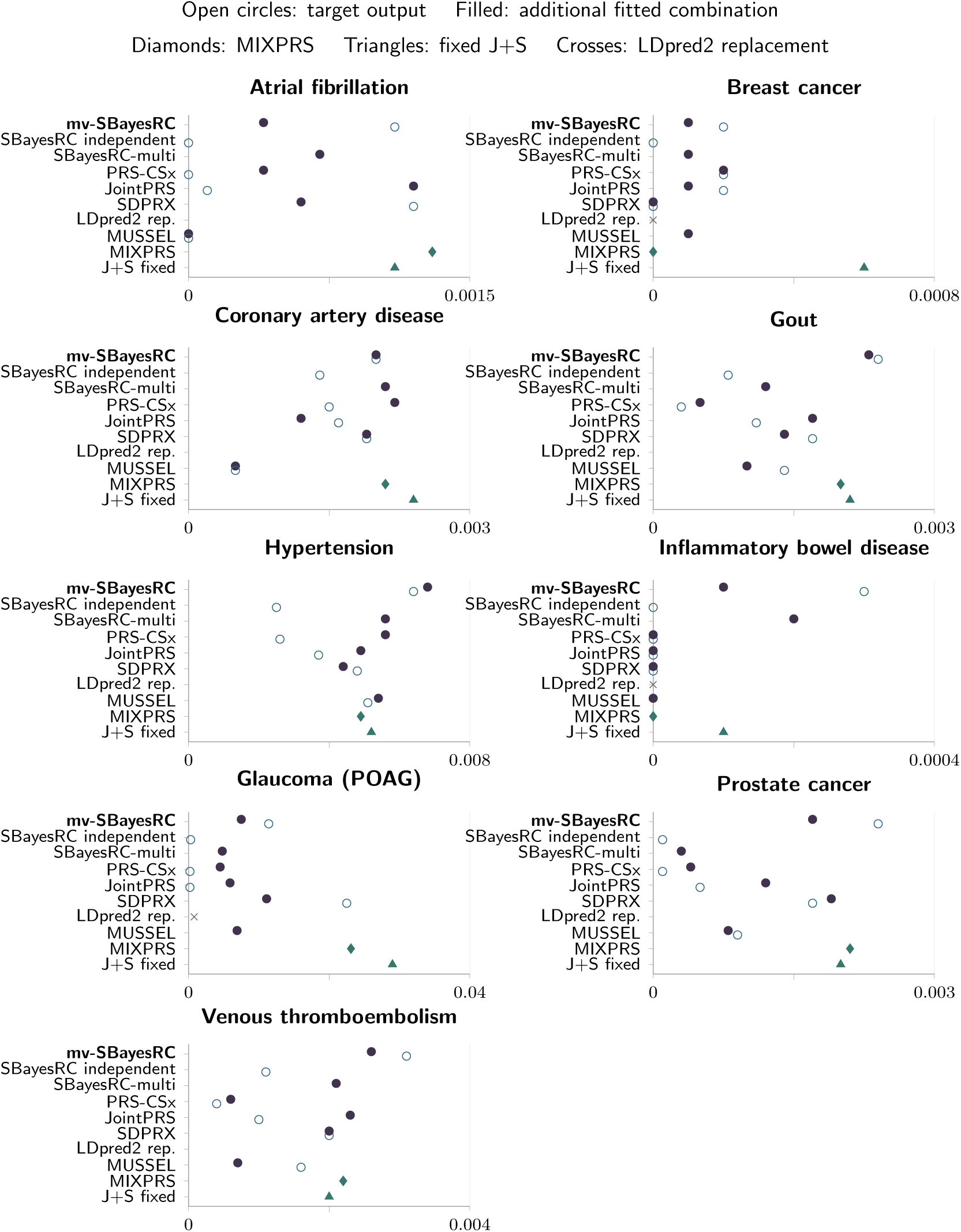
AFR prediction across nine disease endpoints. Points show original-sample observed-scale incremental explained variance, Δ*R*^2^, on trait-specific scales. Open circles indicate ancestry-matched or native target outputs; filled circles indicate calibration-trained regression combinations. SBayesRC independent and SBayesRC-multi denote the independently fitted ancestry-matched score and its ensemble, respectively. The MUSSEL combination uses available MUSSEL and LDpred2 scores with logistic regression; crosses identify LDpred2 replacements for unavailable native MUSSEL outputs. Diamonds show MIXPRS fission; triangles show fixed-weight JointPRS+SDPRX. Blank entries indicate unavailable outputs. Marginal 95% intervals are reported in Supplementary Tables S3 and S6.

**Figure S11:**
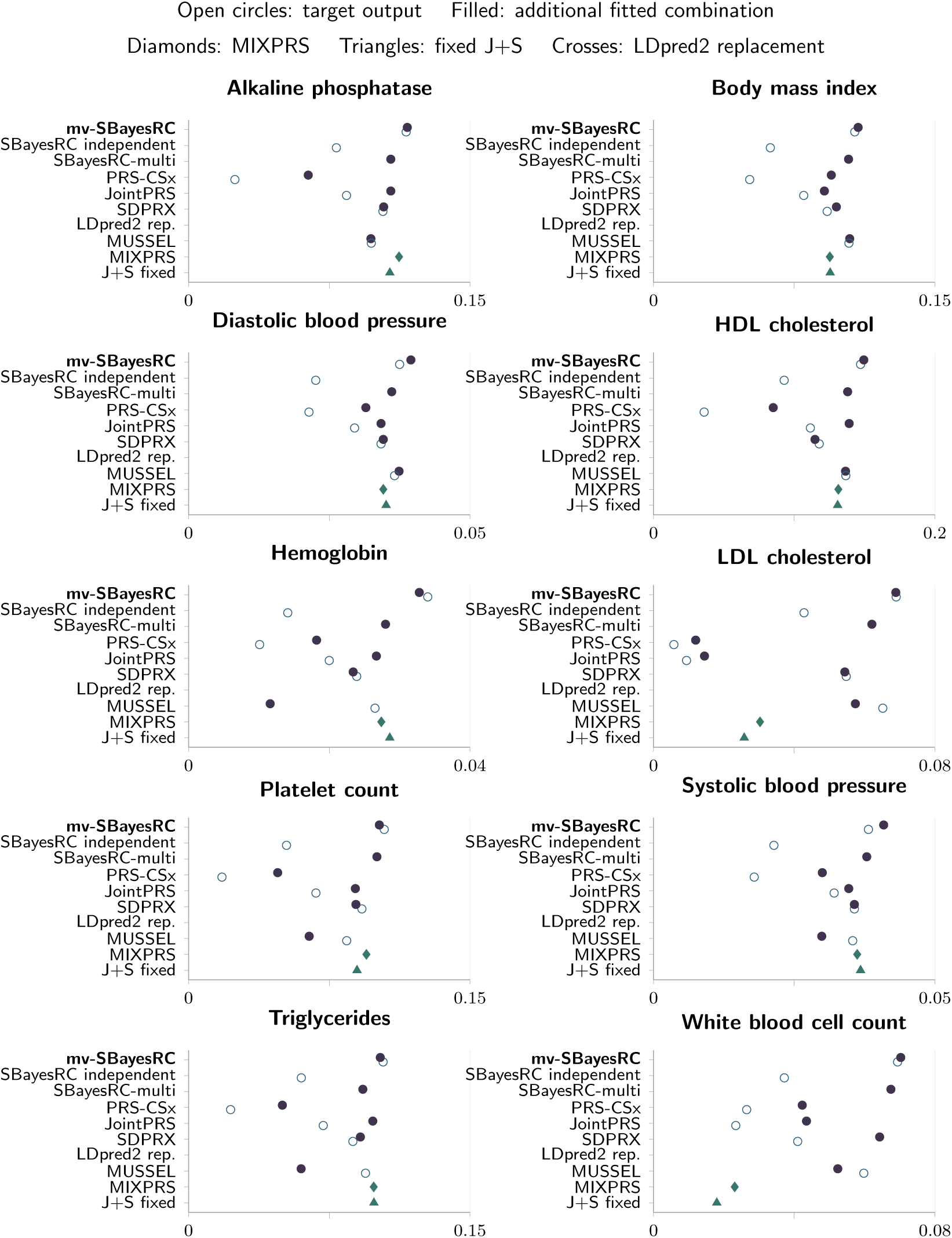
AMR prediction across ten quantitative traits. Points show original-sample incremental explained variance, Δ*R*^2^, on trait-specific scales. Open circles indicate ancestry-matched or native target outputs; filled circles indicate calibration-trained regression combinations. SBayesRC independent and SBayesRC-multi denote the independently fitted ancestry-matched score and its ensemble, respectively. The MUSSEL combination uses available MUSSEL and LDpred2 scores with ordinary least squares; crosses identify LDpred2 replacements for unavailable native MUSSEL outputs. Diamonds show MIXPRS fission; triangles show fixed-weight JointPRS+SDPRX. Blank entries indicate unavailable outputs. Marginal 95% intervals are reported in Supplementary Tables S4 and S7.

**Figure S12:**
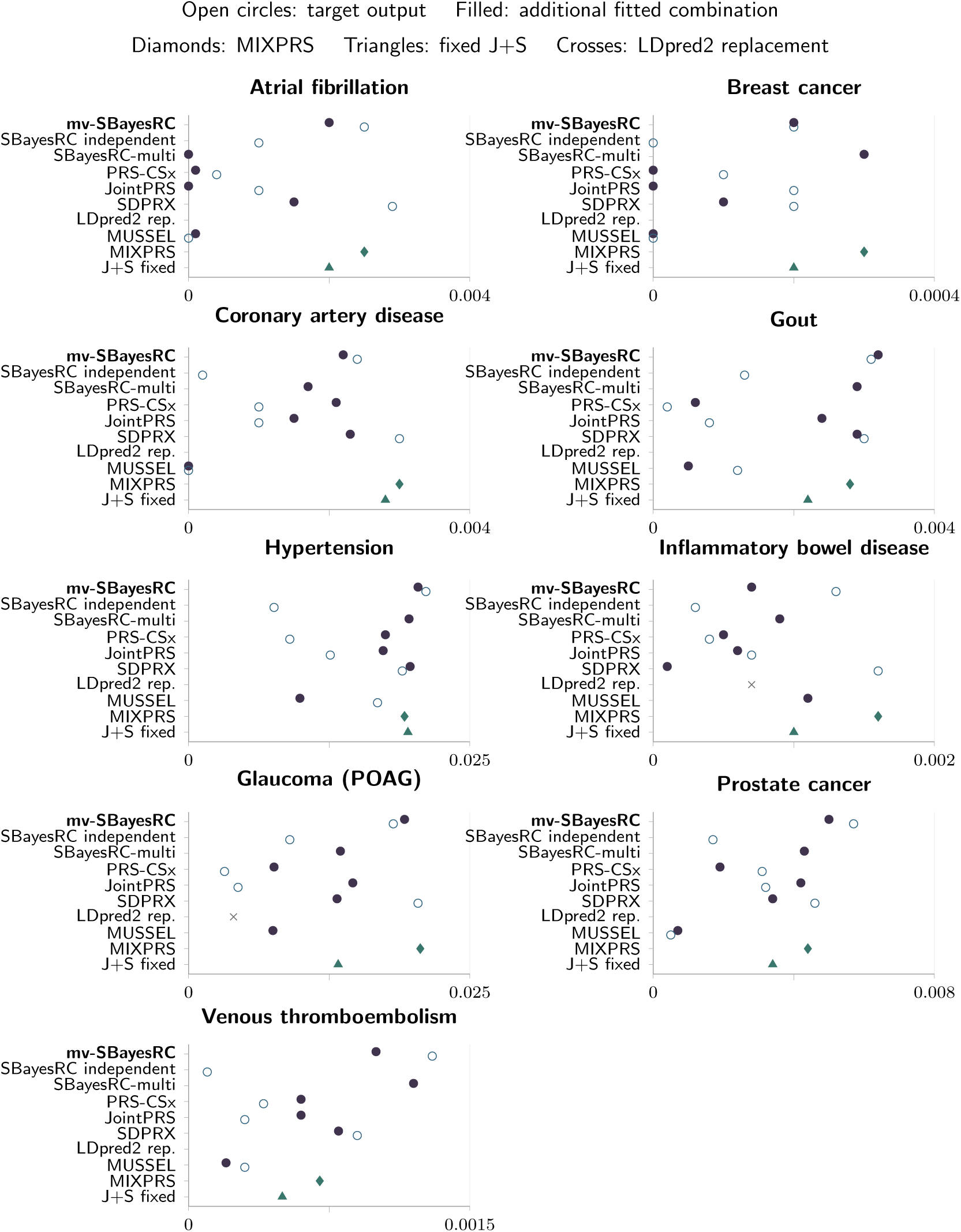
AMR prediction across nine disease endpoints. Points show original-sample observed-scale incremental explained variance, Δ*R*^2^, on trait-specific scales. Open circles indicate ancestry-matched or native target outputs; filled circles indicate calibration-trained regression combinations. SBayesRC independent and SBayesRC-multi denote the independently fitted ancestry-matched score and its ensemble, respectively. The MUSSEL combination uses available MUSSEL and LDpred2 scores with logistic regression; crosses identify LDpred2 replacements for unavailable native MUSSEL outputs. Diamonds show MIXPRS fission; triangles show fixed-weight JointPRS+SDPRX. Blank entries indicate unavailable outputs. Marginal 95% intervals are reported in Supplementary Tables S4 and S7.

## C Supplementary tables

The benchmark tables report observed-scale incremental explained variance, Δ*R*^2^, and nominal 95% intervals for ten quantitative traits and nine disease endpoints. Ancestry-matched or native target outputs, regression combinations, and summary-statistic fusion are identified separately. Marginal intervals resample calibration and evaluation families, refitting regression combinations where applicable; paired method contrasts use common evaluation-family resamples with fitted predictors held fixed. Blank entries indicate unavailable outputs.

**Table S1:**
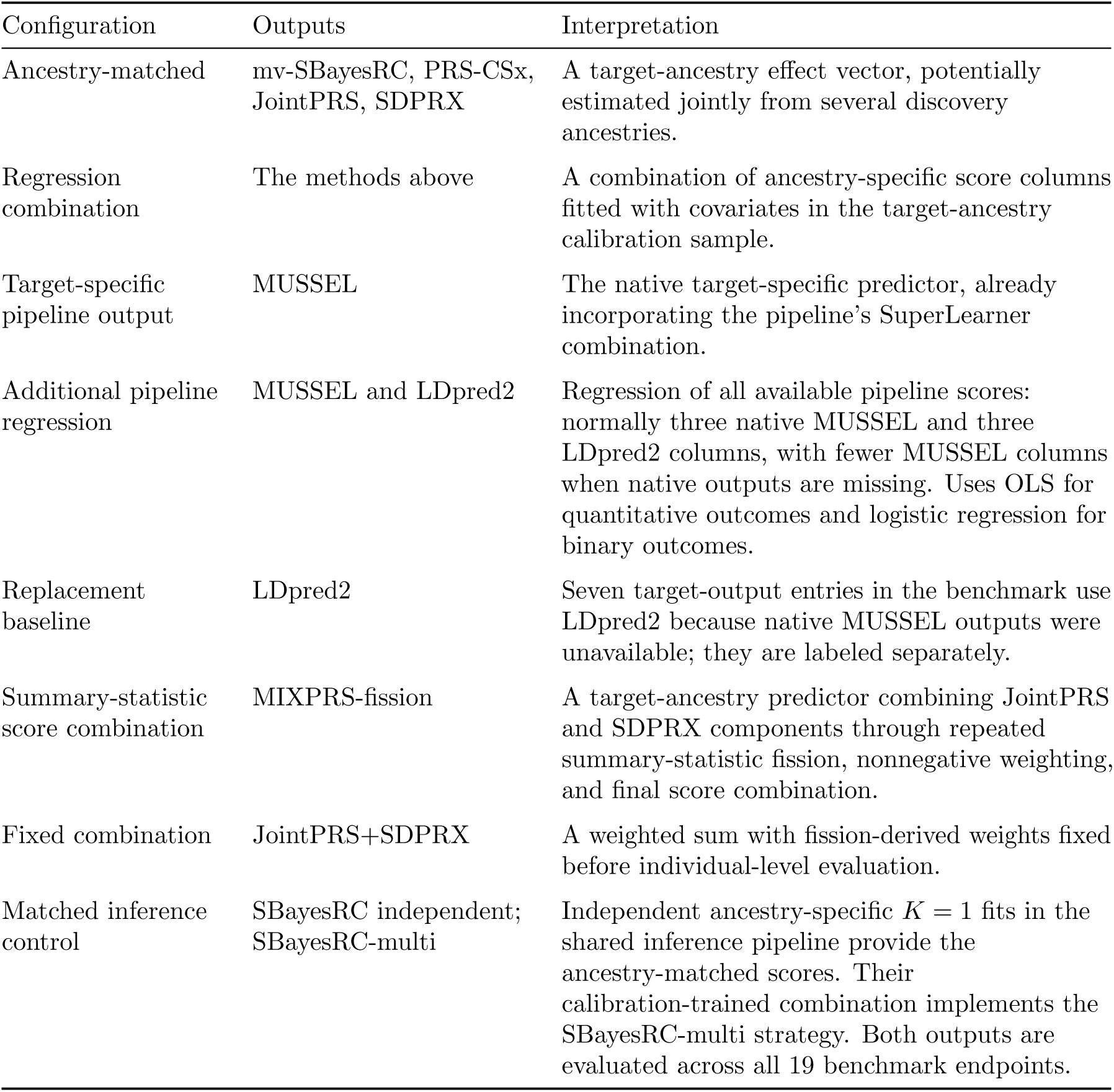
Prediction configurations evaluated across the 19 benchmark endpoints. Outputs differ in how they use ancestry-specific effects and combine scores. mv-SBayesRC, independent SBayesRC, PRS-CSx, JointPRS, and the MUSSEL pipeline were evaluated in EUR, AFR, and AMR; SDPRX, MIXPRS, and the fixed JointPRS+SDPRX reference were evaluated in AFR and AMR. The seven LDpred2 replacements comprise inflammatory bowel disease and glaucoma in all three ancestries, plus AFR breast cancer. The separately exported LDpred2 baseline uses bootstrap-mean centers and evaluation-only resampling with fixed combination coefficients. Methods and Supplementary Methods specify the component scores and fallback procedure.

| Configuration | Outputs | Interpretation |
|---|---|---|
| Ancestry-matched | mv-SBayesRC, PRS-CSx, JointPRS, SDPRX | A target-ancestry effect vector, potentially estimated jointly from several discovery ancestries. |
| Regression combination | The methods above | A combination of ancestry-specific score columns fitted with covariates in the target-ancestry calibration sample. |
| Target-specific pipeline output | MUSSEL | The native target-specific predictor, already incorporating the pipeline’s SuperLearner combination. |
| Additional pipeline regression | MUSSEL and LDpred2 | Regression of all available pipeline scores: normally three native MUSSEL and three LDpred2 columns, with fewer MUSSEL columns when native outputs are missing. Uses OLS for quantitative outcomes and logistic regression for binary outcomes. |
| Replacement baseline | LDpred2 | Seven target-output entries in the benchmark use LDpred2 because native MUSSEL outputs were unavailable; they are labeled separately. |
| Summary-statistic score combination | MIXPRS-fission | A target-ancestry predictor combining JointPRS and SDPRX components through repeated summary-statistic fission, nonnegative weighting, and final score combination. |
| Fixed combination | JointPRS+SDPRX | A weighted sum with fission-derived weights fixed before individual-level evaluation. |
| Matched inference control | SBayesRC independent; SBayesRC-multi | Independent ancestry-specific *K* = 1 fits in the shared inference pipeline provide the ancestry-matched scores. Their calibration-trained combination implements the SBayesRC-multi strategy. Both outputs are evaluated across all 19 benchmark endpoints. |

**Table S2:** EUR ancestry-matched and native target outputs.

| Trait | mv-SBayesRC | SBayesRC<br>independent | PRS-CSx | JointPRS | MUSSEL<br>target | LDpred2<br>replacement |
|---|---|---|---|---|---|---|
| af | 0.0126<br>[0.0107,0.0148] | 0.0118<br>[0.0099,0.0138] | 0.0049<br>[0.0037,0.0063] | 0.0109<br>[0.0091,0.0129] | 0.0113<br>[0.0094,0.0134] | — |
| alp | 0.1193<br>[0.1107,0.1284] | 0.1129<br>[0.1046,0.1219] | 0.0662<br>[0.0595,0.0731] | 0.1115<br>[0.1030,0.1205] | 0.1121<br>[0.1039,0.1213] | — |
| bmi | 0.1148<br>[0.1100,0.1191] | 0.1062<br>[0.1016,0.1104] | 0.0957<br>[0.0913,0.0999] | 0.0994<br>[0.0951,0.1036] | 0.1108<br>[0.1062,0.1151] | — |
| breast | 0.0025<br>[0.0015,0.0037] | 0.0020<br>[0.0011,0.0032] | 0.0007<br>[0.0002,0.0015] | 0.0008<br>[0.0003,0.0016] | 0.0020<br>[0.0011,0.0031] | — |
| cad | 0.0074<br>[0.0060,0.0090] | 0.0066<br>[0.0053,0.0080] | 0.0047<br>[0.0035,0.0059] | 0.0067<br>[0.0054,0.0081] | 0.0064<br>[0.0051,0.0079] | — |
| dbp | 0.0249<br>[0.0225,0.0274] | 0.0211<br>[0.0189,0.0235] | 0.0182<br>[0.0162,0.0205] | 0.0223<br>[0.0201,0.0246] | 0.0218<br>[0.0196,0.0242] | — |
| gout | 0.0077<br>[0.0062,0.0092] | 0.0071<br>[0.0057,0.0086] | 0.0030<br>[0.0022,0.0040] | 0.0067<br>[0.0053,0.0082] | 0.0062<br>[0.0049,0.0077] | — |
| hdl | 0.1404<br>[0.1320,0.1491] | 0.1339<br>[0.1258,0.1426] | 0.0785<br>[0.0717,0.0855] | 0.1338<br>[0.1260,0.1419] | 0.1291<br>[0.1215,0.1372] | — |
| hgb | 0.0427<br>[0.0383,0.0474] | 0.0386<br>[0.0344,0.0430] | 0.0184<br>[0.0155,0.0216] | 0.0353<br>[0.0313,0.0396] | 0.0396<br>[0.0353,0.0440] | — |
| htn | 0.0272<br>[0.0246,0.0299] | 0.0242<br>[0.0218,0.0267] | 0.0188<br>[0.0167,0.0210] | 0.0214<br>[0.0192,0.0238] | 0.0247<br>[0.0223,0.0273] | — |
| ibd | 0.0029<br>[0.0021,0.0039] | 0.0021<br>[0.0015,0.0029] | 0.0007<br>[0.0003,0.0013] | 0.0018<br>[0.0012,0.0026] | — | 0.0020<br>[0.0014,0.0029] |
| ldl | 0.0660<br>[0.0590,0.0731] | 0.0638<br>[0.0570,0.0707] | 0.0094<br>[0.0068,0.0123] | 0.0186<br>[0.0148,0.0228] | 0.0623<br>[0.0555,0.0692] | — |
| plt | 0.1255<br>[0.1175,0.1334] | 0.1165<br>[0.1089,0.1243] | 0.0561<br>[0.0505,0.0617] | 0.1110<br>[0.1036,0.1184] | 0.1176<br>[0.1099,0.1253] | — |
| poag | 0.0176<br>[0.0114,0.0248] | 0.0120<br>[0.0070,0.0183] | 0.0077<br>[0.0038,0.0130] | 0.0085<br>[0.0044,0.0137] | — | 0.0147<br>[0.0091,0.0217] |
| prostate | 0.0146<br>[0.0116,0.0180] | 0.0137<br>[0.0108,0.0171] | 0.0038<br>[0.0024,0.0057] | 0.0114<br>[0.0088,0.0144] | 0.0093<br>[0.0068,0.0119] | — |
| sbp | 0.0253<br>[0.0229,0.0277] | 0.0205<br>[0.0184,0.0227] | 0.0160<br>[0.0141,0.0179] | 0.0199<br>[0.0179,0.0221] | 0.0231<br>[0.0209,0.0253] | — |
| tg | 0.1082<br>[0.1008,0.1155] | 0.1056<br>[0.0985,0.1125] | 0.0601<br>[0.0547,0.0662] | 0.1021<br>[0.0953,0.1093] | 0.1042<br>[0.0972,0.1114] | — |
| vte | 0.0088<br>[0.0069,0.0107] | 0.0087<br>[0.0068,0.0106] | 0.0015<br>[0.0009,0.0023] | 0.0064<br>[0.0049,0.0081] | 0.0079<br>[0.0062,0.0097] | — |
| wbc | 0.0592<br>[0.0536,0.0652] | 0.0558<br>[0.0503,0.0618] | 0.0365<br>[0.0318,0.0414] | 0.0341<br>[0.0297,0.0391] | 0.0559<br>[0.0505,0.0618] | — |

Entries show incremental *R*<sup>2</sup> and nominal marginal 95% intervals for the 19-endpoint benchmark. Native MUSSEL outputs and LDpred2 replacements occupy separate columns. Dashes denote unavailable outputs. Native MUSSEL uses SuperLearner, and MIXPRS combines components through summary-statistic fission (Table S1).

**Table S3:** AFR ancestry-matched and native target outputs.

| Trait | mv-SBayesRC | SBayesRC<br>independent | PRS-CSx | JointPRS | SDPRX | MUSSEL<br>target | LDpred2<br>replacement | MIXPRS |
|---|---|---|---|---|---|---|---|---|
| af | 0.0011<br>[0.0002,0.0026] | 0.0000<br>[0.0000,0.0004] | 0.0000<br>[0.0000,0.0004] | 0.0001<br>[0.0000,0.0008] | 0.0012<br>[0.0003,0.0027] | 0.0000<br>[0.0000,0.0004] | — | 0.0013<br>[0.0003,0.0027] |
| alp | 0.0779<br>[0.0641,0.0925] | 0.0554<br>[0.0431,0.0684] | 0.0128<br>[0.0072,0.0199] | 0.0410<br>[0.0311,0.0523] | 0.0790<br>[0.0655,0.0941] | 0.0715<br>[0.0587,0.0856] | — | 0.0784<br>[0.0646,0.0931] |
| bmi | 0.0447<br>[0.0392,0.0504] | 0.0256<br>[0.0214,0.0301] | 0.0175<br>[0.0141,0.0213] | 0.0270<br>[0.0228,0.0317] | 0.0359<br>[0.0309,0.0410] | 0.0469<br>[0.0415,0.0526] | — | 0.0349<br>[0.0300,0.0401] |
| breast | 0.0002<br>[0.0000,0.0014] | 0.0000<br>[0.0000,0.0007] | 0.0002<br>[0.0000,0.0014] | 0.0002<br>[0.0000,0.0012] | 0.0000<br>[0.0000,0.0006] | — | 0.0000<br>[0.0000,0.0006] | 0.0000<br>[0.0000,0.0007] |
| cad | 0.0020<br>[0.0009,0.0038] | 0.0014<br>[0.0005,0.0030] | 0.0015<br>[0.0005,0.0031] | 0.0016<br>[0.0006,0.0033] | 0.0019<br>[0.0008,0.0036] | 0.0005<br>[0.0000,0.0014] | — | 0.0021<br>[0.0009,0.0039] |
| dbp | 0.0140<br>[0.0110,0.0174] | 0.0067<br>[0.0047,0.0092] | 0.0062<br>[0.0042,0.0084] | 0.0096<br>[0.0071,0.0123] | 0.0118<br>[0.0088,0.0148] | 0.0124<br>[0.0095,0.0155] | — | 0.0126<br>[0.0096,0.0157] |
| gout | 0.0024<br>[0.0011,0.0042] | 0.0008<br>[0.0002,0.0018] | 0.0003<br>[0.0000,0.0011] | 0.0011<br>[0.0003,0.0024] | 0.0017<br>[0.0007,0.0031] | 0.0014<br>[0.0005,0.0028] | — | 0.0020<br>[0.0009,0.0037] |
| hdl | 0.0847<br>[0.0705,0.0989] | 0.0588<br>[0.0463,0.0724] | 0.0131<br>[0.0076,0.0201] | 0.0490<br>[0.0382,0.0611] | 0.0728<br>[0.0596,0.0870] | 0.0679<br>[0.0550,0.0818] | — | 0.0715<br>[0.0584,0.0857] |
| hgb | 0.0104<br>[0.0062,0.0156] | 0.0037<br>[0.0014,0.0070] | 0.0033<br>[0.0011,0.0064] | 0.0055<br>[0.0026,0.0096] | 0.0086<br>[0.0048,0.0133] | 0.0051<br>[0.0023,0.0089] | — | 0.0092<br>[0.0052,0.0141] |
| htn | 0.0064<br>[0.0043,0.0091] | 0.0025<br>[0.0012,0.0042] | 0.0026<br>[0.0013,0.0044] | 0.0037<br>[0.0021,0.0059] | 0.0048<br>[0.0029,0.0071] | 0.0051<br>[0.0032,0.0077] | — | 0.0049<br>[0.0030,0.0073] |
| ibd | 0.0003<br>[0.0000,0.0012] | 0.0000<br>[0.0000,0.0004] | 0.0000<br>[0.0000,0.0004] | 0.0000<br>[0.0000,0.0004] | 0.0000<br>[0.0000,0.0004] | — | 0.0000<br>[0.0000,0.0003] | 0.0000<br>[0.0000,0.0004] |
| ldl | 0.0780<br>[0.0623,0.0939] | 0.0635<br>[0.0495,0.0783] | 0.0031<br>[0.0005,0.0079] | 0.0060<br>[0.0022,0.0118] | 0.0492<br>[0.0363,0.0630] | 0.0801<br>[0.0640,0.0963] | — | 0.0488<br>[0.0366,0.0619] |
| plt | 0.0722<br>[0.0592,0.0852] | 0.0266<br>[0.0187,0.0349] | 0.0112<br>[0.0064,0.0171] | 0.0359<br>[0.0270,0.0454] | 0.0485<br>[0.0378,0.0591] | 0.0691<br>[0.0563,0.0821] | — | 0.0453<br>[0.0352,0.0559] |
| poag | 0.0114<br>[0.0022,0.0273] | 0.0003<br>[0.0000,0.0058] | 0.0002<br>[0.0000,0.0052] | 0.0002<br>[0.0000,0.0053] | 0.0225<br>[0.0087,0.0424] | — | 0.0008<br>[0.0000,0.0068] | 0.0231<br>[0.0092,0.0431] |
| prostate | 0.0024<br>[0.0006,0.0057] | 0.0001<br>[0.0000,0.0011] | 0.0001<br>[0.0000,0.0013] | 0.0005<br>[0.0000,0.0023] | 0.0017<br>[0.0003,0.0044] | 0.0009<br>[0.0000,0.0029] | — | 0.0021<br>[0.0004,0.0050] |
| sbp | 0.0127<br>[0.0098,0.0158] | 0.0049<br>[0.0031,0.0070] | 0.0048<br>[0.0031,0.0068] | 0.0090<br>[0.0065,0.0117] | 0.0107<br>[0.0081,0.0137] | 0.0132<br>[0.0102,0.0165] | — | 0.0114<br>[0.0087,0.0144] |
| tg | 0.0607<br>[0.0486,0.0735] | 0.0306<br>[0.0221,0.0405] | 0.0109<br>[0.0061,0.0170] | 0.0307<br>[0.0224,0.0405] | 0.0465<br>[0.0357,0.0581] | 0.0527<br>[0.0413,0.0643] | — | 0.0481<br>[0.0379,0.0597] |
| vte | 0.0031<br>[0.0014,0.0057] | 0.0011<br>[0.0003,0.0026] | 0.0004<br>[0.0000,0.0013] | 0.0010<br>[0.0002,0.0024] | 0.0020<br>[0.0007,0.0037] | 0.0016<br>[0.0005,0.0033] | — | 0.0022<br>[0.0009,0.0041] |
| wbc | 0.0996<br>[0.0860,0.1137] | 0.0953<br>[0.0816,0.1093] | 0.0758<br>[0.0636,0.0892] | 0.0756<br>[0.0637,0.0885] | 0.0886<br>[0.0753,0.1023] | 0.1038<br>[0.0900,0.1183] | — | 0.0865<br>[0.0738,0.0998] |

Entries show incremental *R*<sup>2</sup> and nominal marginal 95% intervals for the 19-endpoint benchmark. Native MUSSEL outputs and LDpred2 replacements occupy separate columns. Dashes denote unavailable outputs. Native MUSSEL uses SuperLearner, and MIXPRS combines components through summary-statistic fission (Table S1).

**Table S4:** AMR ancestry-matched and native target outputs.

| Trait | mv-SBayesRC | SBayesRC<br>independent | PRS-CSx | JointPRS | SDPRX | MUSSEL<br>target | LDpred2<br>replacement | MIXPRS |
|---|---|---|---|---|---|---|---|---|
| af | 0.0025<br>[0.0011,0.0045] | 0.0010<br>[0.0002,0.0024] | 0.0004<br>[0.0000,0.0016] | 0.0010<br>[0.0001,0.0024] | 0.0029<br>[0.0013,0.0051] | 0.0000<br>[0.0000,0.0005] | — | 0.0025<br>[0.0010,0.0046] |
| alp | 0.1160<br>[0.0993,0.1325] | 0.0788<br>[0.0656,0.0934] | 0.0247<br>[0.0174,0.0333] | 0.0842<br>[0.0698,0.0987] | 0.1036<br>[0.0877,0.1198] | 0.0974<br>[0.0827,0.1127] | — | 0.1122<br>[0.0957,0.1283] |
| bmi | 0.1073<br>[0.0991,0.1158] | 0.0623<br>[0.0558,0.0688] | 0.0513<br>[0.0454,0.0572] | 0.0801<br>[0.0731,0.0875] | 0.0926<br>[0.0851,0.1004] | 0.1042<br>[0.0964,0.1121] | — | 0.0940<br>[0.0864,0.1017] |
| breast | 0.0002<br>[0.0000,0.0011] | 0.0000<br>[0.0000,0.0007] | 0.0001<br>[0.0000,0.0008] | 0.0002<br>[0.0000,0.0011] | 0.0002<br>[0.0000,0.0011] | 0.0000<br>[0.0000,0.0006] | — | 0.0003<br>[0.0000,0.0014] |
| cad | 0.0024<br>[0.0010,0.0042] | 0.0002<br>[0.0000,0.0009] | 0.0010<br>[0.0002,0.0023] | 0.0010<br>[0.0002,0.0022] | 0.0030<br>[0.0014,0.0051] | 0.0000<br>[0.0000,0.0005] | — | 0.0030<br>[0.0013,0.0050] |
| dbp | 0.0375<br>[0.0328,0.0427] | 0.0226<br>[0.0188,0.0269] | 0.0214<br>[0.0175,0.0254] | 0.0295<br>[0.0251,0.0344] | 0.0342<br>[0.0296,0.0395] | 0.0366<br>[0.0317,0.0421] | — | 0.0346<br>[0.0299,0.0398] |
| gout | 0.0031<br>[0.0014,0.0054] | 0.0013<br>[0.0004,0.0028] | 0.0002<br>[0.0000,0.0010] | 0.0008<br>[0.0001,0.0019] | 0.0030<br>[0.0014,0.0054] | 0.0012<br>[0.0003,0.0027] | — | 0.0028<br>[0.0013,0.0050] |
| hdl | 0.1472<br>[0.1279,0.1659] | 0.0929<br>[0.0773,0.1087] | 0.0360<br>[0.0262,0.0473] | 0.1115<br>[0.0949,0.1289] | 0.1178<br>[0.1015,0.1350] | 0.1367<br>[0.1178,0.1547] | — | 0.1314<br>[0.1139,0.1491] |
| hgb | 0.0340<br>[0.0255,0.0432] | 0.0141<br>[0.0090,0.0205] | 0.0101<br>[0.0057,0.0152] | 0.0200<br>[0.0140,0.0277] | 0.0239<br>[0.0170,0.0321] | 0.0265<br>[0.0193,0.0349] | — | 0.0274<br>[0.0200,0.0359] |
| htn | 0.0211<br>[0.0171,0.0257] | 0.0076<br>[0.0052,0.0105] | 0.0090<br>[0.0062,0.0121] | 0.0126<br>[0.0094,0.0162] | 0.0190<br>[0.0151,0.0234] | 0.0168<br>[0.0131,0.0212] | — | 0.0192<br>[0.0153,0.0237] |
| ibd | 0.0013<br>[0.0003,0.0029] | 0.0003<br>[0.0000,0.0011] | 0.0004<br>[0.0000,0.0013] | 0.0007<br>[0.0001,0.0018] | 0.0016<br>[0.0005,0.0033] | — | 0.0007<br>[0.0001,0.0018] | 0.0016<br>[0.0005,0.0032] |
| ldl | 0.0690<br>[0.0533,0.0857] | 0.0428<br>[0.0293,0.0566] | 0.0058<br>[0.0017,0.0120] | 0.0094<br>[0.0042,0.0171] | 0.0548<br>[0.0403,0.0697] | 0.0652<br>[0.0493,0.0822] | — | 0.0303<br>[0.0200,0.0427] |
| plt | 0.1043<br>[0.0889,0.1206] | 0.0522<br>[0.0412,0.0639] | 0.0178<br>[0.0115,0.0255] | 0.0679<br>[0.0556,0.0816] | 0.0924<br>[0.0780,0.1083] | 0.0843<br>[0.0700,0.1002] | — | 0.0948<br>[0.0801,0.1106] |
| poag | 0.0182<br>[0.0060,0.0362] | 0.0090<br>[0.0011,0.0246] | 0.0032<br>[0.0000,0.0144] | 0.0044<br>[0.0000,0.0159] | 0.0204<br>[0.0070,0.0404] | — | 0.0040<br>[0.0001,0.0165] | 0.0206<br>[0.0072,0.0406] |
| prostate | 0.0057<br>[0.0022,0.0109] | 0.0017<br>[0.0002,0.0049] | 0.0031<br>[0.0008,0.0071] | 0.0032<br>[0.0009,0.0070] | 0.0046<br>[0.0016,0.0093] | 0.0005<br>[0.0000,0.0026] | — | 0.0044<br>[0.0015,0.0086] |
| sbp | 0.0382<br>[0.0332,0.0435] | 0.0214<br>[0.0177,0.0255] | 0.0179<br>[0.0143,0.0216] | 0.0321<br>[0.0275,0.0371] | 0.0357<br>[0.0311,0.0411] | 0.0354<br>[0.0306,0.0405] | — | 0.0362<br>[0.0315,0.0415] |
| tg | 0.1037<br>[0.0875,0.1201] | 0.0601<br>[0.0480,0.0739] | 0.0224<br>[0.0144,0.0316] | 0.0718<br>[0.0579,0.0860] | 0.0876<br>[0.0723,0.1043] | 0.0943<br>[0.0782,0.1101] | — | 0.0987<br>[0.0828,0.1157] |
| vte | 0.0013<br>[0.0003,0.0028] | 0.0001<br>[0.0000,0.0007] | 0.0004<br>[0.0000,0.0013] | 0.0003<br>[0.0000,0.0012] | 0.0009<br>[0.0001,0.0022] | 0.0003<br>[0.0000,0.0012] | — | 0.0007<br>[0.0001,0.0018] |
| wbc | 0.0694<br>[0.0564,0.0835] | 0.0372<br>[0.0276,0.0482] | 0.0265<br>[0.0185,0.0358] | 0.0234<br>[0.0156,0.0325] | 0.0410<br>[0.0307,0.0524] | 0.0598<br>[0.0481,0.0728] | — | 0.0231<br>[0.0152,0.0326] |

Entries show incremental *R*<sup>2</sup> and nominal marginal 95% intervals for the 19-endpoint benchmark. Native MUSSEL outputs and LDpred2 replacements occupy separate columns. Dashes denote unavailable outputs. Native MUSSEL uses SuperLearner, and MIXPRS combines components through summary-statistic fission (Table S1).

**Table S5:** EUR regression combinations and fixed-weight references.

| Trait | mv-SBayesRC | SBayesRC-multi | PRS-CSx | JointPRS | MUSSEL<br>+ regression |
|---|---|---|---|---|---|
| af | 0.0123<br>[0.0104,0.0145] | 0.0115<br>[0.0096,0.0135] | 0.0053<br>[0.0039,0.0066] | 0.0108<br>[0.0087,0.0128] | 0.0110<br>[0.0086,0.0129] |
| alp | 0.1194<br>[0.1109,0.1285] | 0.1136<br>[0.1052,0.1225] | 0.0720<br>[0.0641,0.0790] | 0.1120<br>[0.1029,0.1203] | 0.1105<br>[0.1001,0.1192] |
| bmi | 0.1149<br>[0.1102,0.1193] | 0.1121<br>[0.1075,0.1164] | 0.1039<br>[0.0993,0.1082] | 0.0998<br>[0.0951,0.1039] | 0.1119<br>[0.1068,0.1160] |
| breast | 0.0024<br>[0.0014,0.0036] | 0.0018<br>[0.0010,0.0029] | 0.0007<br>[0.0001,0.0014] | 0.0009<br>[0.0000,0.0014] | 0.0011<br>[0.0002,0.0022] |
| cad | 0.0075<br>[0.0061,0.0091] | 0.0070<br>[0.0057,0.0084] | 0.0053<br>[0.0040,0.0065] | 0.0068<br>[0.0053,0.0082] | 0.0067<br>[0.0050,0.0080] |
| dbp | 0.0249<br>[0.0226,0.0275] | 0.0232<br>[0.0210,0.0257] | 0.0211<br>[0.0188,0.0233] | 0.0223<br>[0.0199,0.0245] | 0.0226<br>[0.0199,0.0251] |
| gout | 0.0076<br>[0.0062,0.0092] | 0.0071<br>[0.0057,0.0085] | 0.0032<br>[0.0016,0.0042] | 0.0067<br>[0.0049,0.0080] | 0.0070<br>[0.0049,0.0082] |
| hdl | 0.1400<br>[0.1317,0.1483] | 0.1367<br>[0.1286,0.1454] | 0.0875<br>[0.0800,0.0943] | 0.1334<br>[0.1251,0.1412] | 0.1305<br>[0.1212,0.1383] |
| hgb | 0.0429<br>[0.0385,0.0477] | 0.0399<br>[0.0357,0.0444] | 0.0212<br>[0.0179,0.0243] | 0.0359<br>[0.0316,0.0400] | 0.0395<br>[0.0341,0.0435] |
| htn | 0.0272<br>[0.0246,0.0298] | 0.0258<br>[0.0233,0.0284] | 0.0210<br>[0.0186,0.0232] | 0.0219<br>[0.0194,0.0242] | 0.0236<br>[0.0205,0.0260] |
| ibd | 0.0027<br>[0.0018,0.0036] | 0.0018<br>[0.0012,0.0025] | 0.0006<br>[0.0000,0.0012] | 0.0013<br>[0.0001,0.0023] | 0.0020<br>[0.0006,0.0028] |
| ldl | 0.0661<br>[0.0591,0.0731] | 0.0626<br>[0.0559,0.0698] | 0.0106<br>[0.0075,0.0136] | 0.0218<br>[0.0171,0.0262] | 0.0555<br>[0.0459,0.0633] |
| plt | 0.1266<br>[0.1186,0.1347] | 0.1211<br>[0.1133,0.1290] | 0.0640<br>[0.0576,0.0697] | 0.1108<br>[0.1024,0.1178] | 0.1167<br>[0.1077,0.1242] |
| poag | 0.0171<br>[0.0110,0.0242] | 0.0114<br>[0.0065,0.0175] | 0.0064<br>[0.0003,0.0115] | 0.0068<br>[0.0001,0.0120] | 0.0151<br>[0.0074,0.0213] |
| prostate | 0.0143<br>[0.0113,0.0176] | 0.0134<br>[0.0105,0.0167] | 0.0030<br>[0.0011,0.0048] | 0.0113<br>[0.0080,0.0140] | 0.0079<br>[0.0045,0.0110] |
| sbp | 0.0254<br>[0.0230,0.0279] | 0.0239<br>[0.0216,0.0263] | 0.0201<br>[0.0179,0.0221] | 0.0208<br>[0.0186,0.0230] | 0.0232<br>[0.0205,0.0254] |
| tg | 0.1079<br>[0.1006,0.1152] | 0.1087<br>[0.1015,0.1157] | 0.0671<br>[0.0608,0.0733] | 0.1017<br>[0.0945,0.1086] | 0.1052<br>[0.0974,0.1119] |
| vte | 0.0088<br>[0.0069,0.0106] | 0.0082<br>[0.0065,0.0101] | 0.0016<br>[0.0008,0.0023] | 0.0064<br>[0.0047,0.0078] | 0.0081<br>[0.0057,0.0095] |
| wbc | 0.0589<br>[0.0533,0.0649] | 0.0584<br>[0.0528,0.0645] | 0.0405<br>[0.0350,0.0456] | 0.0342<br>[0.0294,0.0390] | 0.0561<br>[0.0497,0.0617] |

Entries show original-sample incremental *R*<sup>2</sup> and nominal marginal 95% intervals. Marginal intervals resample calibration and evaluation families and refit regression combinations where applicable. MUSSEL+regression combines the available native MUSSEL and LDpred2 scores using OLS for quantitative outcomes and logistic regression for binary outcomes (Methods). J+S uses fixed JointPRS+SDPRX weights.

**Table S6:** AFR regression combinations and fixed-weight references.

| Trait | mv-SBayesRC | SBayesRC-multi | PRS-CSx | JointPRS | SDPRX | MUSSEL<br>+ regression | J+S<br>fixed |
|---|---|---|---|---|---|---|---|
| af | 0.0004<br>[0.0000,0.0014] | 0.0007<br>[0.0001,0.0019] | 0.0004<br>[0.0000,0.0012] | 0.0012<br>[0.0000,0.0022] | 0.0006<br>[0.0000,0.0022] | 0.0000<br>[0.0000,0.0005] | 0.0011<br>[0.0003,0.0025] |
| alp | 0.0811<br>[0.0673,0.0961] | 0.0745<br>[0.0612,0.0891] | 0.0314<br>[0.0203,0.0409] | 0.0619<br>[0.0477,0.0742] | 0.0781<br>[0.0637,0.0926] | 0.0686<br>[0.0513,0.0822] | 0.0778<br>[0.0641,0.0925] |
| bmi | 0.0500<br>[0.0441,0.0559] | 0.0461<br>[0.0405,0.0517] | 0.0335<br>[0.0284,0.0382] | 0.0378<br>[0.0324,0.0427] | 0.0384<br>[0.0331,0.0433] | 0.0447<br>[0.0377,0.0500] | 0.0338<br>[0.0291,0.0389] |
| breast | 0.0001<br>[0.0000,0.0009] | 0.0001<br>[0.0000,0.0010] | 0.0002<br>[0.0000,0.0015] | 0.0001<br>[0.0000,0.0014] | 0.0000<br>[0.0000,0.0008] | 0.0001<br>[0.0000,0.0008] | 0.0006<br>[0.0000,0.0020] |
| cad | 0.0020<br>[0.0009,0.0038] | 0.0021<br>[0.0008,0.0039] | 0.0022<br>[0.0001,0.0037] | 0.0012<br>[0.0000,0.0030] | 0.0019<br>[0.0001,0.0035] | 0.0005<br>[0.0000,0.0016] | 0.0024<br>[0.0011,0.0044] |
| dbp | 0.0150<br>[0.0119,0.0184] | 0.0129<br>[0.0099,0.0162] | 0.0102<br>[0.0066,0.0129] | 0.0123<br>[0.0083,0.0153] | 0.0114<br>[0.0081,0.0144] | 0.0123<br>[0.0077,0.0154] | 0.0137<br>[0.0105,0.0169] |
| gout | 0.0023<br>[0.0011,0.0041] | 0.0012<br>[0.0004,0.0024] | 0.0005<br>[0.0000,0.0014] | 0.0017<br>[0.0002,0.0032] | 0.0014<br>[0.0002,0.0028] | 0.0010<br>[0.0001,0.0024] | 0.0021<br>[0.0009,0.0038] |
| hdl | 0.0817<br>[0.0677,0.0963] | 0.0752<br>[0.0615,0.0892] | 0.0242<br>[0.0120,0.0333] | 0.0653<br>[0.0481,0.0779] | 0.0700<br>[0.0509,0.0843] | 0.0564<br>[0.0316,0.0733] | 0.0692<br>[0.0563,0.0834] |
| hgb | 0.0099<br>[0.0058,0.0151] | 0.0059<br>[0.0030,0.0100] | 0.0043<br>[0.0009,0.0078] | 0.0065<br>[0.0028,0.0107] | 0.0091<br>[0.0039,0.0137] | 0.0048<br>[0.0012,0.0091] | 0.0086<br>[0.0048,0.0134] |
| htn | 0.0068<br>[0.0046,0.0095] | 0.0056<br>[0.0036,0.0080] | 0.0056<br>[0.0023,0.0075] | 0.0049<br>[0.0020,0.0069] | 0.0044<br>[0.0019,0.0067] | 0.0054<br>[0.0022,0.0072] | 0.0052<br>[0.0032,0.0076] |
| ibd | 0.0001<br>[0.0000,0.0007] | 0.0002<br>[0.0000,0.0008] | 0.0000<br>[0.0000,0.0010] | 0.0000<br>[0.0000,0.0005] | 0.0000<br>[0.0000,0.0005] | 0.0000<br>[0.0000,0.0003] | 0.0001<br>[0.0000,0.0006] |
| ldl | 0.0731<br>[0.0580,0.0887] | 0.0760<br>[0.0602,0.0918] | 0.0096<br>[0.0021,0.0162] | 0.0201<br>[0.0036,0.0292] | 0.0464<br>[0.0291,0.0610] | 0.0579<br>[0.0337,0.0759] | 0.0350<br>[0.0246,0.0467] |
| plt | 0.0767<br>[0.0634,0.0900] | 0.0705<br>[0.0584,0.0830] | 0.0292<br>[0.0194,0.0369] | 0.0610<br>[0.0461,0.0723] | 0.0474<br>[0.0354,0.0581] | 0.0713<br>[0.0543,0.0821] | 0.0416<br>[0.0320,0.0517] |
| poag | 0.0075<br>[0.0006,0.0212] | 0.0048<br>[0.0002,0.0166] | 0.0045<br>[0.0000,0.0188] | 0.0059<br>[0.0000,0.0215] | 0.0111<br>[0.0000,0.0386] | 0.0069<br>[0.0000,0.0280] | 0.0290<br>[0.0125,0.0501] |
| prostate | 0.0017<br>[0.0002,0.0044] | 0.0003<br>[0.0000,0.0019] | 0.0004<br>[0.0000,0.0020] | 0.0012<br>[0.0000,0.0036] | 0.0019<br>[0.0002,0.0046] | 0.0008<br>[0.0000,0.0027] | 0.0020<br>[0.0004,0.0049] |
| sbp | 0.0143<br>[0.0113,0.0176] | 0.0120<br>[0.0091,0.0152] | 0.0091<br>[0.0059,0.0116] | 0.0123<br>[0.0086,0.0149] | 0.0107<br>[0.0078,0.0135] | 0.0125<br>[0.0079,0.0154] | 0.0122<br>[0.0095,0.0154] |
| tg | 0.0605<br>[0.0484,0.0733] | 0.0410<br>[0.0312,0.0523] | 0.0246<br>[0.0129,0.0319] | 0.0418<br>[0.0289,0.0521] | 0.0447<br>[0.0315,0.0562] | 0.0463<br>[0.0302,0.0573] | 0.0458<br>[0.0357,0.0575] |
| vte | 0.0026<br>[0.0010,0.0048] | 0.0021<br>[0.0008,0.0041] | 0.0006<br>[0.0000,0.0014] | 0.0023<br>[0.0001,0.0039] | 0.0020<br>[0.0001,0.0034] | 0.0007<br>[0.0000,0.0022] | 0.0020<br>[0.0007,0.0038] |
| wbc | 0.1150<br>[0.1001,0.1303] | 0.1063<br>[0.0918,0.1213] | 0.0841<br>[0.0698,0.0964] | 0.0832<br>[0.0676,0.0962] | 0.0934<br>[0.0790,0.1069] | 0.0991<br>[0.0793,0.1121] | 0.0874<br>[0.0742,0.1006] |

Entries show original-sample incremental *R*<sup>2</sup> and nominal marginal 95% intervals. Marginal intervals resample calibration and evaluation families and refit regression combinations where applicable. MUSSEL+regression combines the available native MUSSEL and LDpred2 scores using OLS for quantitative outcomes and logistic regression for binary outcomes (Methods). J+S uses fixed JointPRS+SDPRX weights.

**Table S7:** AMR regression combinations and fixed-weight references.

| Trait | mv-SBayesRC | SBayesRC-multi | PRS-CSx | JointPRS | SDPRX | MUSSEL<br>+ regression | J+S<br>fixed |
|---|---|---|---|---|---|---|---|
| af | 0.0020<br>[0.0008,0.0040] | 0.0000<br>[0.0000,0.0006] | 0.0001<br>[0.0000,0.0011] | 0.0000<br>[0.0000,0.0019] | 0.0015<br>[0.0000,0.0041] | 0.0001<br>[0.0000,0.0010] | 0.0020<br>[0.0007,0.0041] |
| alp | 0.1166<br>[0.1000,0.1331] | 0.1078<br>[0.0923,0.1239] | 0.0638<br>[0.0500,0.0763] | 0.1078<br>[0.0897,0.1227] | 0.1040<br>[0.0868,0.1194] | 0.0972<br>[0.0755,0.1139] | 0.1073<br>[0.0912,0.1233] |
| bmi | 0.1091<br>[0.1011,0.1176] | 0.1040<br>[0.0959,0.1122] | 0.0948<br>[0.0866,0.1024] | 0.0911<br>[0.0830,0.0988] | 0.0975<br>[0.0894,0.1051] | 0.1046<br>[0.0952,0.1126] | 0.0942<br>[0.0866,0.1020] |
| breast | 0.0002<br>[0.0000,0.0011] | 0.0003<br>[0.0000,0.0015] | 0.0000<br>[0.0000,0.0006] | 0.0000<br>[0.0000,0.0009] | 0.0001<br>[0.0000,0.0009] | 0.0000<br>[0.0000,0.0007] | 0.0002<br>[0.0000,0.0013] |
| cad | 0.0022<br>[0.0009,0.0038] | 0.0017<br>[0.0006,0.0032] | 0.0021<br>[0.0000,0.0034] | 0.0015<br>[0.0000,0.0030] | 0.0023<br>[0.0000,0.0043] | 0.0000<br>[0.0000,0.0006] | 0.0028<br>[0.0012,0.0049] |
| dbp | 0.0395<br>[0.0346,0.0449] | 0.0361<br>[0.0312,0.0414] | 0.0315<br>[0.0261,0.0362] | 0.0342<br>[0.0287,0.0389] | 0.0346<br>[0.0295,0.0395] | 0.0374<br>[0.0307,0.0417] | 0.0351<br>[0.0303,0.0404] |
| gout | 0.0032<br>[0.0015,0.0055] | 0.0029<br>[0.0013,0.0053] | 0.0006<br>[0.0000,0.0020] | 0.0024<br>[0.0005,0.0044] | 0.0029<br>[0.0008,0.0052] | 0.0005<br>[0.0000,0.0016] | 0.0022<br>[0.0009,0.0042] |
| hdl | 0.1495<br>[0.1302,0.1684] | 0.1380<br>[0.1199,0.1561] | 0.0851<br>[0.0660,0.1002] | 0.1391<br>[0.1175,0.1553] | 0.1148<br>[0.0949,0.1320] | 0.1365<br>[0.1104,0.1502] | 0.1309<br>[0.1133,0.1487] |
| hgb | 0.0328<br>[0.0245,0.0418] | 0.0280<br>[0.0202,0.0365] | 0.0182<br>[0.0055,0.0258] | 0.0267<br>[0.0150,0.0345] | 0.0234<br>[0.0151,0.0312] | 0.0116<br>[0.0043,0.0206] | 0.0286<br>[0.0209,0.0369] |
| htn | 0.0204<br>[0.0165,0.0249] | 0.0196<br>[0.0157,0.0241] | 0.0175<br>[0.0125,0.0213] | 0.0173<br>[0.0125,0.0211] | 0.0197<br>[0.0151,0.0237] | 0.0099<br>[0.0049,0.0142] | 0.0195<br>[0.0156,0.0241] |
| ibd | 0.0007<br>[0.0001,0.0017] | 0.0009<br>[0.0002,0.0020] | 0.0005<br>[0.0000,0.0012] | 0.0006<br>[0.0000,0.0017] | 0.0001<br>[0.0000,0.0025] | 0.0011<br>[0.0000,0.0022] | 0.0010<br>[0.0003,0.0022] |
| ldl | 0.0689<br>[0.0531,0.0855] | 0.0621<br>[0.0466,0.0781] | 0.0120<br>[0.0030,0.0202] | 0.0145<br>[0.0027,0.0243] | 0.0544<br>[0.0389,0.0686] | 0.0574<br>[0.0335,0.0731] | 0.0258<br>[0.0163,0.0375] |
| plt | 0.1017<br>[0.0870,0.1179] | 0.1004<br>[0.0850,0.1161] | 0.0475<br>[0.0325,0.0593] | 0.0889<br>[0.0726,0.1034] | 0.0892<br>[0.0730,0.1050] | 0.0643<br>[0.0456,0.0835] | 0.0898<br>[0.0749,0.1052] |
| poag | 0.0192<br>[0.0064,0.0376] | 0.0135<br>[0.0031,0.0306] | 0.0076<br>[0.0000,0.0206] | 0.0146<br>[0.0000,0.0254] | 0.0132<br>[0.0003,0.0334] | 0.0075<br>[0.0000,0.0276] | 0.0133<br>[0.0031,0.0311] |
| prostate | 0.0050<br>[0.0018,0.0100] | 0.0043<br>[0.0012,0.0090] | 0.0019<br>[0.0000,0.0058] | 0.0042<br>[0.0011,0.0080] | 0.0034<br>[0.0001,0.0078] | 0.0007<br>[0.0000,0.0032] | 0.0034<br>[0.0010,0.0073] |
| sbp | 0.0409<br>[0.0357,0.0463] | 0.0379<br>[0.0329,0.0432] | 0.0300<br>[0.0241,0.0347] | 0.0347<br>[0.0288,0.0398] | 0.0357<br>[0.0304,0.0407] | 0.0299<br>[0.0228,0.0361] | 0.0368<br>[0.0322,0.0421] |
| tg | 0.1022<br>[0.0861,0.1187] | 0.0929<br>[0.0772,0.1083] | 0.0500<br>[0.0311,0.0651] | 0.0982<br>[0.0777,0.1141] | 0.0916<br>[0.0744,0.1078] | 0.0600<br>[0.0392,0.0780] | 0.0988<br>[0.0828,0.1157] |
| vte | 0.0010<br>[0.0002,0.0023] | 0.0012<br>[0.0002,0.0026] | 0.0006<br>[0.0000,0.0015] | 0.0006<br>[0.0000,0.0015] | 0.0008<br>[0.0000,0.0021] | 0.0002<br>[0.0000,0.0010] | 0.0005<br>[0.0000,0.0015] |
| wbc | 0.0703<br>[0.0576,0.0840] | 0.0675<br>[0.0552,0.0814] | 0.0423<br>[0.0293,0.0532] | 0.0435<br>[0.0288,0.0555] | 0.0643<br>[0.0509,0.0766] | 0.0524<br>[0.0359,0.0652] | 0.0180<br>[0.0111,0.0265] |

Entries show original-sample incremental *R*<sup>2</sup> and nominal marginal 95% intervals. Marginal intervals resample calibration and evaluation families and refit regression combinations where applicable. MUSSEL+regression combines the available native MUSSEL and LDpred2 scores using OLS for quantitative outcomes and logistic regression for binary outcomes (Methods). J+S uses fixed JointPRS+SDPRX weights.

**Table S8:** EUR conditional paired prediction contrasts.

| Trait | PRS-CSx | JointPRS | MUSSEL<br>+ regression |
|---|---|---|---|
| af | +0.0070<br>[+0.0052,+0.0089] | +0.0015<br>[+0.0003,+0.0027] | +0.0013<br>[+0.0001,+0.0024] |
| alp | +0.0475<br>[+0.0410,+0.0539] | +0.0074<br>[+0.0037,+0.0112] | +0.0090<br>[+0.0054,+0.0128] |
| bmi | +0.0109<br>[+0.0095,+0.0124] | +0.0151<br>[+0.0133,+0.0170] | +0.0030<br>[+0.0020,+0.0039] |
| breast | +0.0018<br>[+0.0006,+0.0030] | +0.0015<br>[+0.0004,+0.0027] | +0.0013<br>[+0.0003,+0.0023] |
| cad | +0.0022<br>[+0.0013,+0.0032] | +0.0007<br>[-0.0001,+0.0014] | +0.0008<br>[+0.0001,+0.0015] |
| dbp | +0.0038<br>[+0.0024,+0.0052] | +0.0026<br>[+0.0016,+0.0037] | +0.0022<br>[+0.0014,+0.0031] |
| gout | +0.0044<br>[+0.0032,+0.0059] | +0.0010<br>[+0.0002,+0.0017] | +0.0006<br>[+0.0001,+0.0011] |
| hdl | +0.0524<br>[+0.0467,+0.0580] | +0.0065<br>[+0.0035,+0.0097] | +0.0095<br>[+0.0065,+0.0125] |
| hgb | +0.0218<br>[+0.0185,+0.0251] | +0.0070<br>[+0.0047,+0.0094] | +0.0034<br>[+0.0015,+0.0054] |
| htn | +0.0062<br>[+0.0046,+0.0078] | +0.0052<br>[+0.0040,+0.0066] | +0.0036<br>[+0.0024,+0.0048] |
| ibd | +0.0020<br>[+0.0012,+0.0029] | +0.0013<br>[+0.0006,+0.0022] | +0.0006<br>[-0.0001,+0.0014] |
| ldl | +0.0554<br>[+0.0489,+0.0618] | +0.0443<br>[+0.0385,+0.0502] | +0.0106<br>[+0.0067,+0.0144] |
| plt | +0.0625<br>[+0.0568,+0.0681] | +0.0158<br>[+0.0123,+0.0191] | +0.0099<br>[+0.0068,+0.0129] |
| poag | +0.0106<br>[+0.0046,+0.0167] | +0.0101<br>[+0.0043,+0.0162] | +0.0019<br>[-0.0020,+0.0057] |
| prostate | +0.0113<br>[+0.0086,+0.0141] | +0.0029<br>[+0.0008,+0.0050] | +0.0063<br>[+0.0040,+0.0088] |
| sbp | +0.0053<br>[+0.0040,+0.0067] | +0.0046<br>[+0.0034,+0.0058] | +0.0022<br>[+0.0013,+0.0031] |
| tg | +0.0407<br>[+0.0352,+0.0460] | +0.0062<br>[+0.0033,+0.0090] | +0.0027<br>[-0.0003,+0.0055] |
| vte | +0.0072<br>[+0.0055,+0.0089] | +0.0024<br>[+0.0014,+0.0034] | +0.0007<br>[0.0000,+0.0014] |
| wbc | +0.0184<br>[+0.0144,+0.0228] | +0.0246<br>[+0.0204,+0.0289] | +0.0028<br>[+0.0001,+0.0055] |

Centers are mean paired bootstrap differences in incremental *R*<sup>2</sup> (mv-SBayesRC ensemble minus comparator); intervals are nominal 95% percentiles from 2,000 shared evaluation-family resamples with predictors frozen. Paired differences are computed within each resample, conditional on the fitted effects and combination weights. Bootstrap-mean centers can differ from original-sample differences.

**Table S9:**
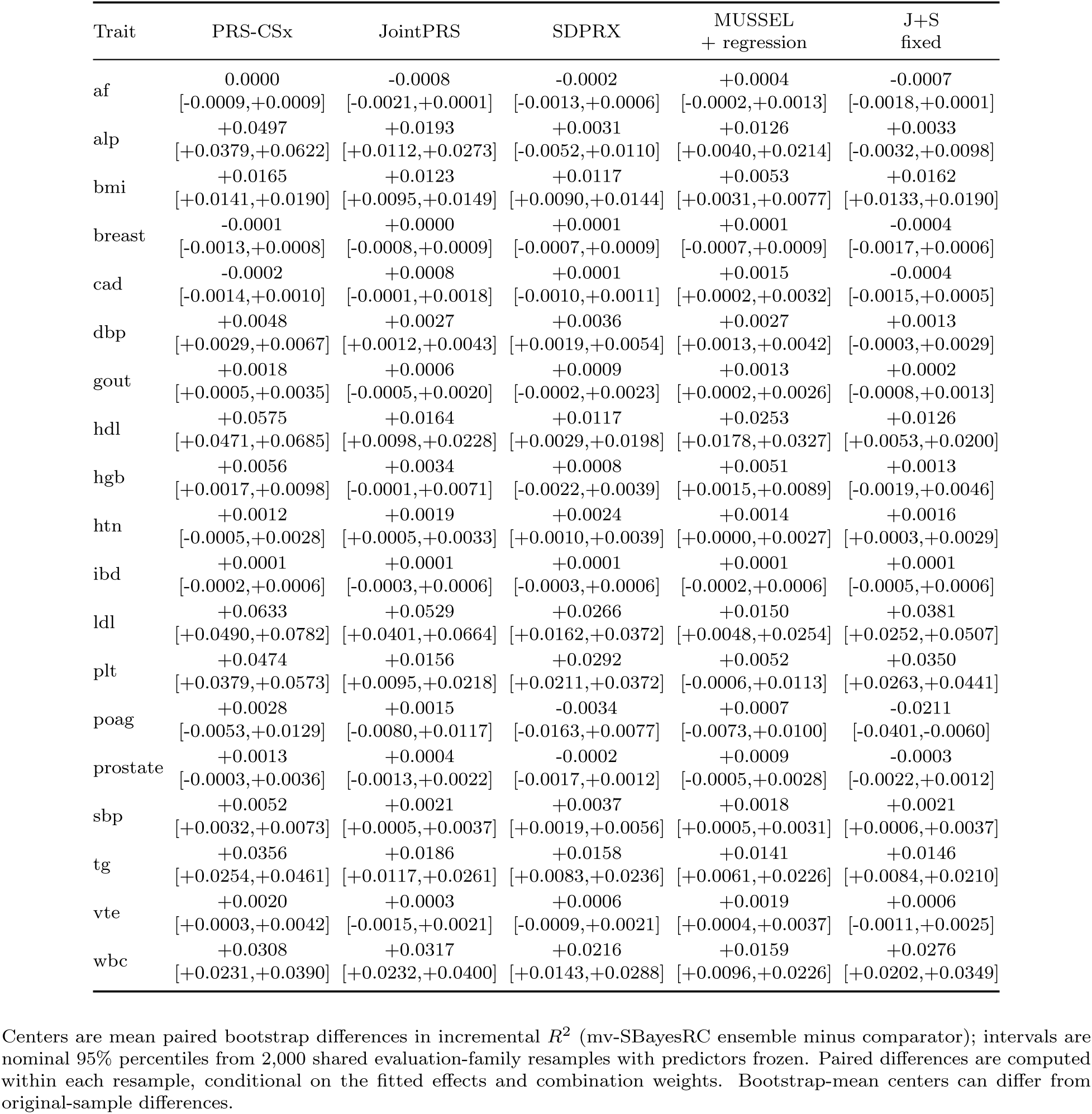
AFR conditional paired prediction contrasts.

**Table S10:** AMR conditional paired prediction contrasts.

| Trait | PRS-CSx | JointPRS | SDPRX | MUSSEL<br>+ regression | J+S<br>fixed |
|---|---|---|---|---|---|
| af | +0.0020<br>[+0.0006,+0.0038] | +0.0021<br>[+0.0006,+0.0039] | +0.0005<br>[-0.0011,+0.0021] | +0.0020<br>[+0.0006,+0.0039] | 0.0000<br>[-0.0010,+0.0009] |
| alp | +0.0527<br>[+0.0412,+0.0650] | +0.0088<br>[+0.0018,+0.0162] | +0.0126<br>[+0.0037,+0.0210] | +0.0192<br>[+0.0101,+0.0288] | +0.0093<br>[+0.0017,+0.0168] |
| bmi | +0.0143<br>[+0.0113,+0.0173] | +0.0180<br>[+0.0146,+0.0216] | +0.0117<br>[+0.0082,+0.0151] | +0.0045<br>[+0.0025,+0.0064] | +0.0149<br>[+0.0116,+0.0181] |
| breast | +0.0002<br>[-0.0004,+0.0010] | +0.0002<br>[-0.0004,+0.0011] | +0.0001<br>[-0.0002,+0.0005] | +0.0001<br>[-0.0004,+0.0009] | -0.0001<br>[-0.0011,+0.0008] |
| cad | +0.0001<br>[-0.0012,+0.0015] | +0.0007<br>[-0.0002,+0.0018] | -0.0001<br>[-0.0012,+0.0009] | +0.0022<br>[+0.0008,+0.0038] | -0.0007<br>[-0.0018,+0.0004] |
| dbp | +0.0080<br>[+0.0055,+0.0106] | +0.0052<br>[+0.0032,+0.0072] | +0.0050<br>[+0.0027,+0.0072] | +0.0021<br>[+0.0006,+0.0036] | +0.0045<br>[+0.0025,+0.0064] |
| gout | +0.0026<br>[+0.0010,+0.0045] | +0.0009<br>[-0.0001,+0.0020] | +0.0003<br>[-0.0006,+0.0013] | +0.0028<br>[+0.0011,+0.0048] | +0.0011<br>[+0.0000,+0.0022] |
| hdl | +0.0643<br>[+0.0508,+0.0777] | +0.0101<br>[+0.0025,+0.0177] | +0.0347<br>[+0.0247,+0.0446] | +0.0129<br>[+0.0053,+0.0203] | +0.0186<br>[+0.0092,+0.0274] |
| hgb | +0.0146<br>[+0.0078,+0.0215] | +0.0060<br>[+0.0014,+0.0109] | +0.0093<br>[+0.0045,+0.0144] | +0.0211<br>[+0.0138,+0.0286] | +0.0041<br>[-0.0002,+0.0087] |
| htn | +0.0029<br>[0.0000,+0.0057] | +0.0031<br>[+0.0009,+0.0053] | +0.0007<br>[-0.0016,+0.0029] | +0.0105<br>[+0.0077,+0.0136] | +0.0009<br>[-0.0012,+0.0031] |
| ibd | +0.0001<br>[-0.0008,+0.0011] | +0.0000<br>[-0.0009,+0.0009] | +0.0006<br>[-0.0001,+0.0015] | -0.0004<br>[-0.0014,+0.0005] | -0.0004<br>[-0.0015,+0.0005] |
| ldl | +0.0567<br>[+0.0413,+0.0726] | +0.0540<br>[+0.0402,+0.0690] | +0.0145<br>[+0.0053,+0.0241] | +0.0115<br>[+0.0034,+0.0200] | +0.0428<br>[+0.0300,+0.0561] |
| plt | +0.0539<br>[+0.0427,+0.0656] | +0.0127<br>[+0.0045,+0.0203] | +0.0124<br>[+0.0048,+0.0192] | +0.0373<br>[+0.0264,+0.0487] | +0.0117<br>[+0.0037,+0.0193] |
| poag | +0.0115<br>[-0.0040,+0.0311] | +0.0045<br>[-0.0124,+0.0229] | +0.0056<br>[-0.0077,+0.0200] | +0.0116<br>[-0.0031,+0.0297] | +0.0056<br>[-0.0104,+0.0240] |
| prostate | +0.0031<br>[-0.0007,+0.0073] | +0.0008<br>[-0.0023,+0.0042] | +0.0016<br>[-0.0013,+0.0049] | +0.0043<br>[+0.0004,+0.0090] | +0.0016<br>[-0.0018,+0.0054] |
| sbp | +0.0109<br>[+0.0080,+0.0137] | +0.0062<br>[+0.0037,+0.0086] | +0.0052<br>[+0.0027,+0.0076] | +0.0111<br>[+0.0082,+0.0141] | +0.0041<br>[+0.0018,+0.0064] |
| tg | +0.0522<br>[+0.0396,+0.0650] | +0.0040<br>[-0.0037,+0.0119] | +0.0106<br>[+0.0021,+0.0188] | +0.0420<br>[+0.0306,+0.0540] | +0.0034<br>[-0.0036,+0.0108] |
| vte | +0.0003<br>[-0.0007,+0.0015] | +0.0004<br>[-0.0003,+0.0013] | +0.0002<br>[-0.0003,+0.0009] | +0.0008<br>[-0.0001,+0.0020] | +0.0004<br>[-0.0002,+0.0013] |
| wbc | +0.0281<br>[+0.0194,+0.0374] | +0.0268<br>[+0.0179,+0.0360] | +0.0062<br>[-0.0005,+0.0130] | +0.0181<br>[+0.0117,+0.0245] | +0.0524<br>[+0.0418,+0.0637] |

Centers are mean paired bootstrap differences in incremental *R*<sup>2</sup> (mv-SBayesRC ensemble minus comparator); intervals are nominal 95% percentiles from 2,000 shared evaluation-family resamples with predictors frozen. Paired differences are computed within each resample, conditional on the fitted effects and combination weights. Bootstrap-mean centers can differ from original-sample differences.

**Table S11:**
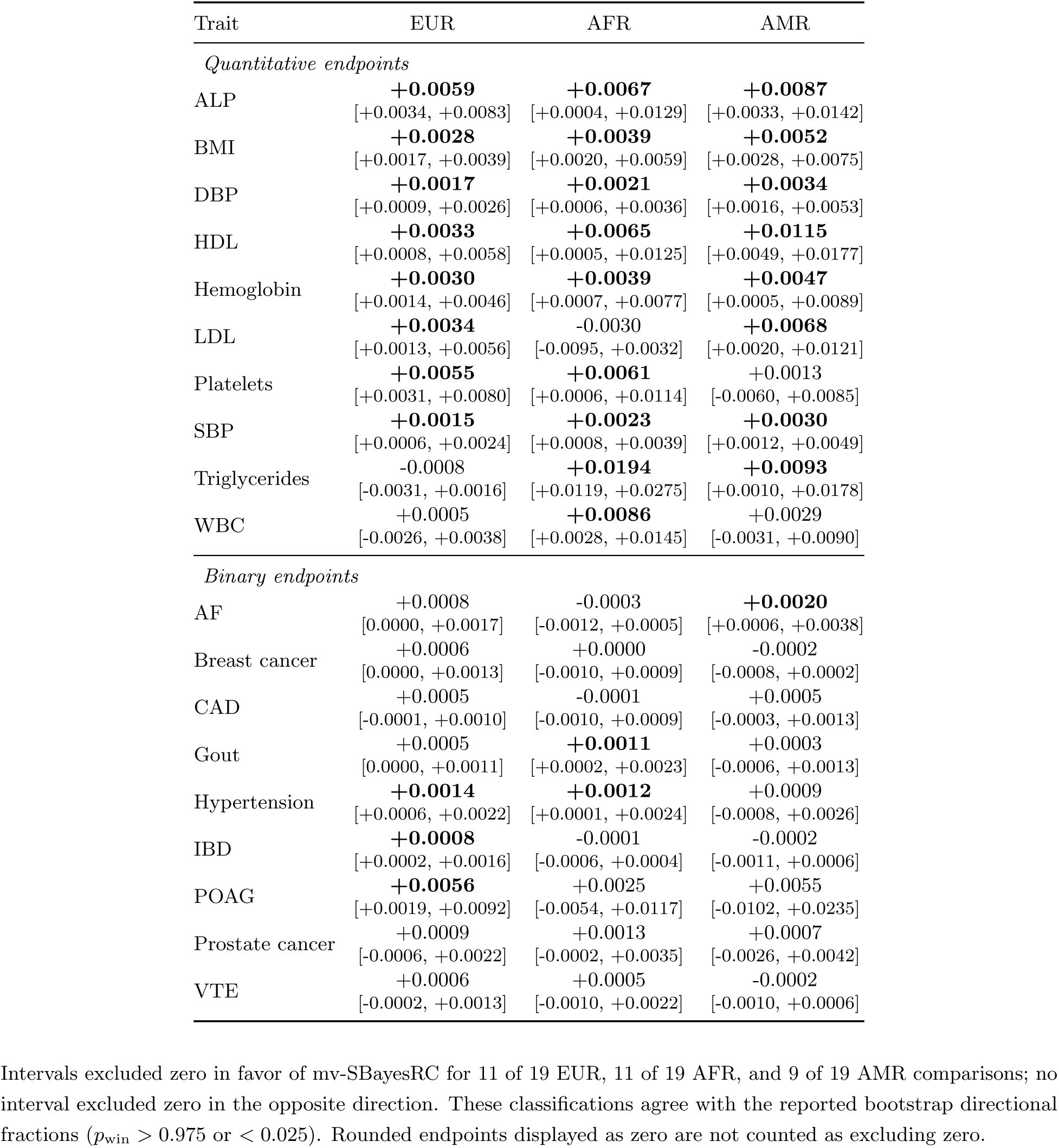
Joint versus independent score ensembles across the 19-endpoint benchmark. Entries show mean paired bootstrap differences in incremental *R*^2^ (mv-SBayesRC minus SBayesRC-multi, the calibrated ensemble of independent SBayesRC fits) and nominal 95% percentile intervals from 2,000 common evaluation-family resamples. SNP-effect estimates and combination weights were frozen. Binary-trait differences are on the observed scale. Values are reported at four-decimal precision; bold centers have intervals excluding zero.

**Table S12:** Height inference and covariance ablation. All models use functional annotations. Values are original-sample incremental *R*^2^ for ancestry-matched scores and ensembles. Paired contrast intervals appear in Supplementary Table S14.

| Ancestry | Model | Ancestry-matched | Ensemble |
|---|---|---|---|
| EUR | Independent 3 × *K* = 1 | 0.291923 | 0.302846 |
|  | Joint, diagonal covariance | 0.296254 | 0.306159 |
|  | Joint, full covariance | 0.306736 | 0.307802 |
| AFR | Independent 3 × *K* = 1 | 0.095049 | 0.145124 |
|  | Joint, diagonal covariance | 0.119317 | 0.153316 |
|  | Joint, full covariance | 0.149793 | 0.161030 |
| AMR | Independent 3 × *K* = 1 | 0.145356 | 0.225201 |
|  | Joint, diagonal covariance | 0.179653 | 0.231524 |
|  | Joint, full covariance | 0.231291 | 0.237499 |

**Table S13:** T2D inference and covariance ablation. Values are observed-scale incremental *R*^2^; differences are computed before rounding. Paired contrast intervals are reported in Supplementary Table S14.

| Ancestry | Model or contrast | Direct score | Ensemble |
|---|---|---|---|
| EUR | Independent 3 × *K* = 1 | 0.015797 | 0.016745 |
|  | Joint, diagonal covariance | 0.016232 | 0.017202 |
|  | Joint, full covariance | 0.018308 | 0.018317 |
|  | Full minus independent | +0.002510 | +0.001572 |
|  | Full minus diagonal | +0.002076 | +0.001116 |
| AFR | Independent 3 × *K* = 1 | 0.002977 | 0.005594 |
|  | Joint, diagonal covariance | 0.003405 | 0.006221 |
|  | Joint, full covariance | 0.005722 | 0.006254 |
|  | Full minus independent | +0.002745 | +0.000660 |
|  | Full minus diagonal | +0.002318 | +0.000032 |
| AMR | Independent 3 × *K* = 1 | 0.010036 | 0.017642 |
|  | Joint, diagonal covariance | 0.012956 | 0.017510 |
|  | Joint, full covariance | 0.019539 | 0.019453 |
|  | Full minus independent | +0.009503 | +0.001811 |
|  | Full minus diagonal | +0.006583 | +0.001943 |

Calibration participants: EUR 11,121; AFR 3,126; and AMR 3,054.

**Table S14:**
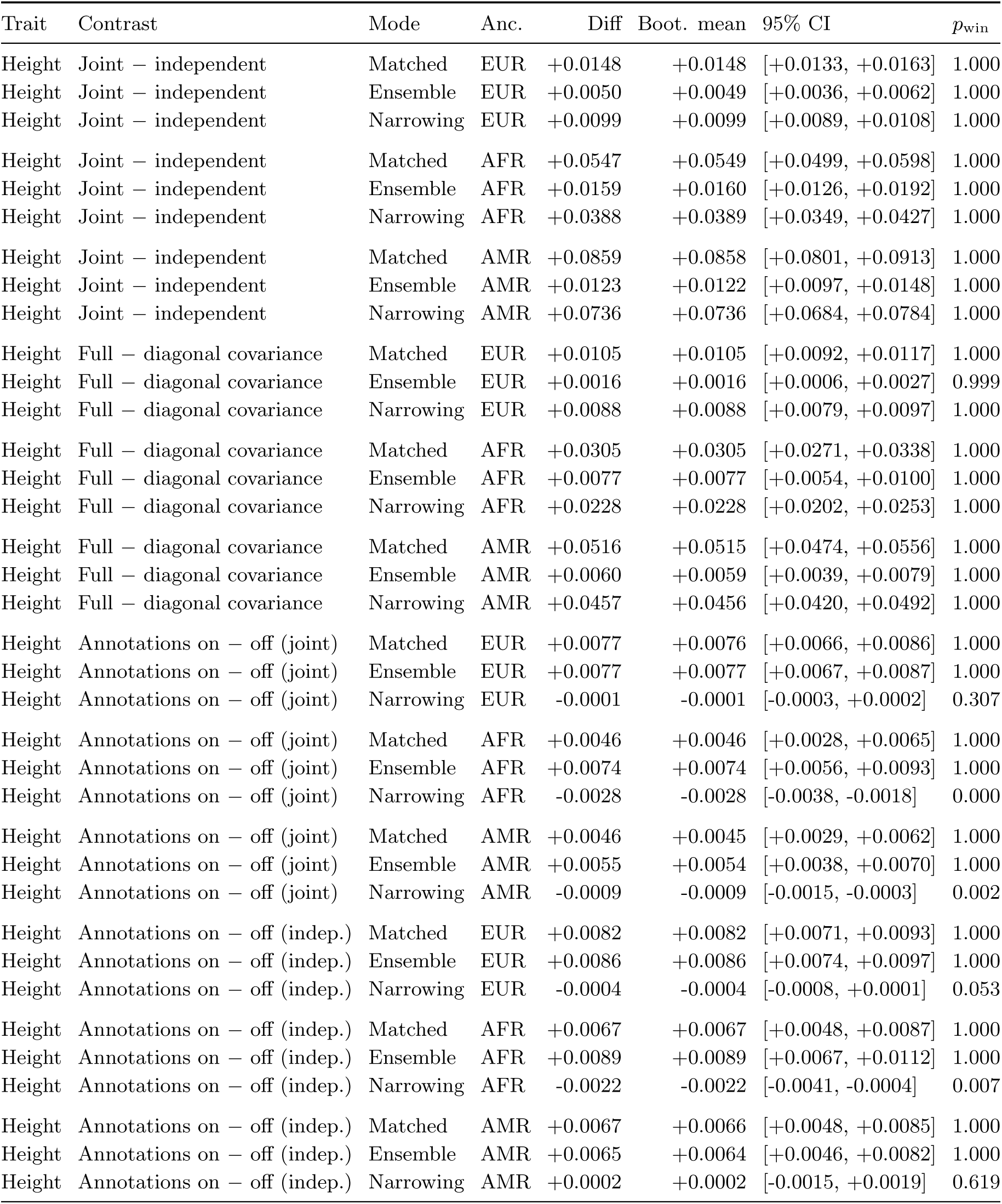
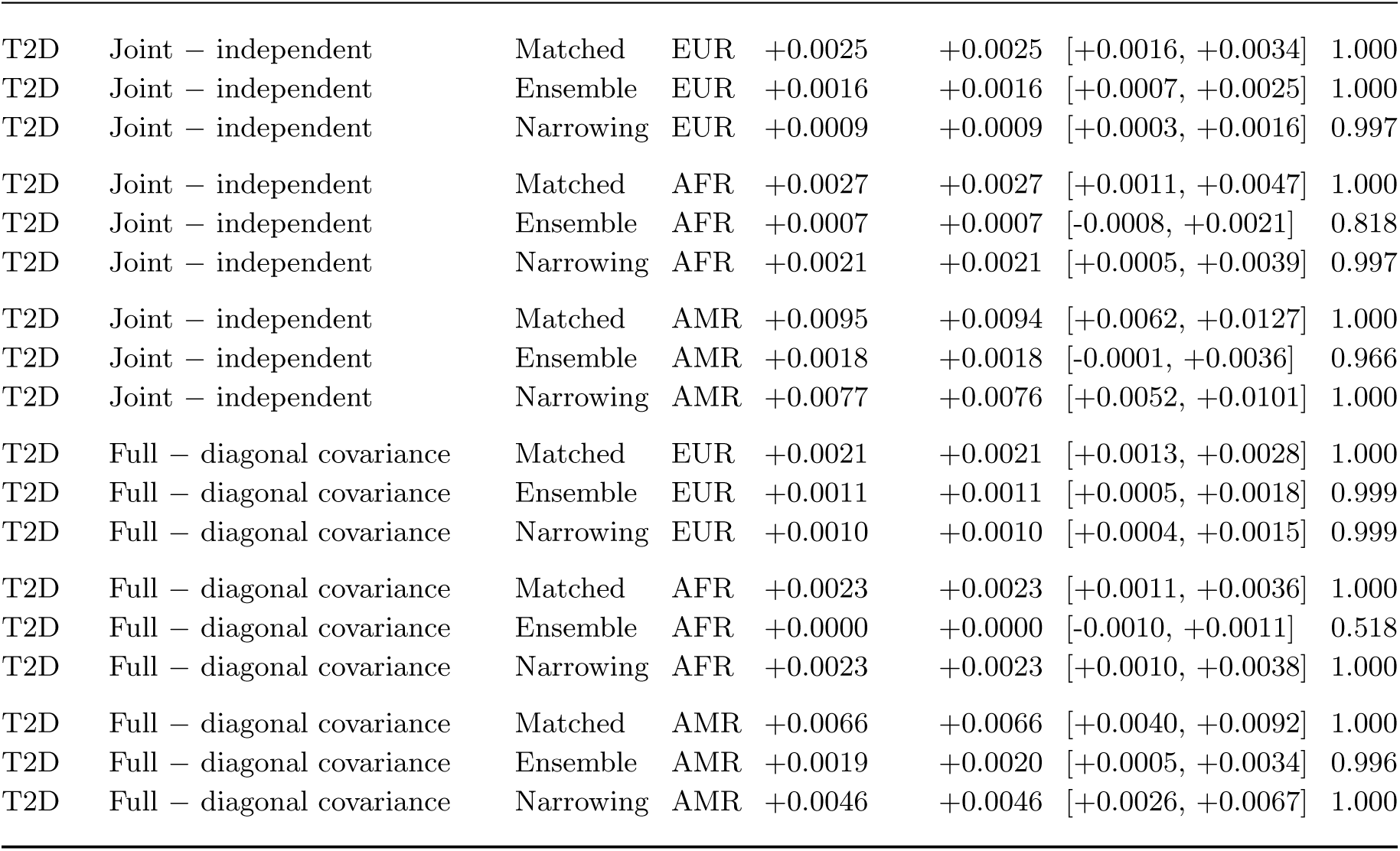
Paired component contrasts for height and T2D. Joint-versus-independent and full-versus-diagonal covariance comparisons cover both traits; annotation comparisons are restricted to height. Diff and Boot. mean show original-sample and mean bootstrap differences in incremental Δ*R*^2^. Nominal 95% percentile intervals use 2,000 identical evaluation-family resamples, with each model’s fitted effects and calibration weights fixed. 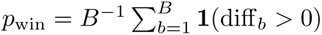 is the fraction of resamples with a positive difference. “Narrowing” is the matched-score contrast minus the ensemble contrast within each resample; positive values indicate a larger gain from score combination for the comparison model.

| Trait | Contrast | Mode | Anc. | Diff | Boot. mean | 95% CI | *p*<sub>win</sub> |
|---|---|---|---|---|---|---|---|
| Height | Joint − independent | Matched | EUR | +0.0148 | +0.0148 | [+0.0133, +0.0163] | 1.000 |
| Height | Joint − independent | Ensemble | EUR | +0.0050 | +0.0049 | [+0.0036, +0.0062] | 1.000 |
| Height | Joint − independent | Narrowing | EUR | +0.0099 | +0.0099 | [+0.0089, +0.0108] | 1.000 |
| Height | Joint − independent | Matched | AFR | +0.0547 | +0.0549 | [+0.0499, +0.0598] | 1.000 |
| Height | Joint − independent | Ensemble | AFR | +0.0159 | +0.0160 | [+0.0126, +0.0192] | 1.000 |
| Height | Joint − independent | Narrowing | AFR | +0.0388 | +0.0389 | [+0.0349, +0.0427] | 1.000 |
| Height | Joint − independent | Matched | AMR | +0.0859 | +0.0858 | [+0.0801, +0.0913] | 1.000 |
| Height | Joint − independent | Ensemble | AMR | +0.0123 | +0.0122 | [+0.0097, +0.0148] | 1.000 |
| Height | Joint − independent | Narrowing | AMR | +0.0736 | +0.0736 | [+0.0684, +0.0784] | 1.000 |
| Height | Full − diagonal covariance | Matched | EUR | +0.0105 | +0.0105 | [+0.0092, +0.0117] | 1.000 |
| Height | Full − diagonal covariance | Ensemble | EUR | +0.0016 | +0.0016 | [+0.0006, +0.0027] | 0.999 |
| Height | Full − diagonal covariance | Narrowing | EUR | +0.0088 | +0.0088 | [+0.0079, +0.0097] | 1.000 |
| Height | Full − diagonal covariance | Matched | AFR | +0.0305 | +0.0305 | [+0.0271, +0.0338] | 1.000 |
| Height | Full − diagonal covariance | Ensemble | AFR | +0.0077 | +0.0077 | [+0.0054, +0.0100] | 1.000 |
| Height | Full − diagonal covariance | Narrowing | AFR | +0.0228 | +0.0228 | [+0.0202, +0.0253] | 1.000 |
| Height | Full − diagonal covariance | Matched | AMR | +0.0516 | +0.0515 | [+0.0474, +0.0556] | 1.000 |
| Height | Full − diagonal covariance | Ensemble | AMR | +0.0060 | +0.0059 | [+0.0039, +0.0079] | 1.000 |
| Height | Full − diagonal covariance | Narrowing | AMR | +0.0457 | +0.0456 | [+0.0420, +0.0492] | 1.000 |
| Height | Annotations on − off (joint) | Matched | EUR | +0.0077 | +0.0076 | [+0.0066, +0.0086] | 1.000 |
| Height | Annotations on − off (joint) | Ensemble | EUR | +0.0077 | +0.0077 | [+0.0067, +0.0087] | 1.000 |
| Height | Annotations on − off (joint) | Narrowing | EUR | -0.0001 | -0.0001 | [-0.0003, +0.0002] | 0.307 |
| Height | Annotations on − off (joint) | Matched | AFR | +0.0046 | +0.0046 | [+0.0028, +0.0065] | 1.000 |
| Height | Annotations on − off (joint) | Ensemble | AFR | +0.0074 | +0.0074 | [+0.0056, +0.0093] | 1.000 |
| Height | Annotations on − off (joint) | Narrowing | AFR | -0.0028 | -0.0028 | [-0.0038, -0.0018] | 0.000 |
| Height | Annotations on − off (joint) | Matched | AMR | +0.0046 | +0.0045 | [+0.0029, +0.0062] | 1.000 |
| Height | Annotations on − off (joint) | Ensemble | AMR | +0.0055 | +0.0054 | [+0.0038, +0.0070] | 1.000 |
| Height | Annotations on − off (joint) | Narrowing | AMR | -0.0009 | -0.0009 | [-0.0015, -0.0003] | 0.002 |
| Height | Annotations on − off (indep.) | Matched | EUR | +0.0082 | +0.0082 | [+0.0071, +0.0093] | 1.000 |
| Height | Annotations on − off (indep.) | Ensemble | EUR | +0.0086 | +0.0086 | [+0.0074, +0.0097] | 1.000 |
| Height | Annotations on − off (indep.) | Narrowing | EUR | -0.0004 | -0.0004 | [-0.0008, +0.0001] | 0.053 |
| Height | Annotations on − off (indep.) | Matched | AFR | +0.0067 | +0.0067 | [+0.0048, +0.0087] | 1.000 |
| Height | Annotations on − off (indep.) | Ensemble | AFR | +0.0089 | +0.0089 | [+0.0067, +0.0112] | 1.000 |
| Height | Annotations on − off (indep.) | Narrowing | AFR | -0.0022 | -0.0022 | [-0.0041, -0.0004] | 0.007 |
| Height | Annotations on − off (indep.) | Matched | AMR | +0.0067 | +0.0066 | [+0.0048, +0.0085] | 1.000 |
| Height | Annotations on − off (indep.) | Ensemble | AMR | +0.0065 | +0.0064 | [+0.0046, +0.0082] | 1.000 |
| Height | Annotations on − off (indep.) | Narrowing | AMR | +0.0002 | +0.0002 | [-0.0015, +0.0019] | 0.619 |
| T2D | Joint − independent | Matched | EUR | +0.0025 | +0.0025 | [+0.0016, +0.0034] | 1.000 |
| T2D | Joint − independent | Ensemble | EUR | +0.0016 | +0.0016 | [+0.0007, +0.0025] | 1.000 |
| T2D | Joint − independent | Narrowing | EUR | +0.0009 | +0.0009 | [+0.0003, +0.0016] | 0.997 |
| T2D | Joint − independent | Matched | AFR | +0.0027 | +0.0027 | [+0.0011, +0.0047] | 1.000 |
| T2D | Joint − independent | Ensemble | AFR | +0.0007 | +0.0007 | [-0.0008, +0.0021] | 0.818 |
| T2D | Joint − independent | Narrowing | AFR | +0.0021 | +0.0021 | [+0.0005, +0.0039] | 0.997 |
| T2D | Joint − independent | Matched | AMR | +0.0095 | +0.0094 | [+0.0062, +0.0127] | 1.000 |
| T2D | Joint − independent | Ensemble | AMR | +0.0018 | +0.0018 | [-0.0001, +0.0036] | 0.966 |
| T2D | Joint − independent | Narrowing | AMR | +0.0077 | +0.0076 | [+0.0052, +0.0101] | 1.000 |
| T2D | Full − diagonal covariance | Matched | EUR | +0.0021 | +0.0021 | [+0.0013, +0.0028] | 1.000 |
| T2D | Full − diagonal covariance | Ensemble | EUR | +0.0011 | +0.0011 | [+0.0005, +0.0018] | 0.999 |
| T2D | Full − diagonal covariance | Narrowing | EUR | +0.0010 | +0.0010 | [+0.0004, +0.0015] | 0.999 |
| T2D | Full − diagonal covariance | Matched | AFR | +0.0023 | +0.0023 | [+0.0011, +0.0036] | 1.000 |
| T2D | Full − diagonal covariance | Ensemble | AFR | +0.0000 | +0.0000 | [-0.0010, +0.0011] | 0.518 |
| T2D | Full − diagonal covariance | Narrowing | AFR | +0.0023 | +0.0023 | [+0.0010, +0.0038] | 1.000 |
| T2D | Full − diagonal covariance | Matched | AMR | +0.0066 | +0.0066 | [+0.0040, +0.0092] | 1.000 |
| T2D | Full − diagonal covariance | Ensemble | AMR | +0.0019 | +0.0020 | [+0.0005, +0.0034] | 0.996 |
| T2D | Full − diagonal covariance | Narrowing | AMR | +0.0046 | +0.0046 | [+0.0026, +0.0067] | 1.000 |

**Table S15:** Phenotype-specific sample sizes for the 21 study traits. The table includes the 19 benchmark endpoints, height, and T2D. Discovery counts are the GWAS analysis sample sizes. Calibration and evaluation counts are the phenotype-complete samples used in each partition. Binary entries are total (cases/controls); positive counts of 20 or fewer are displayed as ≤ 20. Complementary counts are withheld where needed to prevent recovery by subtraction. A dash denotes a withheld or unavailable count. Quantitative entries give sample counts.

| Trait | Anc. | Discovery | Calibration | Evaluation |
|---|---|---|---|---|
| Alkaline phosphatase | EUR | 115,911 | 3,793 | 18,902 |
|  | AFR | 14,051 | 951 | 5,001 |
|  | AMR | 14,031 | 1,010 | 5,078 |
| Body mass index | EUR | 183,631 | 13,121 | 65,531 |
|  | AFR | 58,099 | 4,086 | 20,622 |
|  | AMR | 57,080 | 4,095 | 20,497 |
| Diastolic blood pressure | EUR | 173,498 | 12,394 | 62,039 |
|  | AFR | 57,511 | 4,061 | 20,446 |
|  | AMR | 58,895 | 4,243 | 21,173 |
| HDL cholesterol | EUR | 65,232 | 4,668 | 23,210 |
|  | AFR | 14,528 | 974 | 5,140 |
|  | AMR | 12,576 | 889 | 4,488 |
| Hemoglobin | EUR | 80,561 | 5,785 | 28,714 |
|  | AFR | 18,329 | 1,243 | 6,574 |
|  | AMR | 16,042 | 1,122 | 5,793 |
| LDL cholesterol | EUR | 49,754 | 3,576 | 17,634 |
|  | AFR | 11,452 | 747 | 4,054 |
|  | AMR | 9,287 | 654 | 3,359 |
| Platelet count | EUR | 68,960 | 4,943 | 24,630 |
|  | AFR | 17,448 | 1,180 | 6,204 |
|  | AMR | 14,112 | 1,017 | 5,166 |
| Systolic blood pressure | EUR | 173,472 | 12,385 | 62,034 |
|  | AFR | 57,514 | 4,062 | 20,445 |
|  | AMR | 58,897 | 4,241 | 21,170 |
| Triglycerides | EUR | 65,933 | 4,701 | 23,474 |
|  | AFR | 14,711 | 988 | 5,203 |
|  | AMR | 12,721 | 897 | 4,544 |
| White blood cell count | EUR | 65,625 | 4,685 | 23,368 |
|  | AFR | 16,867 | 1,137 | 6,005 |
|  | AMR | 14,898 | 1,070 | 5,411 |
| Atrial fibrillation | EUR | 112,852 (11,942/100,910) | 8,025 (868/7,157) | 40,641 (4,259/36,382) |
|  | AFR | 34,951 (1,567/33,384) | 2,483 (102/2,381) | 12,408 (558/11,850) |
|  | AMR | 31,844 (1,121/30,723) | 2,321 (77/2,244) | 11,580 (380/11,200) |
| Breast cancer | EUR | 36,752 (6,127/30,625) | 5,970 (376/5,594) | 29,754 (1,857/27,897) |
|  | AFR | 6,873 (956/5,917) | 1,663 (71/1,592) | 8,553 (324/8,229) |
|  | AMR | 4,782 (902/3,880) | 1,778 (67/1,711) | 8,891 (290/8,601) |
| Coronary artery disease | EUR | 129,075 (19,649/109,426) | 9,215 (1,375/7,840) | 46,293 (7,002/39,291) |
|  | AFR | 38,146 (4,225/33,921) | 2,721 (312/2,409) | 13,568 (1,501/12,067) |
|  | AMR | 35,217 (3,118/32,099) | 2,538 (214/2,324) | 12,736 (1,164/11,572) |
| Gout | EUR | 154,534 (6,686/147,848) | 11,022 (474/10,548) | 55,345 (2,382/52,963) |
|  | AFR | 44,366 (2,083/42,283) | 3,125 (140/2,985) | 15,683 (707/14,976) |
|  | AMR | 42,160 (845/41,315) | 3,028 (68/2,960) | 15,266 (310/14,956) |
| Hypertension | EUR | 131,805 (57,567/74,238) | 9,366 (4,030/5,336) | 47,244 (20,431/26,813) |
|  | AFR | 38,496 (19,091/19,405) | 2,691 (1,301/1,390) | 13,647 (6,686/6,961) |
|  | AMR | 35,412 (12,412/23,000) | 2,570 (893/1,677) | 12,864 (4,512/8,352) |
| Inflammatory bowel disease | EUR | 151,238 (2,040/149,198) | 10,780 (136/10,644) | 54,196 (740/53,456) |
|  | AFR | 43,952 (215/43,737) | 3,092 (≤ 20/–) | 15,543 (84/15,459) |
|  | AMR | 41,742 (209/41,533) | 2,999 (≤ 20/–) | 15,108 (85/15,023) |
| Glaucoma (POAG) | EUR | 15,685 (2,142/13,543) | 1,090 (175/915) | 5,522 (844/4,678) |
|  | AFR | 2,555 (1,039/1,516) | 179 (77/102) | 927 (369/558) |
|  | AMR | 2,408 (406/2,002) | 144 (29/115) | 894 (153/741) |
| Prostate cancer | EUR | 59,989 (12,973/47,016) | 4,211 (884/3,327) | 21,365 (4,552/16,813) |
|  | AFR | 17,348 (1,707/15,641) | 1,257 (113/1,144) | 6,091 (615/5,476) |
|  | AMR | 13,499 (1,211/12,288) | 964 (94/870) | 4,882 (485/4,397) |
| Venous thromboembolism | EUR | 134,461 (4,758/129,703) | 9,550 (331/9,219) | 48,095 (1,668/46,427) |
|  | AFR | 39,621 (1,557/38,064) | 2,776 (100/2,676) | 14,018 (564/13,454) |
|  | AMR | 36,254 (845/35,409) | 2,617 (58/2,559) | 13,167 (285/12,882) |
| Height | EUR | 188,543 | 13,455 | 67,288 |
|  | AFR | 58,795 | 4,131 | 20,879 |
|  | AMR | 59,484 | 4,267 | 21,378 |
| Type 2 diabetes | EUR | 156,301 (14,257/142,044) | 11,121 (1,015/10,106) | 55,971 (4,938/51,033) |
|  | AFR | 44,189 (6,023/38,166) | 3,126 (413/2,713) | 15,694 (2,014/13,680) |
|  | AMR | 42,774 (5,181/37,593) | 3,054 (390/2,664) | 15,482 (1,843/13,639) |

**Table S16:**
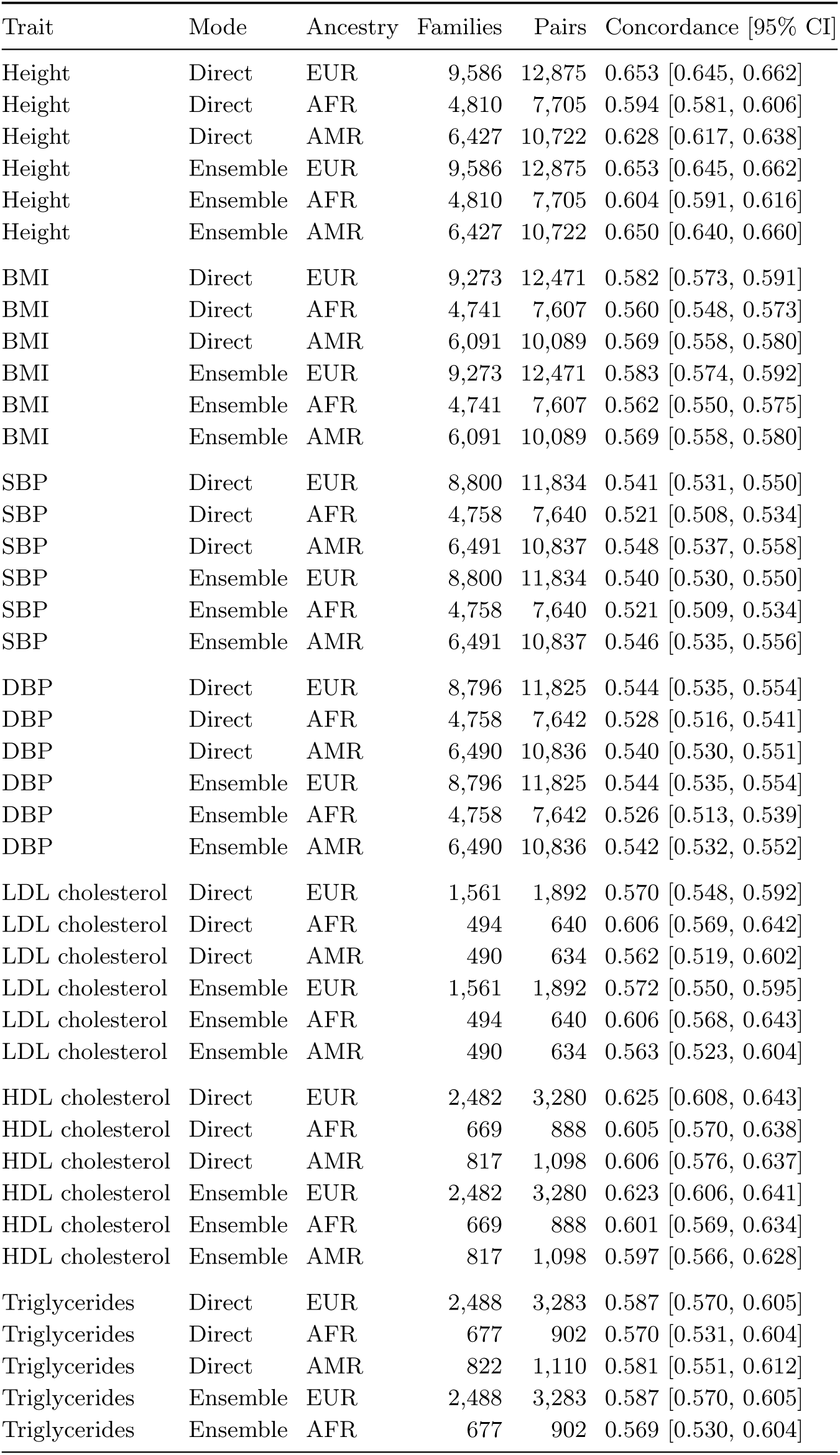
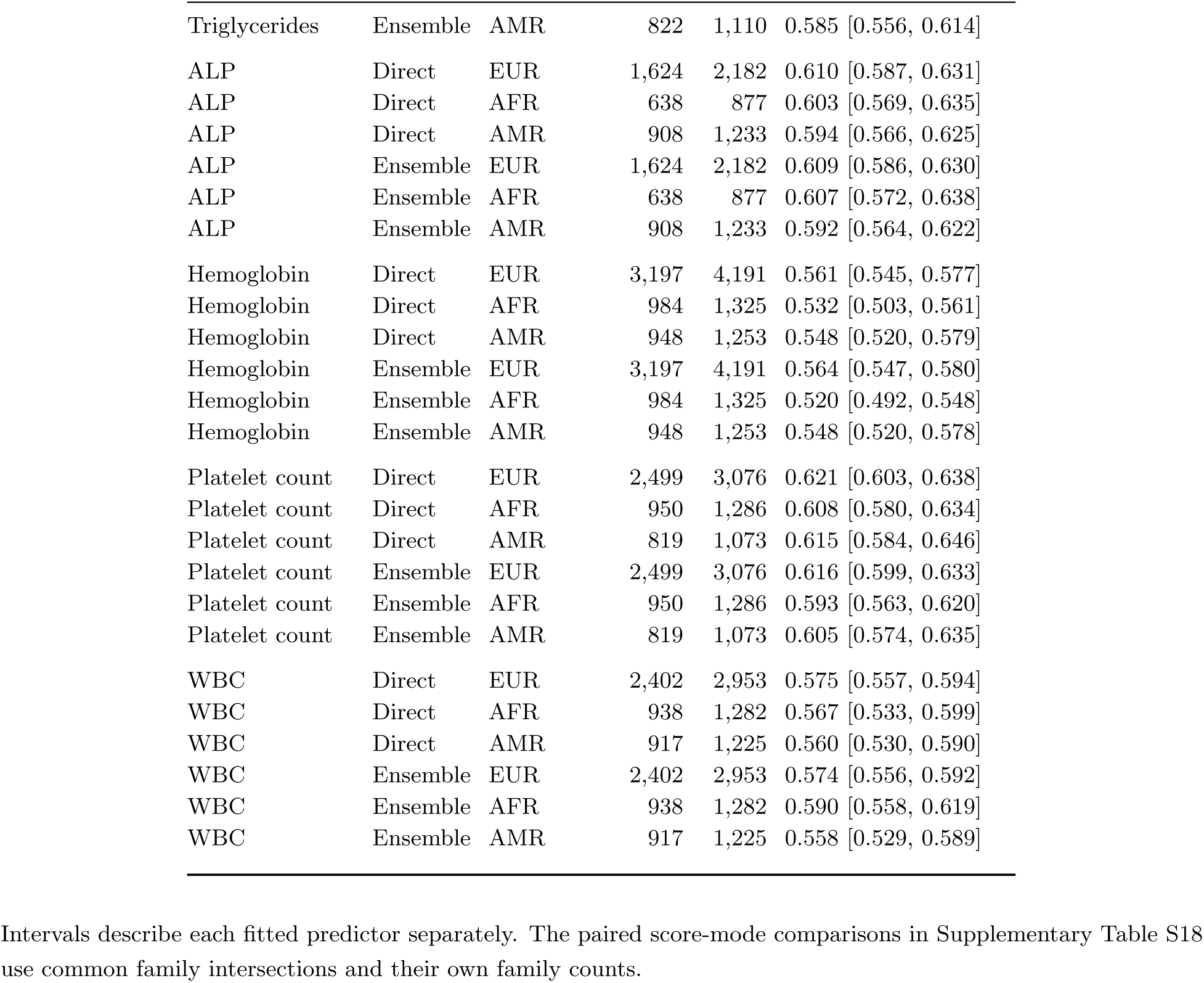
Sibling-ordering concordance for mv-SBayesRC across 11 quantitative traits. Direct denotes the ancestry-matched score. Entries are original-sample pair-weighted concordances with nominal 95% whole-family bootstrap intervals. Concordance compares score ordering with transformed-phenotype ordering; ties contribute 0.5, and chance concordance is 0.5. Counts give contributing families and sibling pairs.

| Trait | Mode | Ancestry | Families | Pairs | Concordance [95% CI] |
|---|---|---|---|---|---|
| Height | Direct | EUR | 9,586 | 12,875 | 0.653 [0.645, 0.662] |
| Height | Direct | AFR | 4,810 | 7,705 | 0.594 [0.581, 0.606] |
| Height | Direct | AMR | 6,427 | 10,722 | 0.628 [0.617, 0.638] |
| Height | Ensemble | EUR | 9,586 | 12,875 | 0.653 [0.645, 0.662] |
| Height | Ensemble | AFR | 4,810 | 7,705 | 0.604 [0.591, 0.616] |
| Height | Ensemble | AMR | 6,427 | 10,722 | 0.650 [0.640, 0.660] |
| BMI | Direct | EUR | 9,273 | 12,471 | 0.582 [0.573, 0.591] |
| BMI | Direct | AFR | 4,741 | 7,607 | 0.560 [0.548, 0.573] |
| BMI | Direct | AMR | 6,091 | 10,089 | 0.569 [0.558, 0.580] |
| BMI | Ensemble | EUR | 9,273 | 12,471 | 0.583 [0.574, 0.592] |
| BMI | Ensemble | AFR | 4,741 | 7,607 | 0.562 [0.550, 0.575] |
| BMI | Ensemble | AMR | 6,091 | 10,089 | 0.569 [0.558, 0.580] |
| SBP | Direct | EUR | 8,800 | 11,834 | 0.541 [0.531, 0.550] |
| SBP | Direct | AFR | 4,758 | 7,640 | 0.521 [0.508, 0.534] |
| SBP | Direct | AMR | 6,491 | 10,837 | 0.548 [0.537, 0.558] |
| SBP | Ensemble | EUR | 8,800 | 11,834 | 0.540 [0.530, 0.550] |
| SBP | Ensemble | AFR | 4,758 | 7,640 | 0.521 [0.509, 0.534] |
| SBP | Ensemble | AMR | 6,491 | 10,837 | 0.546 [0.535, 0.556] |
| DBP | Direct | EUR | 8,796 | 11,825 | 0.544 [0.535, 0.554] |
| DBP | Direct | AFR | 4,758 | 7,642 | 0.528 [0.516, 0.541] |
| DBP | Direct | AMR | 6,490 | 10,836 | 0.540 [0.530, 0.551] |
| DBP | Ensemble | EUR | 8,796 | 11,825 | 0.544 [0.535, 0.554] |
| DBP | Ensemble | AFR | 4,758 | 7,642 | 0.526 [0.513, 0.539] |
| DBP | Ensemble | AMR | 6,490 | 10,836 | 0.542 [0.532, 0.552] |
| LDL cholesterol | Direct | EUR | 1,561 | 1,892 | 0.570 [0.548, 0.592] |
| LDL cholesterol | Direct | AFR | 494 | 640 | 0.606 [0.569, 0.642] |
| LDL cholesterol | Direct | AMR | 490 | 634 | 0.562 [0.519, 0.602] |
| LDL cholesterol | Ensemble | EUR | 1,561 | 1,892 | 0.572 [0.550, 0.595] |
| LDL cholesterol | Ensemble | AFR | 494 | 640 | 0.606 [0.568, 0.643] |
| LDL cholesterol | Ensemble | AMR | 490 | 634 | 0.563 [0.523, 0.604] |
| HDL cholesterol | Direct | EUR | 2,482 | 3,280 | 0.625 [0.608, 0.643] |
| HDL cholesterol | Direct | AFR | 669 | 888 | 0.605 [0.570, 0.638] |
| HDL cholesterol | Direct | AMR | 817 | 1,098 | 0.606 [0.576, 0.637] |
| HDL cholesterol | Ensemble | EUR | 2,482 | 3,280 | 0.623 [0.606, 0.641] |
| HDL cholesterol | Ensemble | AFR | 669 | 888 | 0.601 [0.569, 0.634] |
| HDL cholesterol | Ensemble | AMR | 817 | 1,098 | 0.597 [0.566, 0.628] |
| Triglycerides | Direct | EUR | 2,488 | 3,283 | 0.587 [0.570, 0.605] |
| Triglycerides | Direct | AFR | 677 | 902 | 0.570 [0.531, 0.604] |
| Triglycerides | Direct | AMR | 822 | 1,110 | 0.581 [0.551, 0.612] |
| Triglycerides | Ensemble | EUR | 2,488 | 3,283 | 0.587 [0.570, 0.605] |
| Triglycerides | Ensemble | AFR | 677 | 902 | 0.569 [0.530, 0.604] |
| Triglycerides | Ensemble | AMR | 822 | 1,110 | 0.585 [0.556, 0.614] |
| ALP | Direct | EUR | 1,624 | 2,182 | 0.610 [0.587, 0.631] |
| ALP | Direct | AFR | 638 | 877 | 0.603 [0.569, 0.635] |
| ALP | Direct | AMR | 908 | 1,233 | 0.594 [0.566, 0.625] |
| ALP | Ensemble | EUR | 1,624 | 2,182 | 0.609 [0.586, 0.630] |
| ALP | Ensemble | AFR | 638 | 877 | 0.607 [0.572, 0.638] |
| ALP | Ensemble | AMR | 908 | 1,233 | 0.592 [0.564, 0.622] |
| Hemoglobin | Direct | EUR | 3,197 | 4,191 | 0.561 [0.545, 0.577] |
| Hemoglobin | Direct | AFR | 984 | 1,325 | 0.532 [0.503, 0.561] |
| Hemoglobin | Direct | AMR | 948 | 1,253 | 0.548 [0.520, 0.579] |
| Hemoglobin | Ensemble | EUR | 3,197 | 4,191 | 0.564 [0.547, 0.580] |
| Hemoglobin | Ensemble | AFR | 984 | 1,325 | 0.520 [0.492, 0.548] |
| Hemoglobin | Ensemble | AMR | 948 | 1,253 | 0.548 [0.520, 0.578] |
| Platelet count | Direct | EUR | 2,499 | 3,076 | 0.621 [0.603, 0.638] |
| Platelet count | Direct | AFR | 950 | 1,286 | 0.608 [0.580, 0.634] |
| Platelet count | Direct | AMR | 819 | 1,073 | 0.615 [0.584, 0.646] |
| Platelet count | Ensemble | EUR | 2,499 | 3,076 | 0.616 [0.599, 0.633] |
| Platelet count | Ensemble | AFR | 950 | 1,286 | 0.593 [0.563, 0.620] |
| Platelet count | Ensemble | AMR | 819 | 1,073 | 0.605 [0.574, 0.635] |
| WBC | Direct | EUR | 2,402 | 2,953 | 0.575 [0.557, 0.594] |
| WBC | Direct | AFR | 938 | 1,282 | 0.567 [0.533, 0.599] |
| WBC | Direct | AMR | 917 | 1,225 | 0.560 [0.530, 0.590] |
| WBC | Ensemble | EUR | 2,402 | 2,953 | 0.574 [0.556, 0.592] |
| WBC | Ensemble | AFR | 938 | 1,282 | 0.590 [0.558, 0.619] |
| WBC | Ensemble | AMR | 917 | 1,225 | 0.558 [0.529, 0.589] |

Intervals describe each fitted predictor separately. The paired score-mode comparisons in Supplementary Table S18 use common family intersections and their own family counts.

**Table S17:** Population and within-family associations of mv-SBayesRC across 11 quantitative traits. Direct denotes the ancestry-matched score. Both coefficients use the same standardized score and participants within each trait, ancestry, and scoring mode. Ratio is the within-family coefficient divided by the population coefficient. Brackets show nominal 95% whole-family bootstrap intervals.

| Trait | Mode | Ancestry | *β*<sub>pop</sub> [95% CI] | *β*<sub>within</sub> [95% CI] | Ratio [95% CI] |
|---|---|---|---|---|---|
| Height | Direct | EUR | 0.566 [0.554, 0.578] | 0.483 [0.463, 0.501] | 0.853 [0.821, 0.885] |
| Height | Direct | AFR | 0.342 [0.321, 0.363] | 0.297 [0.270, 0.325] | 0.870 [0.798, 0.946] |
| Height | Direct | AMR | 0.462 [0.446, 0.477] | 0.429 [0.404, 0.453] | 0.929 [0.880, 0.979] |
| Height | Ensemble | EUR | 0.569 [0.557, 0.581] | 0.488 [0.468, 0.506] | 0.857 [0.826, 0.889] |
| Height | Ensemble | AFR | 0.392 [0.372, 0.412] | 0.338 [0.312, 0.364] | 0.862 [0.800, 0.926] |
| Height | Ensemble | AMR | 0.533 [0.518, 0.548] | 0.482 [0.461, 0.505] | 0.905 [0.866, 0.946] |
| BMI | Direct | EUR | 0.382 [0.368, 0.396] | 0.290 [0.268, 0.312] | 0.760 [0.707, 0.813] |
| BMI | Direct | AFR | 0.241 [0.221, 0.261] | 0.215 [0.184, 0.245] | 0.891 [0.779, 1.007] |
| BMI | Direct | AMR | 0.341 [0.324, 0.358] | 0.281 [0.254, 0.309] | 0.826 [0.748, 0.901] |
| BMI | Ensemble | EUR | 0.382 [0.368, 0.396] | 0.290 [0.268, 0.311] | 0.761 [0.708, 0.812] |
| BMI | Ensemble | AFR | 0.243 [0.224, 0.263] | 0.221 [0.191, 0.252] | 0.909 [0.800, 1.023] |
| BMI | Ensemble | AMR | 0.346 [0.329, 0.363] | 0.278 [0.251, 0.305] | 0.804 [0.730, 0.872] |
| SBP | Direct | EUR | 0.174 [0.160, 0.189] | 0.152 [0.126, 0.176] | 0.869 [0.737, 0.992] |
| SBP | Direct | AFR | 0.106 [0.087, 0.126] | 0.118 [0.086, 0.148] | 1.108 [0.852, 1.381] |
| SBP | Direct | AMR | 0.215 [0.198, 0.232] | 0.205 [0.172, 0.239] | 0.954 [0.816, 1.094] |
| SBP | Ensemble | EUR | 0.177 [0.162, 0.191] | 0.154 [0.129, 0.179] | 0.873 [0.743, 0.993] |
| SBP | Ensemble | AFR | 0.111 [0.093, 0.131] | 0.116 [0.083, 0.147] | 1.038 [0.793, 1.300] |
| SBP | Ensemble | AMR | 0.216 [0.199, 0.233] | 0.201 [0.170, 0.232] | 0.931 [0.802, 1.063] |
| DBP | Direct | EUR | 0.179 [0.164, 0.193] | 0.157 [0.132, 0.180] | 0.875 [0.752, 0.993] |
| DBP | Direct | AFR | 0.108 [0.088, 0.127] | 0.121 [0.089, 0.152] | 1.119 [0.853, 1.400] |
| DBP | Direct | AMR | 0.242 [0.225, 0.259] | 0.200 [0.166, 0.235] | 0.829 [0.699, 0.958] |
| DBP | Ensemble | EUR | 0.180 [0.166, 0.195] | 0.158 [0.133, 0.182] | 0.878 [0.757, 0.996] |
| DBP | Ensemble | AFR | 0.108 [0.089, 0.127] | 0.121 [0.090, 0.153] | 1.121 [0.852, 1.402] |
| DBP | Ensemble | AMR | 0.242 [0.225, 0.259] | 0.199 [0.166, 0.231] | 0.821 [0.695, 0.947] |
| LDL cholesterol | Direct | EUR | 0.233 [0.201, 0.264] | 0.259 [0.201, 0.317] | 1.112 [0.893, 1.343] |
| LDL cholesterol | Direct | AFR | 0.279 [0.219, 0.339] | 0.317 [0.226, 0.408] | 1.136 [0.847, 1.454] |
| LDL cholesterol | Direct | AMR | 0.248 [0.192, 0.303] | 0.264 [0.160, 0.366] | 1.064 [0.695, 1.459] |
| LDL cholesterol | Ensemble | EUR | 0.233 [0.201, 0.264] | 0.260 [0.202, 0.317] | 1.117 [0.903, 1.345] |
| LDL cholesterol | Ensemble | AFR | 0.276 [0.217, 0.336] | 0.337 [0.245, 0.429] | 1.220 [0.922, 1.560] |
| LDL cholesterol | Ensemble | AMR | 0.247 [0.191, 0.301] | 0.270 [0.165, 0.372] | 1.093 [0.716, 1.496] |
| HDL cholesterol | Direct | EUR | 0.382 [0.355, 0.408] | 0.368 [0.329, 0.406] | 0.963 [0.870, 1.061] |
| HDL cholesterol | Direct | AFR | 0.291 [0.236, 0.345] | 0.313 [0.229, 0.401] | 1.076 [0.822, 1.351] |
| HDL cholesterol | Direct | AMR | 0.399 [0.355, 0.442] | 0.381 [0.310, 0.452] | 0.956 [0.803, 1.110] |
| HDL cholesterol | Ensemble | EUR | 0.381 [0.355, 0.408] | 0.366 [0.327, 0.404] | 0.959 [0.867, 1.058] |
| HDL cholesterol | Ensemble | AFR | 0.290 [0.233, 0.342] | 0.315 [0.235, 0.405] | 1.089 [0.851, 1.366] |
| HDL cholesterol | Ensemble | AMR | 0.396 [0.353, 0.440] | 0.381 [0.308, 0.451] | 0.960 [0.800, 1.119] |
| Triglycerides | Direct | EUR | 0.322 [0.296, 0.348] | 0.290 [0.248, 0.330] | 0.899 [0.785, 1.012] |
| Triglycerides | Direct | AFR | 0.240 [0.184, 0.295] | 0.258 [0.176, 0.344] | 1.076 [0.758, 1.413] |
| Triglycerides | Direct | AMR | 0.344 [0.300, 0.391] | 0.291 [0.222, 0.361] | 0.845 [0.660, 1.038] |
| Triglycerides | Ensemble | EUR | 0.321 [0.294, 0.346] | 0.288 [0.245, 0.328] | 0.900 [0.786, 1.015] |
| Triglycerides | Ensemble | AFR | 0.239 [0.183, 0.295] | 0.257 [0.176, 0.343] | 1.078 [0.760, 1.421] |
| Triglycerides | Ensemble | AMR | 0.336 [0.290, 0.382] | 0.265 [0.198, 0.331] | 0.790 [0.612, 0.971] |
| ALP | Direct | EUR | 0.316 [0.284, 0.349] | 0.365 [0.319, 0.416] | 1.155 [1.012, 1.310] |
| ALP | Direct | AFR | 0.300 [0.248, 0.349] | 0.306 [0.215, 0.401] | 1.021 [0.763, 1.294] |
| ALP | Direct | AMR | 0.368 [0.330, 0.409] | 0.346 [0.279, 0.414] | 0.939 [0.769, 1.111] |
| ALP | Ensemble | EUR | 0.316 [0.284, 0.349] | 0.364 [0.318, 0.415] | 1.151 [1.009, 1.308] |
| ALP | Ensemble | AFR | 0.300 [0.248, 0.350] | 0.304 [0.214, 0.401] | 1.015 [0.752, 1.297] |
| ALP | Ensemble | AMR | 0.369 [0.331, 0.411] | 0.342 [0.275, 0.410] | 0.926 [0.760, 1.096] |
| Hemoglobin | Direct | EUR | 0.206 [0.181, 0.229] | 0.223 [0.184, 0.263] | 1.085 [0.910, 1.268] |
| Hemoglobin | Direct | AFR | 0.152 [0.108, 0.197] | 0.097 [0.026, 0.173] | 0.636 [0.195, 1.082] |
| Hemoglobin | Direct | AMR | 0.187 [0.143, 0.230] | 0.183 [0.109, 0.258] | 0.978 [0.625, 1.362] |
| Hemoglobin | Ensemble | EUR | 0.206 [0.181, 0.230] | 0.227 [0.187, 0.268] | 1.100 [0.925, 1.281] |
| Hemoglobin | Ensemble | AFR | 0.125 [0.081, 0.169] | 0.080 [0.006, 0.158] | 0.639 [0.061, 1.212] |
| Hemoglobin | Ensemble | AMR | 0.179 [0.134, 0.223] | 0.180 [0.106, 0.255] | 1.003 [0.626, 1.421] |
| Platelet count | Direct | EUR | 0.360 [0.336, 0.385] | 0.377 [0.336, 0.421] | 1.048 [0.949, 1.156] |
| Platelet count | Direct | AFR | 0.241 [0.198, 0.285] | 0.288 [0.224, 0.353] | 1.194 [0.948, 1.478] |
| Platelet count | Direct | AMR | 0.355 [0.313, 0.397] | 0.378 [0.314, 0.451] | 1.064 [0.888, 1.261] |
| Platelet count | Ensemble | EUR | 0.360 [0.336, 0.384] | 0.377 [0.335, 0.420] | 1.048 [0.946, 1.153] |
| Platelet count | Ensemble | AFR | 0.241 [0.200, 0.283] | 0.285 [0.221, 0.350] | 1.181 [0.931, 1.473] |
| Platelet count | Ensemble | AMR | 0.352 [0.309, 0.395] | 0.365 [0.299, 0.438] | 1.038 [0.863, 1.229] |
| WBC | Direct | EUR | 0.265 [0.236, 0.293] | 0.242 [0.194, 0.292] | 0.913 [0.758, 1.089] |
| WBC | Direct | AFR | 0.325 [0.283, 0.366] | 0.309 [0.245, 0.373] | 0.950 [0.772, 1.147] |
| WBC | Direct | AMR | 0.282 [0.236, 0.328] | 0.274 [0.203, 0.341] | 0.970 [0.737, 1.205] |
| WBC | Ensemble | EUR | 0.267 [0.238, 0.294] | 0.245 [0.197, 0.295] | 0.920 [0.764, 1.095] |
| WBC | Ensemble | AFR | 0.350 [0.308, 0.391] | 0.339 [0.275, 0.403] | 0.968 [0.801, 1.151] |
| WBC | Ensemble | AMR | 0.286 [0.238, 0.332] | 0.276 [0.207, 0.344] | 0.966 [0.729, 1.200] |

Models adjust for age and sex. The within-family coefficient measures association with deviations from the family-mean score. Ratios summarize changes in association magnitude. Intervals describe each coefficient and ratio separately.

**Table S18:** Paired ancestry-matched-minus-ensemble concordance for mv-SBayesRC. The 33 comparisons cover 11 quantitative traits in EUR, AFR, and AMR. Direct denotes the ancestry-matched score. Direct, ensemble, and difference columns show original-sample estimates; negative differences favor the ensemble. Each comparison uses a common family intersection and 2,000 identical family-level bootstrap resamples; ties contribute 0.5. Nominal 95% percentile intervals are conditional on fitted predictors. *p*_win_ is the fraction of positive direct-minus-ensemble bootstrap differences. Family counts are specific to this paired analysis and can differ from the marginal counts in Supplementary Table S16.

| Trait | Anc. | Direct | Ensemble | Diff | 95% CI | *p*<sub>win</sub> | Families |
|---|---|---|---|---|---|---|---|
| ALP | AFR | 0.6032 | 0.6066 | -0.0034 | [-0.0171, +0.0106] | 0.286 | 638 |
| ALP | AMR | 0.5945 | 0.5921 | +0.0024 | [-0.0114, +0.0157] | 0.613 | 908 |
| ALP | EUR | 0.6095 | 0.6091 | +0.0005 | [-0.0066, +0.0078] | 0.522 | 1,624 |
| BMI | AFR | 0.5599 | 0.5624 | -0.0025 | [-0.0102, +0.0051] | 0.255 | 4,741 |
| BMI | AMR | 0.5694 | 0.5689 | +0.0005 | [-0.0050, +0.0060] | 0.590 | 6,091 |
| BMI | EUR | 0.5819 | 0.5833 | -0.0014 | [-0.0044, +0.0015] | 0.178 | 9,273 |
| DBP | AFR | 0.5280 | 0.5262 | +0.0018 | [-0.0030, +0.0067] | 0.773 | 4,758 |
| DBP | AMR | 0.5403 | 0.5420 | -0.0018 | [-0.0066, +0.0032] | 0.230 | 6,489 |
| DBP | EUR | 0.5443 | 0.5441 | +0.0002 | [-0.0027, +0.0032] | 0.533 | 8,795 |
| HDL | AFR | 0.6047 | 0.6014 | +0.0034 | [-0.0150, +0.0214] | 0.615 | 669 |
| HDL | AMR | 0.6056 | 0.5965 | +0.0091 | [-0.0065, +0.0243] | 0.864 | 816 |
| HDL | EUR | 0.6250 | 0.6235 | +0.0015 | [-0.0043, +0.0071] | 0.686 | 2,482 |
| Height | AFR | 0.5936 | 0.6035 | -0.0099 | [-0.0202, -0.0004] | 0.020 | 4,809 |
| Height | AMR | 0.6275 | 0.6505 | -0.0229 | [-0.0314, -0.0148] | 0.000 | 6,427 |
| Height | EUR | 0.6531 | 0.6534 | -0.0003 | [-0.0049, +0.0040] | 0.417 | 9,585 |
| Hemoglobin | AFR | 0.5321 | 0.5200 | +0.0121 | [-0.0077, +0.0311] | 0.874 | 984 |
| Hemoglobin | AMR | 0.5483 | 0.5483 | +0.0000 | [-0.0127, +0.0120] | 0.460 | 948 |
| Hemoglobin | EUR | 0.5612 | 0.5636 | -0.0024 | [-0.0086, +0.0036] | 0.205 | 3,197 |
| LDL | AFR | 0.6062 | 0.6062 | +0.0000 | [-0.0159, +0.0182] | 0.466 | 494 |
| LDL | AMR | 0.5615 | 0.5631 | -0.0016 | [-0.0095, +0.0064] | 0.278 | 490 |
| LDL | EUR | 0.5703 | 0.5724 | -0.0021 | [-0.0079, +0.0036] | 0.191 | 1,561 |
| Platelets | AFR | 0.6081 | 0.5925 | +0.0156 | [+0.0000, +0.0320] | 0.972 | 950 |
| Platelets | AMR | 0.6151 | 0.6048 | +0.0103 | [-0.0057, +0.0257] | 0.880 | 819 |
| Platelets | EUR | 0.6209 | 0.6164 | +0.0046 | [-0.0027, +0.0122] | 0.880 | 2,499 |
| SBP | AFR | 0.5207 | 0.5214 | -0.0007 | [-0.0077, +0.0068] | 0.430 | 4,756 |
| SBP | AMR | 0.5482 | 0.5456 | +0.0026 | [-0.0036, +0.0089] | 0.789 | 6,490 |
| SBP | EUR | 0.5412 | 0.5405 | +0.0007 | [-0.0032, +0.0045] | 0.611 | 8,800 |
| Triglycerides | AFR | 0.5698 | 0.5687 | +0.0011 | [-0.0043, +0.0067] | 0.597 | 677 |
| Triglycerides | AMR | 0.5811 | 0.5847 | -0.0036 | [-0.0196, +0.0131] | 0.338 | 822 |
| Triglycerides | EUR | 0.5873 | 0.5873 | +0.0000 | [-0.0059, +0.0060] | 0.468 | 2,488 |
| WBC | AFR | 0.5671 | 0.5897 | -0.0226 | [-0.0444, -0.0016] | 0.018 | 938 |
| WBC | AMR | 0.5600 | 0.5584 | +0.0016 | [-0.0110, +0.0147] | 0.564 | 917 |
| WBC | EUR | 0.5753 | 0.5740 | +0.0014 | [-0.0051, +0.0079] | 0.638 | 2,402 |

**Table S19:** Paired cross-method sibling concordance for height and T2D. The 18 contrasts use the common family intersection across five predictors within each trait–ancestry cell. Concordance is pair-weighted, with half-credit for ties; height evaluates transformed-phenotype ordering and T2D evaluates case–control ordering. The count column gives families above sibling pairs. Each comparison shows the original-sample concordance difference (mv-SBayesRC minus comparator), its nominal 95% percentile interval, and the positive-difference bootstrap fraction *p*_win_. Intervals use 2,000 identical family-level resamples, conditional on fitted predictors. Bold centers have intervals excluding zero. JointPRS was evaluated here only as an ancestry-matched score.

| Trait | Anc. | Families<br>Pairs | mv matched −<br>independent matched | mv matched −<br>JointPRS matched | mv ensemble −<br>independent ensemble |
|---|---|---|---|---|---|
| Height | EUR | 9,585<br>12,875 | +0.0020<br>[-0.0012, +0.0051]<br>*p*<sub>win</sub> = 0.8900 | +0.0047<br>[-0.0015, +0.0107]<br>*p*<sub>win</sub> = 0.9310 | +0.0019<br>[-0.0016, +0.0057]<br>*p*<sub>win</sub> = 0.8350 |
| Height | AFR | 4,809<br>7,705 | +0.0056<br>[-0.0013, +0.0121]<br>*p*<sub>win</sub> = 0.9470 | -0.0083<br>[-0.0185, +0.0014]<br>*p*<sub>win</sub> = 0.0515 | +0.0013<br>[-0.0056, +0.0085]<br>*p*<sub>win</sub> = 0.6305 |
| Height | AMR | 6,427<br>10,722 | **+0.0076**<br>[+0.0019, +0.0136]<br>*p*<sub>win</sub> = 0.9955 | **-0.0160**<br>[-0.0239, -0.0076]<br>*p*<sub>win</sub> = 0.0000 | -0.0002<br>[-0.0048, +0.0044]<br>*p*<sub>win</sub> = 0.4655 |
| T2D | EUR | 1,088<br>1,312 | +0.0145<br>[-0.0054, +0.0360]<br>*p*<sub>win</sub> = 0.9150 | +0.0168<br>[-0.0053, +0.0391]<br>*p*<sub>win</sub> = 0.9165 | +0.0053<br>[-0.0159, +0.0271]<br>*p*<sub>win</sub> = 0.6795 |
| T2D | AFR | 677<br>940 | -0.0021<br>[-0.0402, +0.0358]<br>*p*<sub>win</sub> = 0.4580 | -0.0074<br>[-0.0406, +0.0275]<br>*p*<sub>win</sub> = 0.3335 | **-0.0426**<br>[-0.0723, -0.0138]<br>*p*<sub>win</sub> = 0.0020 |
| T2D | AMR | 817<br>1,130 | +0.0319<br>[-0.0018, +0.0663]<br>*p*<sub>win</sub> = 0.9675 | +0.0230<br>[-0.0054, +0.0509]<br>*p*<sub>win</sub> = 0.9415 | +0.0097<br>[-0.0139, +0.0352]<br>*p*<sub>win</sub> = 0.7610 |

Matched denotes the ancestry-matched score; the independent ensemble implements the SBayesRC-multi strategy. Denominators are specific to this common-family analysis.

**Table S20:** Training-resource estimates across the 19 benchmark endpoints. Values are arithmetic means across endpoints, in vCPU-weighted hours per endpoint. The groups use different timing and unsuccessful-attempt conventions.

| **Configuration** | **Mean weighted hours** | **Counted stages per endpoint** |
|---|---|---|
| **A. Fitting-process timing** |  |  |
| mv-SBayesRC | 46.56 | One joint EUR/AFR/AMR fit; 64 configured vCPUs. |
| Independent SBayesRC | 63.92 | Three ancestry-specific fits; 32 configured vCPUs per fit. |
| **B. Cloud-task timing** |  |  |
| LDpred2 stage | 18.98 | LDpred2 stage of the MUSSEL pipeline. |
| MUSSEL excluding LDpred2 | 81.23 | Multivariate fitting and Batch ensemble stages. |
| JointPRS | 696.38 | Fitting for the EUR/AFR/AMR configuration. |
| SDPRX | 796.31 | EUR–AFR and EUR–AMR fits, summed. |
| PRS-CSx | 749.16 | Fitting for the EUR/AFR/AMR configuration. |
| MIXPRS fission refits | 1338.46 | Sixteen refits: four replicates × two methods (JointPRS and SDPRX) × two targets (AFR and AMR). |

**A.** Successful fitting-process hours are multiplied by configured vCPUs. The joint fit is counted once for its three ancestry-specific outputs.
**B.** Summed task-running hours are multiplied by configured machine vCPUs. Task-running time excludes queueing, pending, and retry gaps.

**Table S21:** Case and measurement concept IDs for the 21 study traits. Entries give the OMOP concepts defining quantitative measurements or disease cases. Root concepts include descendants where indicated. Breast cancer used the same case concepts in discovery and evaluation; the distinct glaucoma concept definitions are labeled separately within its row.

| Phenotype | Case or measurement concept IDs (OMOP) |
|---|---|
| **A. Quantitative phenotypes** |  |
| Alkaline phosphatase | 3035995. |
| Body mass index | 3038553. |
| Diastolic blood pressure | 3012888. |
| HDL cholesterol | 3007070. |
| Hemoglobin | 3000963. |
| LDL cholesterol | 3028288. |
| Platelet count | 3024929. |
| Systolic blood pressure | 3004249. |
| Triglycerides | 3022192. |
| White blood cell count | 3000905. |
| Standing height | 3036277. |
| **B. Disease phenotypes** |  |
| Atrial fibrillation | 313217, 314665, 605092, 4117112, 4119601, 4119602, 4137382, 4139517, 4141360, 4146580, 4154290, 4199501, 4232691, 4232697, 36712986, 36714994, 37168922, 37170582, 37171038, 37172212, 37172244, 37395821, 37395937, 42539346, 42689664, 44782442, and 45768480. |
| Breast cancer | 133711, 137809, 432263, 432845, 433148, 436353, 440956, 441515, 442127, 759932, 759933, 761170, 765123, 4091464, 4091465, 4091466, 4091467, 4092511, 4092512, 4095740, 4095741, 4157332, 4246036, 36402993, 36403075, 36517460, 36517509, 36517515, 36517806, 36517996, 36518002, 36518332, 36518576, 36518802, 36520200, 36520783, 36521490, 36521708, 36521743, 36522135, 36522597, 36522605, 36522838, 36523238, 36523456, 36523513, 36523586, 36523645, 36523688, 36523859, 36524088, 36524161, 36525094, 36525641, 36525676, 36525707, 36525748, 36526585, 36527177, 36527390, 36527656, 36528520, 36528635, 36528685, 36529601, 36529700, 36530281, 36530356, 36530388, 36530409, 36530435, 36530498, 36530708, 36531090, 36531354, 36531426, 36531652, 36532344, 36532444, 36532451, 36532695, 36532838, 36533887, 36534084, 36534130, 36534279, 36536105, 36536346, 36536630, 36536968, 36537556, 36538039, 36538045, 36538093, 36538776, 36538924, 36538949, 36539400, 36539962, 36540505, 36540867, 36540965, 36541084, 36541280, 36541476, 36541792, 36541890, 36542159, 36542372, 36542432, 36542493, 36542809, 36543218, 36543496, 36543766, 36543781, 36543906, 36544024, 36544249, 36544449, 36544796, 36545441, 36545927, 36546031, 36546372, 36546405, 36547138, 36547472, 36547912, 36548236, 36548604, 36549874, 36550109, 36550313, 36550519, 36550807, 36551299, 36551719, 36551860, 36552133, 36552161, 36552167, 36552573, 36553240, 36553345, 36553527, 36553810, 36553938, 36553980, 36554216, 36554300, 36554533, 36554750, 36554874, 36555654, 36555657, 36556060, 36556222, 36556445, 36556821, 36557153, 36557205, 36557226, 36557230, 36557277, 36557321, 36557877, 36559780, 36559859, 36559944, 36560055, 36560424, 36561380, 36561381, 36562037, 36562231, 36562484, 36562616, 36563045, 36563176, 36563615, 36563848, 36563907, 36564008, 36564200, 36564604, 36564713, 36565000, 36565551, 36566123, 36566267, 36566310, 36566588, 36566773, 36566941, 36567217, 36567418, 36567537, 36567866, 36567991, 36568025, 36684817, 36684818, 36684819, 36684820, 36684821, 36712719, 36712720, 36712721, 36712722, 36712723, 36712724, 36712725, 36712738, 36712739, 36712934, 36717260, 37016439, 37018660, 37208322, 37208324, 37208325, 37208326, 37208328, 37208329, 40486563, 40486565, 40489485, 40489897, 40489927, 40489928, 40489942, 40489945, 40492507, 42512247, 42512452, 42512503, 42512576, 42512817, 42512849, 42512881, 44499448, 44499538, 44499675, 44499753, 44499790, 44499805, 44500370, 44500439, 44500441, 44500599, 44500882, 44500940, 44501583, 44501805, and 44501894. |
| Coronary artery disease | 312327, 314666, 315286, 316995, 317576, 319039, 319844, 321318, 434376, 436706, 438170, 438172, 438438, 438447, 439693, 441579, 604179, 604425, 604427, 604429, 604430, 606159, 608952, 608953, 609068, 609083, 609191, 761736, 764123, 765132, 1244910, 3654465, 3654466, 3654467, 3655133, 3661502, 3661503, 3661504, 3661520, 3661524, 3661547, 3661641, 3661642, 3661643, 3661644, 3661645, 3661646, 4030582, 4046022, 4048534, 4051874, 4080593, 4108215, 4108217, 4108218, 4108219, 4108220, 4108669, 4108677, 4108678, 4108679, 4108680, 4119613, 4119947, 4119949, 4119950, 4119951, 4121467, 4121468, 4124686, 4124687, 4126801, 4134723, 4138833, 4147223, 4151046, 4153091, 4155007, 4155962, 4168972, 4170094, 4175846, 4178129, 4178622, 4179525, 4185932, 4200113, 4206867, 4207921, 4209308, 4209541, 4215140, 4215259, 4242670, 4243372, 4265210, 4267568, 4270024, 4275436, 4296653, 4303359, 4304192, 4322145, 4324413, 4329847, 35610087, 35610089, 35610091, 35610093, 35611570, 35611571, 35615053, 36712982, 36712983, 36712985, 37016181, 37017177, 37109910, 37109911, 37109912, 37155849, 37160779, 37160791, 37163019, 37163020, 37163022, 37163023, 37163068, 37163084, 37163285, 37163289, 37163290, 37169262, 37172157, 37172159, 37172160, 37172162, 37172163, 37209632, 37309626, 37309630, 37309713, 37311078, 37311079, 37312532, 40481919, 42537536, 43020460, 43020660, 44782712, 44782769, 44784623, 45766075, 45766076, 45766113, 45766114, 45766115, 45766116, 45766150, 45766151, 45766165, 45766214, 45766238, 45766241, 45771322, 45771327, 45773170, 46269996, 46270158, 46270159, 46270160, 46270161, 46270162, 46270163, 46270164, 46273495, and 46274044. |
| Gout | 440674 and its descendants. |
| Hypertension | 312648, 317898, 320128, 4034031, 4058987, 4083723, 4148205, 4159755, 4180283, 4215640, 4217486, 4263067, 4269358, 4302591, 4321603, and 45757787. |
| Inflammatory bowel disease | 77317, 78799, 81893, 194077, 194684, 195575, 195585, 201606, 602593, 602594, 602607, 1340297, 1340490, 1340491, 3184226, 4025853, 4029372, 4031048, 4055020, 4055884, 4086978, 4122617, 4142544, 4166480, 4177488, 4187900, 4210469, 4212991, 4212992, 4239382, 4242392, 4244235, 4246693, 4259504, 4264850, 4266370, 4301738, 4302002, 4323289, 4340114, 4341633, 4342643, 4342656, 36686095, 36715915, 36716695, 36716986, 37116446, 40479837, 40479839, 40481367, 40482241, 40482865, 42537666, 44783784, 46269838, 46269848, 46269878, 46269883, 46269888, 46269951, and 46274073. |
| Glaucoma (POAG) | Discovery self-report value-source concept: 43528731.<br>Evaluation condition roots: 435262 and 441561, including their descendants. |
| Prostate cancer | Condition concepts: 200962, 764971, 1553133, 4082919, 4116087, 4141960, 4161028, 4163261, 4164017, 4200890, 4288534, 36517801, 36519069, 36519743, 36520216, 36520903, 36524677, 36528487, 36529044, 36529897, 36530505, 36531450, 36532395, 36532454, 36533689, 36534013, 36534105, 36535056, 36535925, 36538788, 36539709, 36540664, 36543315, 36543338, 36543398, 36544659, 36545616, 36547882, 36550033, 36550618, 36550817, 36551411, 36552560, 36552590, 36553778, 36554023, 36554139, 36554370, 36555690, 36556099, 36557451, 36559535, 36559613, 36560590, 36563396, 36564577, 36566340, 36566722, 36567202, 36684947, 36712762, 36716186, 37016740, 37208188, 37311236, 37311683, 37395835, 42512260, 42512655, 42512952, 44499514, 44499641, 44499712, 44499734, 44499820, 44499864, 44500341, 44500459, 44500494, 44500595, 44500716, 44500734, 44501195, 44501350, 44501528, 44501627, 44502000, 44502035, 44502766, 44503133, 44503145, 44503555, and 44503558.<br>History observation concepts: 3368687, 4180749, 43054928, 44820371, and 45600358.<br>Self-report observation pair: 836780/43529733. |
| Venous thromboembolism | 433545, 435026, 435885, 435887, 436768, 437060, 437948, 438820, 440417, 442050, 442051, 442055, 443537, 606774, 608831, 608832, 618482, 618678, 618681, 618687, 619946, 760875, 760876, 760877, 761013, 761026, 761415, 761416, 761439, 761440, 761441, 761444, 761445, 761446, 761447, 761448, 761449, 761450, 761461, 761462, 761928, 761980, 762004, 762005, 762006, 762007, 762008, 762009, 762010, 762011, 762012, 762013, 762014, 762015, 762016, 762017, 762018, 762019, 762020, 762021, 762022, 762023, 762024, 762025, 762026, 762027, 762028, 762029, 762148, 762417, 762418, 762419, 762420, 762421, 762422, 763941, 763942, 764016, 765152, 765153, 765154, 765155, 765156, 765229, 765537, 765538, 765539, 765540, 765541, 765542, 765543, 765544, 765545, 765546, 765922, 1244117, 1244504, 1244505, 1245579, 1245858, 1245911, 1246043, 3655209, 3655210, 3655221, 4028057, 4046884, 4119607, 4119760, 4120091, 4133004, 4133975, 4181315, 4207899, 4219469, 4236271, 4240832, 4269051, 4281689, 4284538, 4309333, 4322565, 35615030, 35615031, 35615034, 35615035, 35616025, 35616026, 35616027, 35616028, 36712971, 37016922, 37109253, 37109911, 37163011, 37163260, 37163265, 37163283, 37165995, 37169249, 37169260, 37169261, 37173265, 40478951, 40480461, 40480555, 43530605, 43530934, 43531681, 44782421, 44782732, 44782734, 44782735, 44782736, 44782737, 44782738, 44782739, 44782740, 44782741, 44782742, 44782743, 44782744, 44782745, 44782746, 44782747, 44782748, 44782751, 44782752, 44782755, 44782761, 44782765, 44782766, 44782767, 45757145, 45768439, 45773536, 46270070, 46270071, 46271548, 46271900, 46285904, and 46285905. |
| Type 2 diabetes | 201826 and its descendants. |

**Table S22:** Representative fitting settings and LD reference resources for the external comparators. The resources were used for chromosome-specific fits across the 22 autosomes and 19 benchmark endpoints. Predictor combinations and target-ancestry availability are defined in Table S1.

| **Method** | **GWAS ancestries and stage** | **LD reference** | **Fitting settings** |
|---|---|---|---|
| PRS-CSx | EUR, AFR, AMR<sup>a</sup> | Published UK Biobank HapMap3 resource | *ϕ* = 0.01; 3,000 iterations;<br>1,500 burn-in; thinning interval 5;<br>4 threads. |
| JointPRS | EUR, AFR, AMR<sup>a</sup> | Published UK Biobank HapMap3 resource | *ϕ* = auto; 3,000 iterations;<br>1,500 burn-in; thinning interval 5;<br>4 threads.<br>rho_constraints=[1.0, 1.0, 1.0]. |
| SDPRX | EUR–AFR and EUR–AMR pairwise fits | 1000 Genomes HapMap3 pairwise resource | 1,000 total iterations; 200 burn-in;<br>*ρ* = 0.8;<br>*c*<sub>1</sub> = 1.0; *c*<sub>2</sub> = 1.0;<br>force_shared=true;<br>4 threads. |
| MUSSEL | EUR, AFR, AMR<br>Multivariate fit | All of Us HapMap3 intersection resource for MUSSEL | 4 cores. LDpred2 heritability multipliers {0.3, 0.7, 1.0, 1.4}; 21 causal-SNP proportions in [10<sup>−5</sup>, 1]; sparse=0. SuperLearner: SL.glmnet, SL.ridge, SL.lm.<sup>b</sup> |

<sup>a</sup>PRS-CSx and JointPRS used the same published UK Biobank LD resource, with method-specific variant retention and LD processing. MUSSEL used LD from the All of Us discovery cohorts.
SDPRX averages 800 post-burn effect draws; force\_shared specifies shared mixture membership while allowing ancestry-specific effects. The JointPRS rho\_constraints vector specifies correlation constraints.
<sup>b</sup>The listed MUSSEL grid and SuperLearner library define the native predictor. The calibrated benchmark additionally regressed the available MUSSEL and LDpred2 scores on the phenotype. Quantitative comparator combinations fitted OLS coefficients on raw scores; binary combinations fitted logistic coefficients on standardized scores and rescaled them to raw units for the linear predictor.
**Sample-size inputs.** PRS-CSx and JointPRS used total discovery GWAS sample sizes as ancestry-specific n\_gwas arguments. SDPRX used total N1/N2 and per-variant N. MUSSEL supplied total counts in n\_eff, including for binary traits, differing from its documented effective-sample-size convention (Section A.10). MIXPRS refits used the target-ancestry fission-training sample size under the 3:1 train/tune allocation; other ancestries retained their full discovery sample sizes after variant pruning.

**Table S23:**
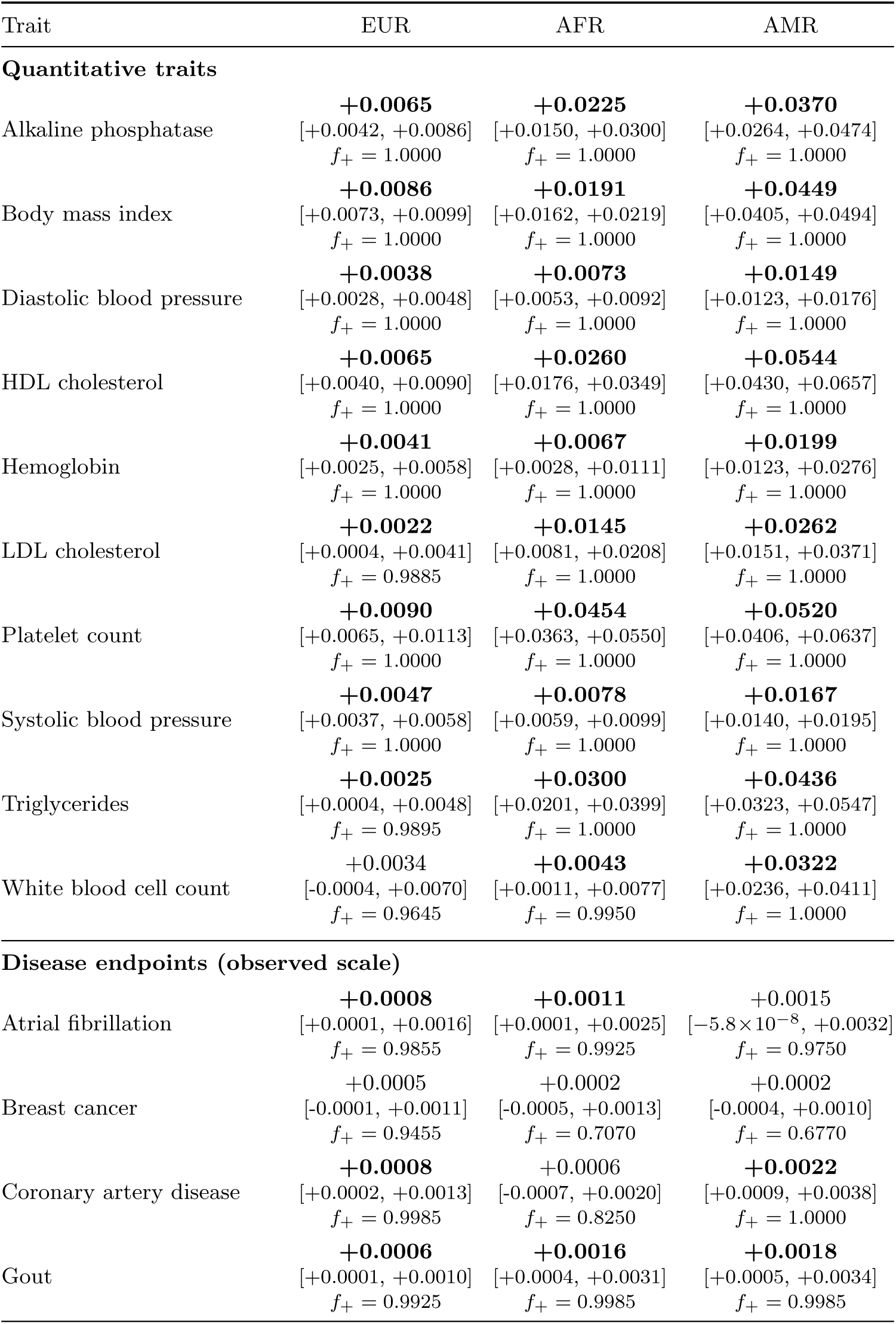
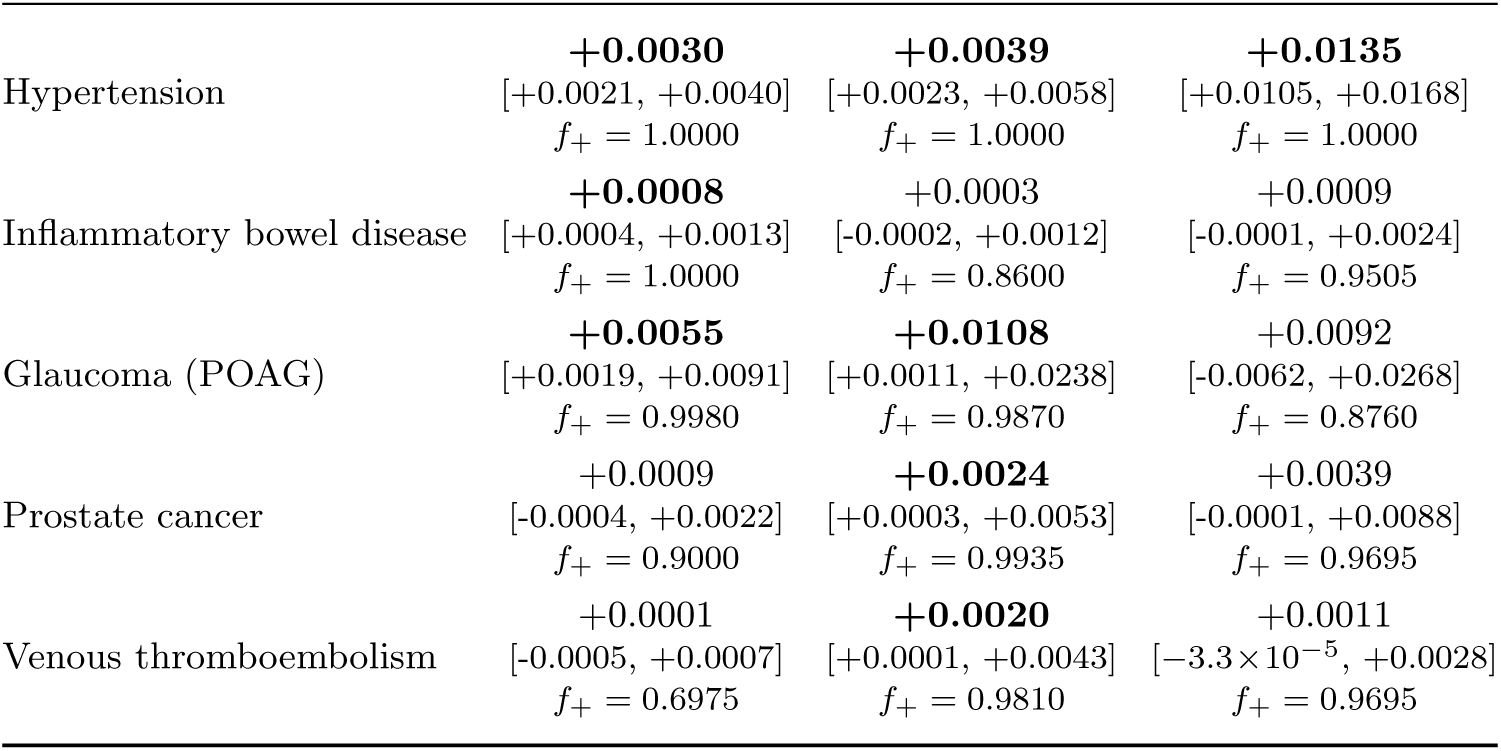
Paired ancestry-matched prediction differences across the 19-endpoint benchmark. Entries show bootstrap-mean differences in incremental explained variance (mv-SBayesRC minus independent SBayesRC), nominal 95% percentile intervals, and positive-difference fractions. Binary results use the observed-scale incremental *R*^2^; liability-scale results are separate. Both predictors use the score corresponding to the target ancestry. Intervals use 2,000 common evaluation-family resamples conditional on fitted scores. *f*_+_ is the fraction of resamples with a positive difference. Bold means have intervals excluding zero at full precision. Values are rounded to four decimals, except nonzero limits that would round to zero, which use scientific notation. Original-sample point estimates appear in the marginal performance tables.

| Trait | EUR | AFR | AMR |
|---|---|---|---|
| **Quantitative traits** |  |  |  |
| Alkaline phosphatase | **+0.0065**<br>[+0.0042, +0.0086]<br>*f*<sub>+</sub> = 1.0000 | **+0.0225**<br>[+0.0150, +0.0300]<br>*f*<sub>+</sub> = 1.0000 | **+0.0370**<br>[+0.0264, +0.0474]<br>*f*<sub>+</sub> = 1.0000 |
| Body mass index | **+0.0086**<br>[+0.0073, +0.0099]<br>*f*<sub>+</sub> = 1.0000 | **+0.0191**<br>[+0.0162, +0.0219]<br>*f*<sub>+</sub> = 1.0000 | **+0.0449**<br>[+0.0405, +0.0494]<br>*f*<sub>+</sub> = 1.0000 |
| Diastolic blood pressure | **+0.0038**<br>[+0.0028, +0.0048]<br>*f*<sub>+</sub> = 1.0000 | **+0.0073**<br>[+0.0053, +0.0092]<br>*f*<sub>+</sub> = 1.0000 | **+0.0149**<br>[+0.0123, +0.0176]<br>*f*<sub>+</sub> = 1.0000 |
| HDL cholesterol | **+0.0065**<br>[+0.0040, +0.0090]<br>*f*<sub>+</sub> = 1.0000 | **+0.0260**<br>[+0.0176, +0.0349]<br>*f*<sub>+</sub> = 1.0000 | **+0.0544**<br>[+0.0430, +0.0657]<br>*f*<sub>+</sub> = 1.0000 |
| Hemoglobin | **+0.0041**<br>[+0.0025, +0.0058]<br>*f*<sub>+</sub> = 1.0000 | **+0.0067**<br>[+0.0028, +0.0111]<br>*f*<sub>+</sub> = 1.0000 | **+0.0199**<br>[+0.0123, +0.0276]<br>*f*<sub>+</sub> = 1.0000 |
| LDL cholesterol | **+0.0022**<br>[+0.0004, +0.0041]<br>*f*<sub>+</sub> = 0.9885 | **+0.0145**<br>[+0.0081, +0.0208]<br>*f*<sub>+</sub> = 1.0000 | **+0.0262**<br>[+0.0151, +0.0371]<br>*f*<sub>+</sub> = 1.0000 |
| Platelet count | **+0.0090**<br>[+0.0065, +0.0113]<br>*f*<sub>+</sub> = 1.0000 | **+0.0454**<br>[+0.0363, +0.0550]<br>*f*<sub>+</sub> = 1.0000 | **+0.0520**<br>[+0.0406, +0.0637]<br>*f*<sub>+</sub> = 1.0000 |
| Systolic blood pressure | **+0.0047**<br>[+0.0037, +0.0058]<br>*f*<sub>+</sub> = 1.0000 | **+0.0078**<br>[+0.0059, +0.0099]<br>*f*<sub>+</sub> = 1.0000 | **+0.0167**<br>[+0.0140, +0.0195]<br>*f*<sub>+</sub> = 1.0000 |
| Triglycerides | **+0.0025**<br>[+0.0004, +0.0048]<br>*f*<sub>+</sub> = 0.9895 | **+0.0300**<br>[+0.0201, +0.0399]<br>*f*<sub>+</sub> = 1.0000 | **+0.0436**<br>[+0.0323, +0.0547]<br>*f*<sub>+</sub> = 1.0000 |
| White blood cell count | +0.0034<br>[-0.0004, +0.0070]<br>*f*<sub>+</sub> = 0.9645 | **+0.0043**<br>[+0.0011, +0.0077]<br>*f*<sub>+</sub> = 0.9950 | **+0.0322**<br>[+0.0236, +0.0411]<br>*f*<sub>+</sub> = 1.0000 |
| **Disease endpoints (observed scale)** |  |  |  |
| Atrial fibrillation | **+0.0008**<br>[+0.0001, +0.0016]<br>*f*<sub>+</sub> = 0.9855 | **+0.0011**<br>[+0.0001, +0.0025]<br>*f*<sub>+</sub> = 0.9925 | +0.0015<br>[−5.8×10<sup>−8</sup>, +0.0032]<br>*f*<sub>+</sub> = 0.9750 |
| Breast cancer | +0.0005<br>[-0.0001, +0.0011]<br>*f*<sub>+</sub> = 0.9455 | +0.0002<br>[-0.0005, +0.0013]<br>*f*<sub>+</sub> = 0.7070 | +0.0002<br>[-0.0004, +0.0010]<br>*f*<sub>+</sub> = 0.6770 |
| Coronary artery disease | **+0.0008**<br>[+0.0002, +0.0013]<br>*f*<sub>+</sub> = 0.9985 | +0.0006<br>[-0.0007, +0.0020]<br>*f*<sub>+</sub> = 0.8250 | **+0.0022**<br>[+0.0009, +0.0038]<br>*f*<sub>+</sub> = 1.0000 |
| Gout | **+0.0006**<br>[+0.0001, +0.0010]<br>*f*<sub>+</sub> = 0.9925 | **+0.0016**<br>[+0.0004, +0.0031]<br>*f*<sub>+</sub> = 0.9985 | **+0.0018**<br>[+0.0005, +0.0034]<br>*f*<sub>+</sub> = 0.9985 |
| Hypertension | **+0.0030**<br>[+0.0021, +0.0040]<br>*f*<sub>+</sub> = 1.0000 | **+0.0039**<br>[+0.0023, +0.0058]<br>*f*<sub>+</sub> = 1.0000 | **+0.0135**<br>[+0.0105, +0.0168]<br>*f*<sub>+</sub> = 1.0000 |
| Inflammatory bowel disease | **+0.0008**<br>[+0.0004, +0.0013]<br>*f*<sub>+</sub> = 1.0000 | +0.0003<br>[-0.0002, +0.0012]<br>*f*<sub>+</sub> = 0.8600 | +0.0009<br>[-0.0001, +0.0024]<br>*f*<sub>+</sub> = 0.9505 |
| Glaucoma (POAG) | **+0.0055**<br>[+0.0019, +0.0091]<br>*f*<sub>+</sub> = 0.9980 | **+0.0108**<br>[+0.0011, +0.0238]<br>*f*<sub>+</sub> = 0.9870 | +0.0092<br>[-0.0062, +0.0268]<br>*f*<sub>+</sub> = 0.8760 |
| Prostate cancer | +0.0009<br>[-0.0004, +0.0022]<br>*f*<sub>+</sub> = 0.9000 | **+0.0024**<br>[+0.0003, +0.0053]<br>*f*<sub>+</sub> = 0.9935 | +0.0039<br>[-0.0001, +0.0088]<br>*f*<sub>+</sub> = 0.9695 |
| Venous thromboembolism | +0.0001<br>[-0.0005, +0.0007]<br>*f*<sub>+</sub> = 0.6975 | **+0.0020**<br>[+0.0001, +0.0043]<br>*f*<sub>+</sub> = 0.9810 | +0.0011<br>[−3.3×10<sup>−5</sup>, +0.0028]<br>*f*<sub>+</sub> = 0.9695 |

**Table S24:** Discovery characteristics and absolute gains from ancestry-matched joint estimation. Gains are bootstrap-mean mv-SBayesRC-minus-independent differences. Disease outcomes use observed-scale incremental *R*^2^; liability-scale differences are a separate sensitivity outcome. **A,** Pooled Spearman correlations and nominal 95% intervals from 2,000 trait-cluster resamples within endpoint class (10 quantitative or nine disease traits). The exploratory LDSC estimates are EUR-only (Table S26). **B,** Descriptive correlations within each ancestry (ten quantitative or nine disease traits per column). **C,** Descriptive quantitative sensitivity to omitting WBC/AFR, BMI/EUR, both cells, or BMI in all three ancestries. *N* /clump correlations use all available ancestry cells; *h*^2^ counts use EUR cells. These sensitivities retain the full-panel results as the primary description.

| **A. Pooled associations** |  |  |  |  |
| Outcome | Discovery measure | Cells | Traits | *ρ* [95% interval] |
|---|---|---|---|---|
| Quantitative Δ*R*<sup>2</sup> | Discovery *N* / *N*<sub>eff</sub> | 30 | 10 | -0.68 [-0.88, -0.49] |
| Quantitative Δ*R*<sup>2</sup> | LD-clumped lead variants | 30 | 10 | -0.41 [-0.60, -0.27] |
| Quantitative Δ*R*<sup>2</sup> | EUR observed-scale *h*<sup>2</sup> | 10 | 10 | +0.41 [-0.33, +0.88] |
| Disease Δ*R*<sup>2</sup> | Discovery *N* / *N*<sub>eff</sub> | 27 | 9 | -0.02 [-0.60, +0.49] |
| Disease liability *R*<sup>2</sup> | Discovery *N* / *N*<sub>eff</sub> | 27 | 9 | -0.47 [-0.87, +0.03] |
| Disease Δ*R*<sup>2</sup> | LD-clumped lead variants | 27 | 9 | -0.20 [-0.56, +0.22] |
| Disease liability *R*<sup>2</sup> | LD-clumped lead variants | 27 | 9 | -0.29 [-0.65, +0.12] |
| Disease Δ*R*<sup>2</sup> | EUR observed-scale *h*<sup>2</sup> | 9 | 9 | +0.77 [+0.19, +1.00] |
| Disease liability *R*<sup>2</sup> | EUR observed-scale *h*<sup>2</sup> | 9 | 9 | +0.02 [-0.80, +0.81] |
| **B. Within-ancestry descriptive associations** |  |  |  |  |
| Outcome | Discovery measure | EUR *ρ* | AFR *ρ* | AMR *ρ* |
| Quantitative Δ*R*<sup>2</sup> | Discovery *N* / *N*<sub>eff</sub> | +0.42 | -0.30 | -0.54 |
| Quantitative Δ*R*<sup>2</sup> | LD-clumped lead variants | +0.64 | +0.11 | +0.61 |
| Disease Δ*R*<sup>2</sup> | Discovery *N* / *N*<sub>eff</sub> | +0.13 | +0.25 | +0.58 |
| Disease Δ*R*<sup>2</sup> | LD-clumped lead variants | +0.19 | +0.25 | -0.32 |
| Disease liability *R*<sup>2</sup> | Discovery *N* / *N*<sub>eff</sub> | -0.35 | -0.50 | +0.05 |
| Disease liability *R*<sup>2</sup> | LD-clumped lead variants | -0.13 | +0.39 | +0.30 |
| **C. Quantitative omission sensitivity** |  |  |  |  |
| Included cells | Cells (all/EUR) | *N*: *ρ* | Clumps: *ρ* | EUR *h*<sup>2</sup>: *ρ* |
| All cells | 30/10 | -0.68 | -0.41 | +0.41 |
| Omit WBC/AFR | 29/10 | -0.71 | -0.36 | +0.41 |
| Omit BMI/EUR | 29/9 | -0.70 | -0.41 | +0.23 |
| Omit both cells | 28/9 | -0.73 | -0.36 | +0.23 |
| Omit BMI (all ancestries) | 27/9 | -0.74 | -0.42 | +0.23 |

For quantitative traits, discovery *N* is the sample count; for disease traits, *N*<sub>eff</sub> = 4*N*<sub>case</sub>*N*<sub>control</sub>/(*N*<sub>case</sub> + *N*<sub>control</sub>). Clump lead variants use *P* < 5 × 10<sup>−8</sup>, LD *r*<sup>2</sup> = 0.1, and a 250-kb radius within the reference panel. Resampling treats traits as independent clusters, preserves repeated ancestry cells, and conditions on the estimated gains and *h*<sup>2</sup>. Pooled associations combine within- and between-ancestry variation. WBC/AFR has 1,778 clump lead variants, of which 1,774 are on chromosome 1; lead variants can cluster within a physical locus.

**Table S25:**
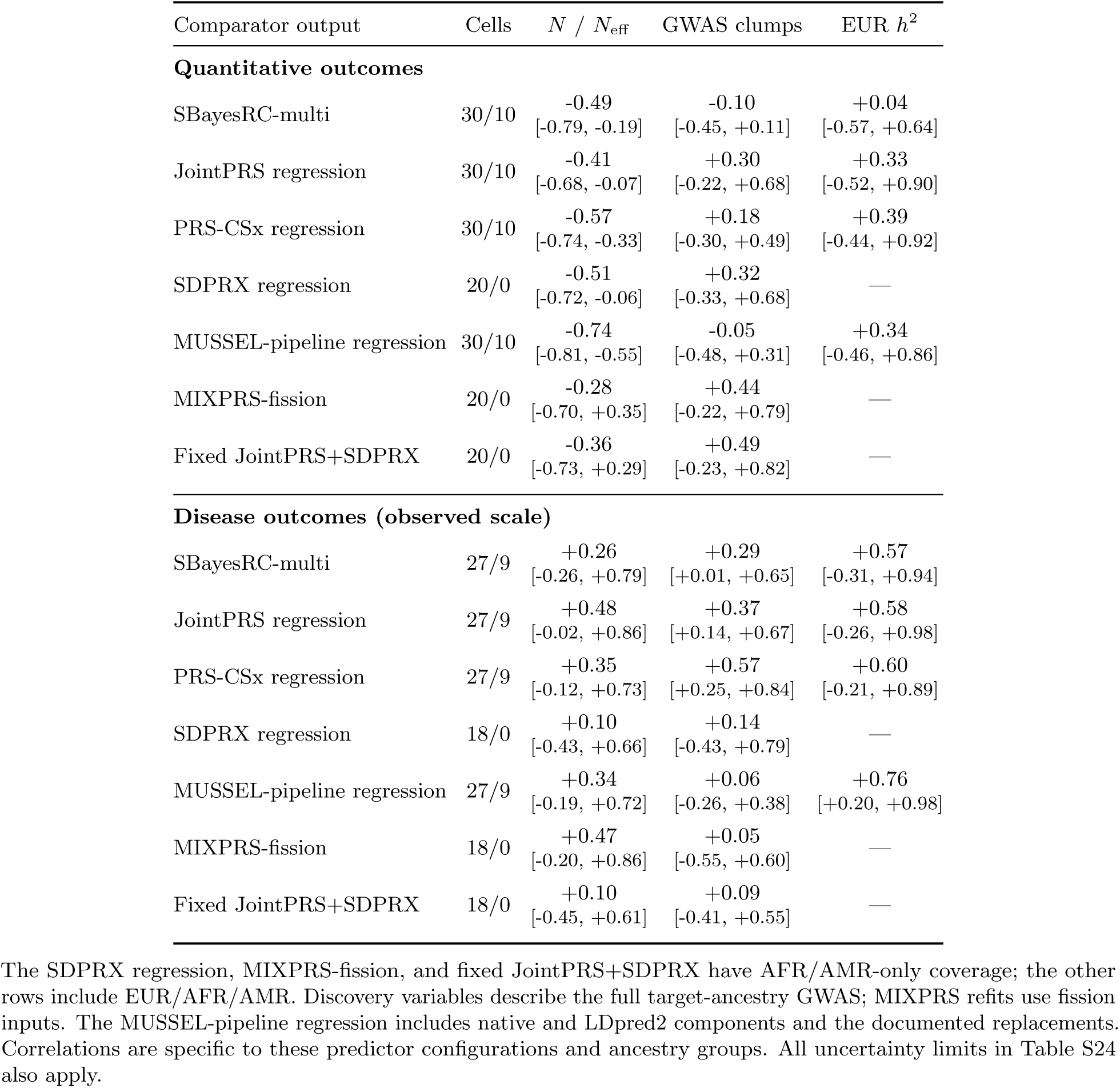
Discovery characteristics and gains over comparator output configurations. Each entry is Spearman *ρ* [nominal 95% trait-cluster bootstrap interval] for the absolute mv-SBayesRC ensemble-minus-comparator difference. For ancestry-matched contrasts, see Table S24. Differences are four-decimal bootstrap means. Regression combinations are evaluated separately from native/fixed predictors. The Cells column gives the count for *N* /clumps followed by EUR-only *h*^2^. Each endpoint class has ten quantitative or nine disease trait clusters; intervals use 2,000 resamples. Dashes indicate unavailable EUR outputs.

| Comparator output | Cells | *N* / *N*<sub>eff</sub> | GWAS clumps | EUR *h*<sup>2</sup> |
|---|---|---|---|---|
| **Quantitative outcomes** |  |  |  |  |
| SBayesRC-multi | 30/10 | -0.49<br>[-0.79, -0.19] | -0.10<br>[-0.45, +0.11] | +0.04<br>[-0.57, +0.64] |
| JointPRS regression | 30/10 | -0.41<br>[-0.68, -0.07] | +0.30<br>[-0.22, +0.68] | +0.33<br>[-0.52, +0.90] |
| PRS-CSx regression | 30/10 | -0.57<br>[-0.74, -0.33] | +0.18<br>[-0.30, +0.49] | +0.39<br>[-0.44, +0.92] |
| SDPRX regression | 20/0 | -0.51<br>[-0.72, -0.06] | +0.32<br>[-0.33, +0.68] | — |
| MUSSEL-pipeline regression | 30/10 | -0.74<br>[-0.81, -0.55] | -0.05<br>[-0.48, +0.31] | +0.34<br>[-0.46, +0.86] |
| MIXPRS-fission | 20/0 | -0.28<br>[-0.70, +0.35] | +0.44<br>[-0.22, +0.79] | — |
| Fixed JointPRS+SDPRX | 20/0 | -0.36<br>[-0.73, +0.29] | +0.49<br>[-0.23, +0.82] | — |
| **Disease outcomes (observed scale)** |  |  |  |  |
| SBayesRC-multi | 27/9 | +0.26<br>[-0.26, +0.79] | +0.29<br>[+0.01, +0.65] | +0.57<br>[-0.31, +0.94] |
| JointPRS regression | 27/9 | +0.48<br>[-0.02, +0.86] | +0.37<br>[+0.14, +0.67] | +0.58<br>[-0.26, +0.98] |
| PRS-CSx regression | 27/9 | +0.35<br>[-0.12, +0.73] | +0.57<br>[+0.25, +0.84] | +0.60<br>[-0.21, +0.89] |
| SDPRX regression | 18/0 | +0.10<br>[-0.43, +0.66] | +0.14<br>[-0.43, +0.79] | — |
| MUSSEL-pipeline regression | 27/9 | +0.34<br>[-0.19, +0.72] | +0.06<br>[-0.26, +0.38] | +0.76<br>[+0.20, +0.98] |
| MIXPRS-fission | 18/0 | +0.47<br>[-0.20, +0.86] | +0.05<br>[-0.55, +0.60] | — |
| Fixed JointPRS+SDPRX | 18/0 | +0.10<br>[-0.45, +0.61] | +0.09<br>[-0.41, +0.55] | — |

The SDPRX regression, MIXPRS-fission, and fixed JointPRS+SDPRX have AFR/AMR-only coverage; the other rows include EUR/AFR/AMR. Discovery variables describe the full target-ancestry GWAS; MIXPRS refits use fission inputs. The MUSSEL-pipeline regression includes native and LDpred2 components and the documented replacements. Correlations are specific to these predictor configurations and ancestry groups. All uncertainty limits in Table S24 also apply.

**Table S26:** EUR LD Score regression estimates used in the discovery-characteristic analysis. Entries report observed-scale *h*^2^ and intercept estimates with their standard errors (SE), the nominal discovery sample size supplied to LDSC, and the number of regression SNPs. Disease *N* is the total case-plus-control count. The correlation intervals in Tables S24 and S25 condition on these estimates.

| Trait | Nominal *N* | *h*<sup>2</sup> (SE) | Intercept (SE) | Regression SNPs |
|---|---|---|---|---|
| **Quantitative traits** |  |  |  |  |
| Alkaline phosphatase | 115,911 | 0.1535 (0.0179) | 1.0626 (0.0132) | 1,143,328 |
| Body mass index | 183,631 | 0.2615 (0.0104) | 1.1064 (0.0126) | 1,143,369 |
| Diastolic blood pressure | 173,498 | 0.0874 (0.0056) | 1.0323 (0.0096) | 1,143,361 |
| HDL cholesterol | 65,232 | 0.2549 (0.0257) | 1.0681 (0.0102) | 1,143,230 |
| Hemoglobin | 80,561 | 0.1037 (0.0145) | 1.0399 (0.0089) | 1,143,267 |
| LDL cholesterol | 49,754 | 0.1054 (0.0151) | 0.9981 (0.0069) | 1,143,188 |
| Platelet count | 68,960 | 0.2232 (0.0176) | 1.0672 (0.0097) | 1,143,287 |
| Systolic blood pressure | 173,472 | 0.0936 (0.0073) | 1.0344 (0.0099) | 1,143,361 |
| Triglycerides | 65,933 | 0.2247 (0.0262) | 1.0530 (0.0093) | 1,143,236 |
| White blood cell count | 65,625 | 0.1737 (0.0161) | 1.0464 (0.0091) | 1,143,269 |
| **Disease endpoints (observed scale)** |  |  |  |  |
| Atrial fibrillation | 112,852 | 0.0404 (0.0071) | 1.0020 (0.0076) | 1,143,349 |
| Breast cancer | 36,752 | 0.0221 (0.0128) | 0.8827 (0.0057) | 1,143,215 |
| Coronary artery disease | 129,075 | 0.0502 (0.0044) | 0.9988 (0.0066) | 1,143,354 |
| Gout | 154,534 | 0.0336 (0.0066) | 0.9812 (0.0074) | 1,143,341 |
| Hypertension | 131,805 | 0.1194 (0.0075) | 0.9759 (0.0093) | 1,143,345 |
| Inflammatory bowel disease | 151,238 | 0.0116 (0.0037) | 1.0024 (0.0062) | 1,143,345 |
| Glaucoma (POAG) | 15,685 | 0.1163 (0.0301) | 0.9866 (0.0070) | 1,143,192 |
| Prostate cancer | 59,989 | 0.0530 (0.0084) | 0.9937 (0.0070) | 1,143,337 |
| Venous thromboembolism | 134,461 | 0.0260 (0.0045) | 0.9853 (0.0071) | 1,143,341 |

LDSC used All of Us EUR LD scores and the same resource for regression weights. The reference contained 1,143,680 variants; default normalization used 1,046,645 variants with MAF > 5%. The discovery GWAS supplied a constant nominal *N* per trait. Standard errors describe within-fit statistical uncertainty conditional on this sample-size specification. Supplementary Methods, Section A.11, describes these configuration limits.

## Notes

### Author Declarations

The All of Us Research Program from the National Institutes of Health determined that secondary research using All of Us Controlled Tier Data does not constitute human subject research and does not require IRB review. This study used Controlled Tier data through authorized access to the All of Us Researcher Workbench. The original All of Us Research Program data collection was conducted under institutional review board oversight, with informed consent obtained from participants.

